# Maximizing viral abundance for enhanced sequencing performance: A hybridization capture-based sequencing workflow in wastewater

**DOI:** 10.64898/2026.12.22.26371172

**Authors:** Peiyang Sang, Chenyang Xu, Chengxu Jiang, Dan Song, Lang Cheng, Xiaoxin Cao, Yanchen Liu, Xianghua Wen, Xia Huang

## Abstract

Wastewater surveillance has become an essential approach for monitoring viruses to support urban public health management. Hybridization capture (HC)-based sequencing has emerged as a promising approach for wastewater viral surveillance, yet its performance is constrained by low viral loads in wastewater. In this study, we demonstrated that HC-based sequencing exhibits an enrichment limit (theoretical: ~10^5^; practical: 10^3^-10^4^). Accordingly, by comparing different pretreatment strategies, we found that filtration concentration (FC) could pre-enrich viral abundance by ~10^3^, thereby considerably improving sequencing coverage and depth. Furthermore, to address the trace nucleic acid challenges imposed by FC pretreatment, we innovatively incorporated yeast tRNA during extraction and a deoxyuridine (dU)-replaced template during library construction, which collectively enabled substantially improved sequencing performance. The complete workflow was further applied to wastewater samples from 7 wastewater treatment plants in Beijing, successfully obtaining near-whole-genome sequencing results for a range of viruses, including norovirus GII/GIV, aichivirus A, salivirus, astrovirus, rotavirus and SARS-CoV-2. This study offers an efficient and robust technical solution for whole-genome sequencing of viruses in wastewater.

**Synopsis:** Our results highlight the critical role of viral abundance in hybridization capture-based sequencing and provide a robust extraction and library preparation strategy for trace nucleic acid samples.

**TOC:** 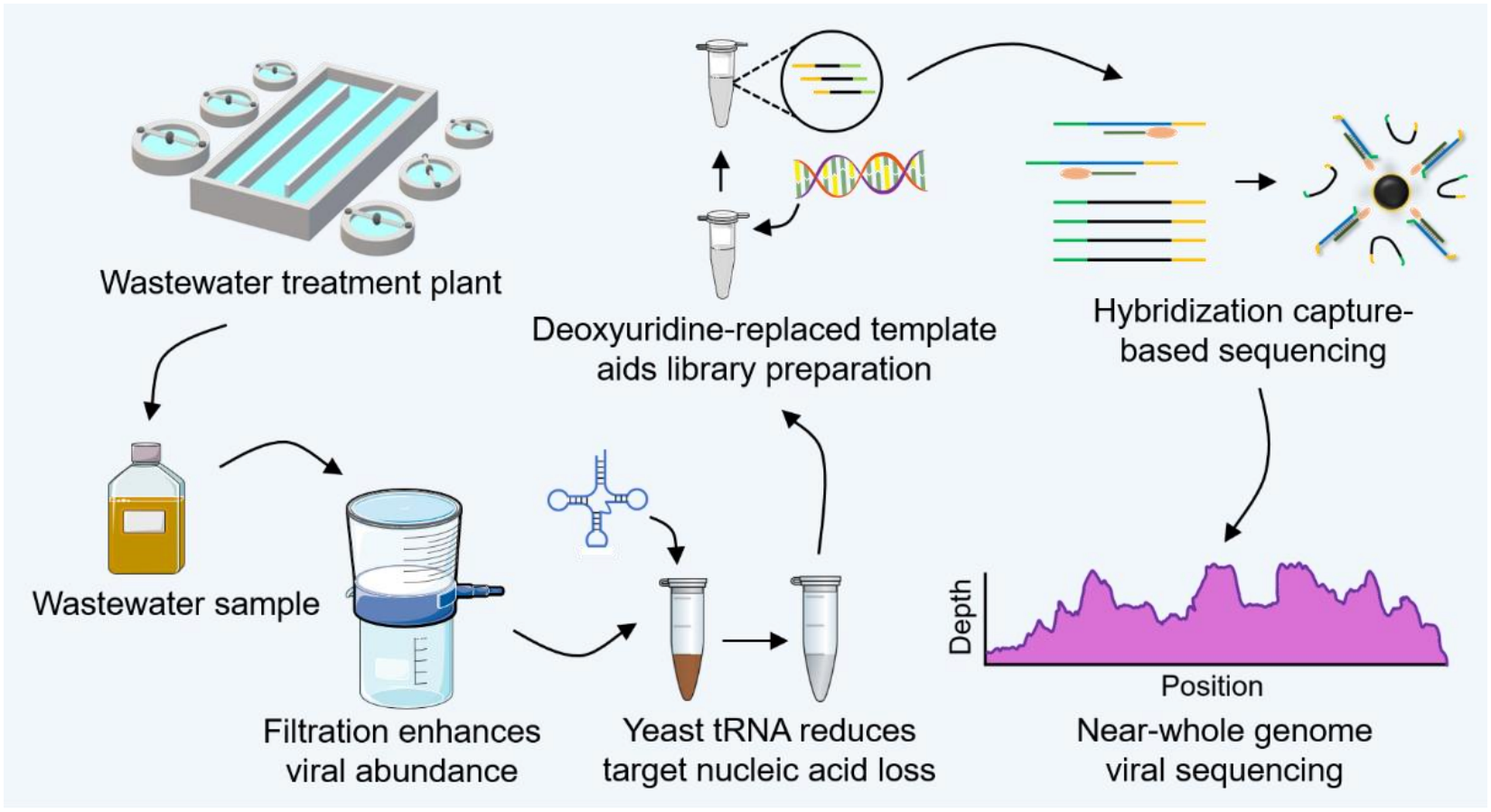

## Introduction

In the wake of the COVID-19 pandemic, wastewater surveillance has been widely adopted as a supplementary tool for urban public health management^1–6^. Compared with quantitative detection methods such as quantitative PCR (qPCR) and digital PCR (dPCR), wastewater viral sequencing, particularly whole-genome sequencing (WGS), can additionally generate genomic-scale information on viruses of interest^7^. Analysis of these data enables the identification of viral subtypes^8^, inference of transmission sources^9^, and detection of novel mutant strains^10^. However, the realization of the above aims depends on high-quality viral sequencing results^11^, characterized by nearly full genome coverage and high sequencing depth. To date, multiplex amplicon-based sequencing remains the most widely used approach for wastewater viral sequencing, with successful applications to several viruses such as SARS-CoV-2^8^ (SC2), influenza virus^12^ (INF), and adenovirus^13^ (AdeV). Unfortunately, this method relies on painstakingly designed and regularly updated primer pools^11^, while being less suitable for viruses with high mutation rates or hypervariable genomic regions (e.g., norovirus^14^ (NoV)). Moreover, this requirement is further complicated by the preference for short amplicon lengths, which is largely driven by the intrinsic characteristics of wastewater samples^15,16^. Therefore, these limitations hinder multiplex amplicon-based sequencing from achieving robust WGS across the diverse range of target viruses in wastewater.

Hybridization capture (HC)-based sequencing has recently emerged as an alternative approach for viral detection. In contrast to multiplex amplicon-based methods, it offers notable advantages, such as simpler probe design^17^, greater resilience to mutations^18^, and the ability to co-capture multiple viral targets in a single reaction^19^. Nevertheless, due to the generally low concentration and abundance of viruses in wastewater^20^, HC-based sequencing still struggles to achieve sufficient coverage and sequencing depth of target viruses (e.g., coverage ≥70% and mean depth ≥10× ^8,21^) for reliable downstream analyses^22^. Consequently, to date, the HC-based viral sequencing data from wastewater has been mainly restricted to determining the presence of target viruses^19,22–26^, without providing the genomic insights that next-generation sequencing (NGS) is meant to deliver. Therefore, optimization of HC-based sequencing protocols for wastewater samples is required to improve their performance and robustness in real-world applications.

In this study, to improve the performance of HC-based sequencing in wastewater samples, we compared two pretreatment strategies (concentration-oriented versus abundance-oriented approaches) and optimized the workflow based on the superior pretreatment method. Our results demonstrated that HC exhibits an enrichment limit, and it is necessary for pre-enrichment of viral abundance by filtration concentration (FC) to achieve satisfactory sequencing outcomes. Furthermore, we optimized the associated extraction and library preparation procedures to address the trace nucleic acid input issue arising from FC pretreatment. The complete workflow established in this study achieved robust sequencing performance across multiple wastewater samples and diverse viral targets, providing an efficient and stable technical solution for wastewater viral sequencing.

## Material and methods

Wastewater influent samples were collected from 7 wastewater treatment plants (WWTPs) in Beijing. All experimental details are provided in **Supporting Information S1**. Library preparation and HC were performed using the Illumina Viral Surveillance Panel v1 kit and qPCR procedures conformed to the MIQE checklist (**Supporting Information S2**). Raw sequencing data have been deposited in the NCBI Sequence Read Archive under BioProject PRJNA1501690. The complete workflow developed in this study is presented in **Supporting Information S3**.

## Results and discussion

### 3.1 Viral abundance as a key driver of HC-based sequencing

The effects of viral concentration and abundance on HC-based sequencing performance were examined using different pretreatment strategies (**Text S1**). As shown in **Figure 1a**, direct concentration (DC) yielded higher viral concentrations (as measured by NoV GII), whereas FC resulted in higher viral abundance despite lower yields. Meanwhile, HC-based sequencing results showed that FC significantly outperformed DC in both coverage and normalized sequencing depth, achieving near-WGS performance for NoV GII (**Figure 1b**). Similar trends were also observed for other viruses, including astrovirus (AstV), Aichi virus A (Aichi), and SC2 (**Figure S1**). These results indicated that relative abundance plays a critical role in determining HC-based sequencing performance. Furthermore, the use of additional DNase I treatment further enhanced the sequencing performance of RNA viruses (**Figure 1b** and **Figure S1**), corroborating the significant impact of viral sequence abundance relative to total nucleic acids on HC-based sequencing.

**Figure 1.**
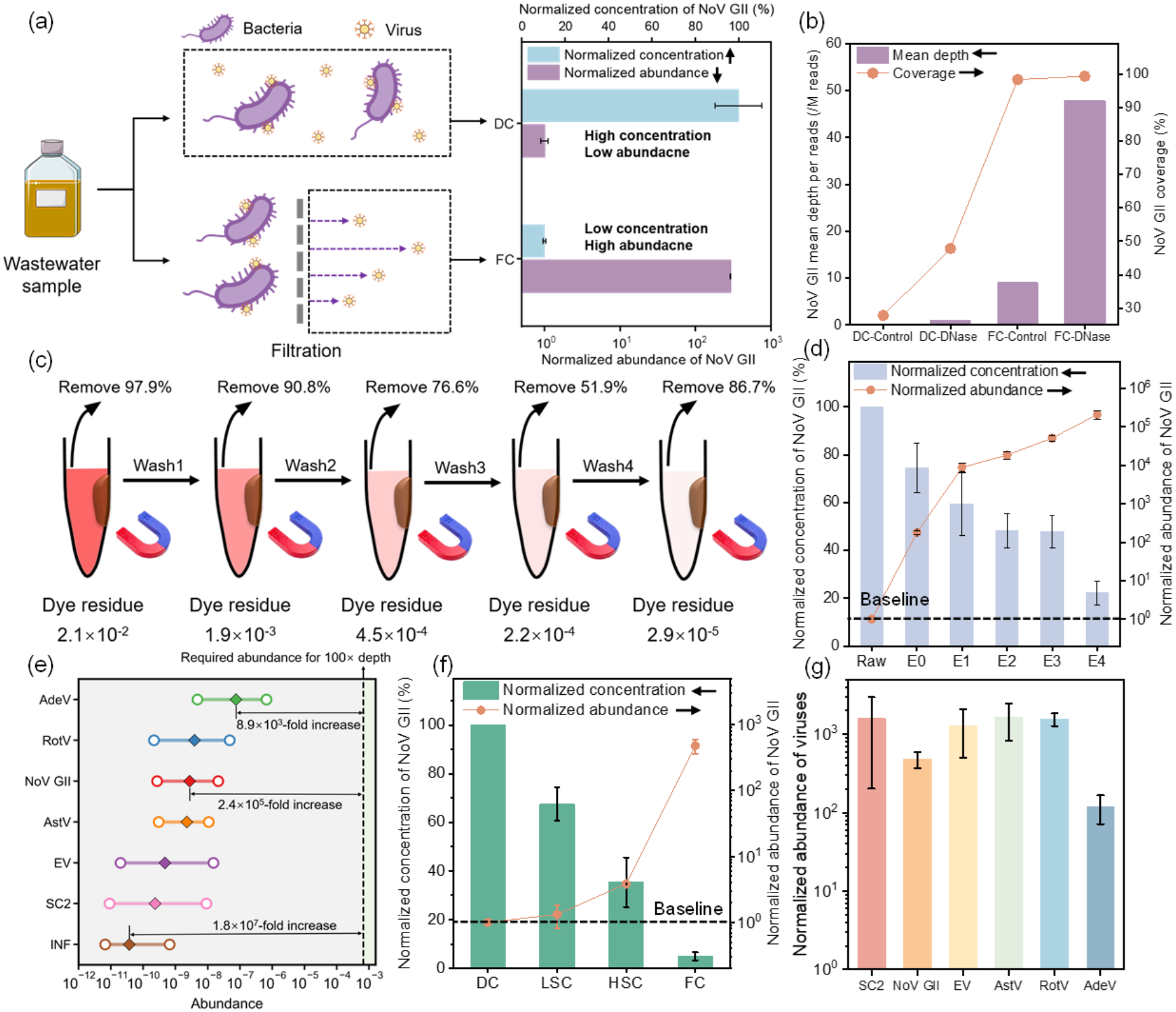
**(a)** Schematic of DC and FC workflows, with corresponding normalized NoV GII concentration and abundance. Data were normalized to the DC group. **(b)** Coverage and mean depth of NoV GII of DC and FC (Control: without DNase I; DNase: with DNase I). **(c)** Dye-tracing experiment simulating the washing process during HC. **(d)** Normalized concentration and abundance of NoV GII in eluates after different wash steps under simulated ideal HC conditions. Raw: initial mixture; E0: eluate without washing; E1–E4: eluates after 1–4 washes. Data were normalized to the Raw group. Baseline indicates a normalized abundance of 1. **(e)** Abundance distribution of 7 representative viruses in wastewater. The dashed line indicates the abundance threshold required to achieve 100× mean depth; green and gray areas represent viruses above and below this threshold, respectively. **(f)** Normalized concentration and abundance of NoV GII obtained by four pretreatment methods. Data were normalized to the DC group; baseline indicates a normalized abundance of 1. **(g)** Normalized abundance of 6 viruses in the FC group. Data were normalized to the DC group.

Given the low viral concentration in wastewater, concentration maximization is standard for most quantitative detection and amplicon-based sequencing. Our results, however, show that HC is more sensitive to abundance. To elucidate this difference, we evaluated the enrichment capacity of HC. Theoretically, neglecting nonspecific hybridization, HC can remove nearly all non-target nucleic acids. In practice, residual liquid inevitably remains between magnetic beads during the washing process, as visually confirmed by the dye-tracing experiment (**Figure 1c, Figure S4** and **Text S4**). Using rhodamine B as a tracer, each wash removed 50%–98% of the dye, resulting in a residual fraction of approximately 10^-5^ after four washes. To determine whether nucleic acids exhibit a similar residual pattern, we designed an idealized HC experiment in which the target fragments were directly labeled with biotin to circumvent nonspecific hybridization and off-target probe binding (**Text S4**). After four washes, the targeted fragment concentration fell to ~20% of its initial level, while the abundance increased by approximately 10^5^-fold (**Figure 1d**). Residual untargeted sequences were consistent with dye-tracing observations, and fold enrichment remained stable across varying initial abundance levels (**Figure S5**). Given that the HC typically kept no more than 4 washes, we demonstrate that the maximum enrichment fold of HC is on the order of approximately 10^5^. Notably, these results reflect the theoretical optimum under idealized conditions, whereas empirical measurements for NoV GII showed enrichment folds ranging from approximately 100 to 2500 (**Figure S7**)—largely in line with previously reported values for HC-based viral enrichment^22,27^. Collectively, these findings suggest that HC has a theoretical enrichment limit, which in practice falls within the range of approximately 10^3^ to 10^4^. A rough calculation converts this enrichment fold to approximately 10-14 PCR cycles, far below the 25-35 cycles routinely used for amplicon sequencing. This stark difference indicates that HC has a substantially weaker enrichment capacity, making it more sensitive to the starting viral abundance.

Based on the above analysis, we summarized the abundance profiles of different viruses in wastewater (**Figure 1e, Table S17** and **Text S2**). The median abundance was approximately 10^-11^ for low-copy viruses and 10^-7^ for high-copy viruses. Theoretical calculations further indicate that a target abundance of approximately 6.67×10^-4^ would be required to achieve >100× sequencing depth for viral genomes (**Text S2**). Considering the practical enrichment limit of HC described above, HC alone is incapable of raising the abundance of most viruses in wastewater to this required level. Meanwhile, our pretreatment comparison (**Text S3**) showed that only FC could pre-enrich NoV GII abundance by approximately 10^3^-fold over DC (**Figure 1f**), thereby enabling superior sequencing performance (**Figure 1b**) by effectively offsetting the insufficiency of HC in reaching the required sequencing threshold. In contrast, low-speed centrifugation (LSC) and high-speed centrifugation (HSC) achieved only 1.3-fold and 3.8-fold increases in abundance, respectively—far from sufficient to bridge the same gap. Similar trends were observed across multiple viruses: FC consistently delivered abundance enhancements approximately 10^3^-fold (**Figure 1g**), whereas the improvements achieved by LSC and HSC were substantially more limited (**Table S7**). In summary, the enrichment limit of HC prevents it from achieving satisfactory viral sequencing performance in wastewater samples when used alone. Nevertheless, this limitation is precisely compensated by the pre-enrichment effect of FC, which elevates the overall enrichment capacity to approximately 10^6^–10^7^, equivalent to roughly 20–24 PCR cycles.

Importantly, FC is not a novel pretreatment method introduced here, but rather a long-standing approach in virus detection and virome studies^28^. Its major drawback—approximately 90% loss of viral concentration due to the exclusion of particle-associated viruses (**Figure 1f**)— has led to its declining use in wastewater surveillance. Nevertheless, our findings highlight its unique strength in enhancing viral abundance, suggesting that pretreatment strategies should be selected based on the demands of the downstream analytical technique.

### 3.2 Optimized extraction and library preparation for trace nucleic acid samples following FC pretreatment

While our results indicate that FC pre-treatment enhances HC-based sequencing performance by increasing viral abundance, the filtration step inherently reduces total nucleic acid yield to extremely low levels, presenting substantial challenges for subsequent downstream procedures. First, this low DNA/RNA yield compromises recovery efficiency during both extraction and DNase I digestion, and this issue cannot be mitigated by adding carrier RNA, as it is incompatible with downstream sequencing. Furthermore, the limited dscDNA input causes severe skewing of tagmentation kinetics during library preparation. As shown in **Figure S6**, the median library insert size of FC samples was only 90 bp, falling short of the hybridization probe length, which led to a markedly reduced enrichment fold of only 65-fold during hybridization. In summary, FC pretreatment offers clear benefits but poses the concomitant challenge of reduced nucleic acid yield.

To improve the efficiency of viral nucleic acid recovery during extraction and enzymatic digestion, we introduced yeast tRNA into the extraction procedure. Similar to carrier RNA, yeast tRNA could enhance the recovery of trace nucleic acids by reducing nonspecific losses during extraction. Moreover, yeast tRNA consists of much shorter fragments (20–50 nt), whereas carrier RNA is several hundred nucleotides in length. This size difference prevents tRNA binding to the magnetic beads during the cleanup steps following enzymatic digestion and dscDNA synthesis, thereby avoiding interference with downstream sequencing (**Figure 2a**). A series of spiking experiments were performed to determine the effect and optimal dosage of yeast tRNA (**Text S6**), and the results showed that 5–25 μg of tRNA increased NoV GII concentration by 3- to 4-fold (**Figure 2b**). Meanwhile, sequencing data analysis showed no significant difference in alignment rate between the yeast tRNA-spiked group and the control group (**Table S8**), confirming that the spiked tRNA was effectively eliminated. Hence, the introduction of yeast tRNA effectively overcomes the recovery challenges of low-input nucleic acids, ensuring that more viral fragments can be input for library preparation. This strategy may serve as a useful reference for other applications involving trace RNA extraction and downstream sequencing.

**Figure 2.**
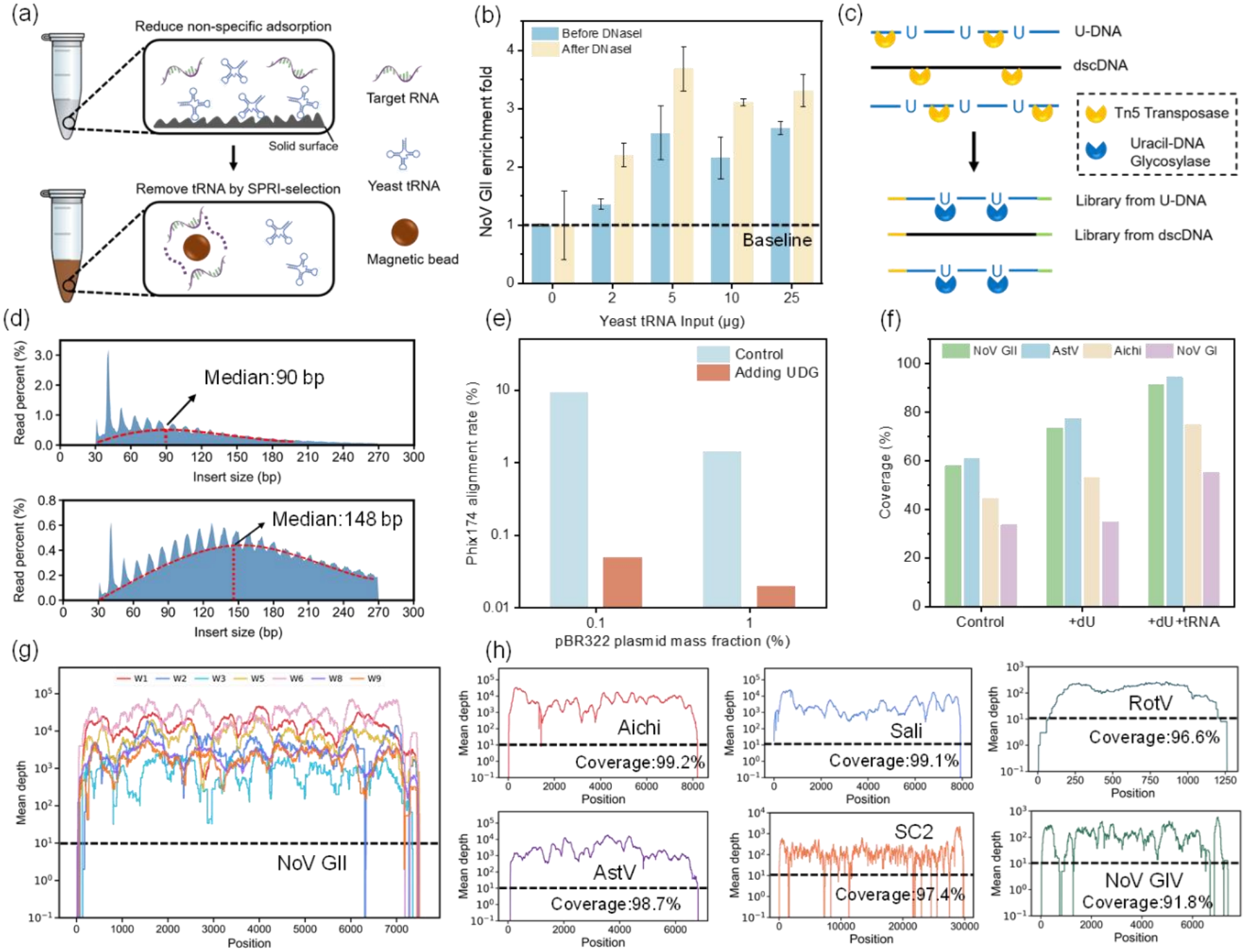
**(a)** Schematic illustration of yeast tRNA function. **(b)** Enrichment fold of NoV GII concentration with varying yeast tRNA spike-in amounts. Baseline indicates an enrichment fold of 1. **(c)** Schematic illustration of the dU-template (denoted as U-DNA) function. **(d)** Comparison of library profiles before and after addition of the dU-template; Median indicates the median insert size of the library. **(e**) PhiX174 alignment rates after UDG treatment. **(f)** Coverage improvement for 4 viruses after supplementation with yeast tRNA and the dU-template. Control: no addition; +dU: with dU-template; +dU+tRNA: with both dU-template and yeast tRNA. **(g)** Genome-wide depth distribution of NoV GII in wastewater samples. **(h)** Genome-wide depth distribution of 6 viruses (Aichi, Sali, RotV, AstV, SC2, and NoV GIV).

In response to the low-input library construction challenges described above, we developed a library preparation strategy using a deoxyuridine (dU)-replaced template (dU-template, synthesis details in **Text S7**). Tn5 transposase is known to recognize DNA sequences containing dU^29^, whereas the B family high-fidelity DNA polymerase used for library amplification exhibits strong discrimination against dU^30^. Based on this differential recognition, we introduced the dU-template at the start of library construction to prevent over-fragmentation (**Figure 2c**), while the polymerase’s bias against dU suppressed amplification of the exogenous template during PCR. Furthermore, an Uracil-DNA Glycocasylase (UDG) treatment was incorporated between tagmentation and PCR amplification to effectively eliminate the dU-template, thereby avoiding any interference with downstream sequencing. As shown in **Figure 2d**, introduction of the dU-template increased the median library fragment size in real wastewater samples from 90 bp to 148 bp, substantially improving the library profile. We further evaluated dU-template clearance using pBR322 plasmid DNA as a spike-in control. Even at input mass ratios of 100:1 and 1000:1 (dU-template: plasmid DNA), UDG treatment reduced the proportion of dU-template-derived sequences to below 0.1% in both cases (**Figure 2e**), reflecting a depletion of approximately 10^5^ to 10^6^. Notably, this residual level is close to the index hopping rate typically observed in Illumina sequencing, indicating that the remaining dU-template can be considered negligible in practice. Compared with other library enhancement strategies for trace samples, such as adjusting buffer composition or enzyme concentrations, the dU-template method works with a fixed amount of template and does not rely on pre-determined nucleic acid quantification. This inherent flexibility and broad applicability make it a robust alternative for sequencing trace nucleic acid samples.

With the optimized extraction and library preparation methods combined, we selected a wastewater sample with a relatively low viral load for testing (**Text S7**). As shown in **Figure 2f**, HC-based sequencing recovered only 60% of the NoV GII genome without optimization, falling below the desired coverage threshold. Following optimization, coverage increased to 92.5%, reaching a satisfactory level. Similar trends were observed for other pathogens, confirming that the optimized workflows effectively improve HC-based sequencing performance for trace viral nucleic acids in wastewater. Meanwhile, given the high proportion of rRNA sequences in the final libraries (**Table S9**), we also attempted to reduce rRNA abundance using rRNA-blocking probes. A clear trend of decreasing rRNA sequence proportion was observed with increasing probe concentrations, with 16S rRNA reads in the 500× probe group reduced to 7.86% of the control group (**Table S9**). However, as probe concentrations increased, NoV GII coverage decreased markedly from 92% to 62.5% (**Figure S9b**), suggesting that the blocking probes may have partially depleted target viral fragments through nonspecific binding. Analysis of the mean depth distribution along the viral genome further corroborated this interpretation, revealing that the rRNA-blocking probes caused complete depletion at multiple sites across the NoV GII genome (**Figures S10**). Consequently, rRNA-blocking probes were not incorporated into the final workflow. These findings also indicate that rRNA depletion is not necessarily a prerequisite for targeted viral resequencing, unlike its routine application in meta-transcriptomics.

### 3.3 Performance of the complete workflow in wastewater viral sequencing

The complete workflow (**Supporting information S3**) was applied to samples collected from 7 WWTPs across Beijing. The mean proportion of reads mapped to target viruses reached 4.69% (**Table S11**), which is among the highest levels reported in comparable HC-based wastewater viral sequencing studies^11^. Furthermore, the workflow enabled frequent detection of 15 RNA viruses in wastewater (**Figure S15**), including members of the *Caliciviridae* (NoV GI/GII/GIV and Sapovirus), *Astroviridae* (AstV), *Picornaviridae* (Aichi, Coxsackievirus A2/A4/A10, Enterovirus C, Rhinovirus A and Salivirus), *Orthomyxoviridae* (INF) and *Coronaviridae* (SC2), demonstrating the broad-spectrum applicability of this workflow in wastewater surveillance.

Notably, the workflow consistently achieved near-whole-genome coverage of NoV GII with sequencing depths exceeding 1000× (**Figure 2g**). It was also obtained for multiple other viruses, including Aichi, Salivirus (Sali), AstV, Rotavirus (RotV), SC2, and NoV GIV (**Figure 2h**). Moreover, phylogenetic analysis based on multiple sequence alignment (**Text S9**) revealed that NoV GII was predominantly composed of GII.4 Sydney[P16] and GII.17[P17] (**Figure S12**). The presence of GII.4 Sydney[P16], a well-known recombinant lineage, highlights the advantage of WGS in identifying recombination events, insertions, or deletions that may be missed by single-region sequencing. Meanwhile, NoV GI sequences were mainly classified as GI.3[P13] (**Figure S13**), and the phylogenetic tree placed them in close proximity to OR792774.1, a strain isolated from China^31^, indicating consistency between wastewater-derived sequences and circulating strains in the local population. In summary, this study provides a stable, efficient, and broad-spectrum technical solution for WGS of viruses in wastewater, with promising potential for practical application in wastewater-based epidemiology.

### Implications and Limitations

This study highlights the critical role of viral abundance in HC-based viral sequencing from wastewater. We demonstrated that incorporating a filtration step during pretreatment substantially enhances viral abundance and improves sequencing performance, offering insights for the processing of environmental samples in other viral sequencing studies. In addition, yeast tRNA and dU-template were introduced during extraction and library preparation to address the challenge of low nucleic acid yield following filtration-based pretreatment. Both additives are effectively removed in subsequent steps and consequently have no impact on the final sequencing data. This extraction and library preparation strategy for trace nucleic acid samples may serve as a technical reference for other applications encountering similar challenges.

A limitation of this study is that the viral sequencing data have yet to be fully explored. Currently, our analyses rely on consensus sequences derived from reference-genome alignment, while reliable bioinformatic tools for resolving the subtype proportions of multi viruses in wastewater remain underdeveloped. Our future work will focus on the development of deconvolution algorithms tailored to wastewater viruses such as norovirus, with the aim of enabling subtype-level identification and characterization.

## Supporting information

S1 provides additional figures/methods/tables

S2 is the MIQE checklist

S3 describes the hybridization capture-based sequencing workflow in wastewater

S4 lists the GenBank accession numbers of viral reference sequences

## Data Availability

All data generated or analysed during this study are included in this manuscript and its supporting information files. Raw sequencing data have been deposited in the NCBI Sequence Read Archive under BioProject PRJNA1501690.

## Supporting information

**Supporting Information S1** contains the detailed experimental procedures, including 9 supplementary texts, 15 supplementary figures and 16 supplementary tables.

**Supporting Information S2** provides the MIQE checklist for qPCR experiments.

**Supporting Information S3** presents the complete workflow established in this study.

**Supporting Information S4** lists the GenBank accession numbers of the viral reference sequences used in this study.

## Notes

The authors declare no competing financial interest.

## Acknowledgment

This study was supported by the National Natural Science Foundation of China (Grant No. 52425002, 52091543 and 52500043). We sincerely thank Professor Tong Zhang from The University of Hong Kong for his valuable suggestions on this study. We are also grateful to Rui Liang, Jin Yang, Heng Yin and Yuqing Fan from Illumina for providing the Viral Surveillance Panel v1 kit and for their technical assistance. The illustration of the closed Eppendorf tube used in this work was adapted from a drawing by Diogo Losch De Oliveira, sourced from SciDraw.io (https://scidraw.io/drawing/eppendorf-tube-closed-b856d092), and is used under the terms of the CC-BY 4.0 license.

## References

(1) Boehm, A. B. B.; Wolfe, M. K. K.; White, B. L. L.; Hughes, B.; Duong, D.; Bidwell, A. More than a Tripledemic: Influenza A Virus, Respiratory Syncytial Virus, SARS-CoV-2, and Human Metapneumovirus in Wastewater during Winter 2022-2023. Environ. Sci. Technol. Lett. 2023, 10 (8), 622–627. 10.1021/acs.estlett.3c00385.

(2) Zheng, X.; Zhao, K.; Xue, B.; Deng, Y.; Xu, X.; Yan, W.; Rong, C.; Leung, K.; Wu, J. T.; Leung, G. M.; Peiris, M.; Poon, L. L. M.; Zhang, T. Tracking Diarrhea Viruses and Mpox Virus Using the Wastewater Surveillance Network in Hong Kong. Water Res. 2024, 255, 121513. 10.1016/j.watres.2024.121513.

(3) Medema, G.; Heijnen, L.; Elsinga, G.; Italiaander, R.; Brouwer, A. Presence of SARS-Coronavirus-2 RNA in Sewage and Correlation with Reported COVID-19 Prevalence in the Early Stage of the Epidemic in The Netherlands. Environ. Sci. Technol. Lett. 2020, 7 (7), 511–516. 10.1021/acs.estlett.0c00357.

(4) Pitton, M.; McLeod, R. E.; Caduff, L.; Dauletova, A.; de Korne-Elenbaas, J.; Gan, C.; Hablutzel, C.; Holschneider, A.; Kang, S.; Loustalot, G.; Schmidhalter, P.; Schneider, L.; Wettlauffer, A.; Yordanova, D.; Julian, T. R.; Ort, C. A Six-Plex Digital PCR Assay for Monitoring Respiratory Viruses in Wastewater. Nat. Water 2025, 3 (10). 10.1038/s44221-025-00503-x.

(5) Zhang, Z.; Li, Q.; He, F.; Wang, Z.; Zhu, C.; Tu, J.; Li, H.; Yi, L.; Deng, Y.; Fu, S. Sewage Surveillance Revealed the Seasonality and Prevalence of Respiratory Syncytial Virus and Its Implications for Seasonal Immunization Strategy in Low and Middle-Income Regions of China. Water Res. 2025, 270, 122828. 10.1016/j.watres.2024.122828.

(6) Monteiro, S.; Pimenta, R.; Nunes, F.; Cunha, M.; Santos, R. Detection of Dengue Virus and Chikungunya Virus in Wastewater in Portugal: An Exploratory Surveillance Study. Lancet Microbe 2024, 5 (11), 100911. 10.1016/S2666-5247(24)00150-2.

(7) Worp, N.; Nieuwenhuijse, D. F.; Izquierdo-Lara, R. W.; Schapendonk, C. M. E.; Brinch, C.; Jensen, E. E. B.; Munk, P.; Hendriksen, R. S.; Aarestrup, F.; Munnik, B. B. O.; Koopmans, M. P. G.; de Graaf, M.; Moller, F. D.; Petersen, T. N.; Kjeldgaard, J. S.; Svendsen, C. A.; Bego, A.; Power, P.; Rees, C.; Lambrinidis, D.; Neilson, E. H. J.; Gibb, K.; Coventry, K.; Collignon, P.; Cassar, S.; Allerberger, F.; Begum, A.; Hossain, Z. Z.; Worrell, C.; Vandenberg, O.; Pieters, I.; Victorien, D. T.; Salazar Gutierrez, A. D.; Soria, F.; Grujic, V. R.; Mazalica, N.; Rahube, T. O.; Tagliati, C. A.; Rodrigues, D.; Oliveira, G.; Ribeiro de Souza, L. C.; Ivanov, I.; Juste, B. I.; Oumar, T.; Sopheak, T.; Vuthy, Y.; Ngandjio, A.; Nzouankeu, A.; Olivier, Z. A. A. J.; Yost, C. K.; Kumar, P.; Brar, S. K.; Tabo, D.-A.; Adell, A. D.; Paredes-Osses, E.; Cristina Martinez, M.; Cuadros-Orellana, S.; Ke, C.; Zheng, H.; Li, B.; Lau, L. T.; Chung, T.; Jiao, X.; Yu, Y.; Zhao, J.; Bernal Morales, J. F.; Fernanda Valencia, M.; Donado-Godoy, P.; Coulibaly, K. J.; Hrenovic, J.; Jergovic, M.; Karpiskova, R.; Deogratias, Z. N.; Elsborg, B.; Hansen, L. T.; Jensen, P. E.; Abouelnaga, M.; Salem, M. F.; Koolmeister, M.; Legesse, M.; Eguale, T.; Heikinheimo, A.; Le Guyader, S.; Schaeffer, J.; Villacis, J. E.; Sanneh, B.; Malania, L.; Nitsche, A.; Brinkmann, A.; Schubert, S.; Hesse, S.; Berendonk, T. U.; Saba, C. K. S.; Mohammed, J.; Feglo, P. K.; Banu, R. A.; Kotzamanidis, C.; Lytras, E.; Lickes, S. A.; Kocsis, B.; Solymosi, N.; Thorsteinsdottir, T. R.; Hatha, A. M.; Ballal, M.; Bangera, S. R.; Fani, F.; Alebouyeh, M.; Morris, D.; O’Connor, L.; Cormican, M.; Moran-Gilad, J.; Battisti, A.; Diaconu, E. L.; Corno, G.; Di Cesare, A.; Alba, P.; Hisatsune, J.; Yu, L.; Kuroda, M.; Sugai, M.; Kayama, S.; Shakenova, Z.; Kiiyukia, C.; Ng’eno, E.; Raka, L.; Jamil, K.; Fakhraldeen, S. A.; Alaati, T.; Berzins, A.; Avsejenko, J.; Kokina, K.; Streikisa, M.; Bartkevics, V.; Matar, G. M.; Daoud, Z.; Pereckiene, A.; Butrimaite-Ambrozeviciene, C.; Penny, C.; Bastaraud, A.; Rasolofoarison, T.; Collard, J.-M.; Samison, L. H.; Andrianarivelo, M. R.; Banda, D. L.; Amin, A.; Rajandas, H.; Parimannan, S.; Spiteri, D.; Haber, M. V.; Santchurn, S. J.; Vujacic, A.; Djurovic, D.; Bouchrif, B.; Karraouan, B.; Vubil, D. C.; Pal, P.; Schmitt, H.; van Passel, M.; Jeunen, G.-J.; Gemmell, N.; Chambers, S. T.; Mendoza, F. P.; Huete-Pirez, J.; Vilchez, S.; Ahmed, A. O.; Adisa, I. R.; Odetokun, I. A.; Fashae, K.; Sorgaard, A.-M.; Wester, A. L.; Ryrfors, P.; Holmstad, R.; Mohsin, M.; Hasan, R.; Shakoor, S.; Gustafson, N. W.; Schill, C. H.; Zamudio Rojas, M. L.; Echevarria Velasquez, J.; Magtibay, B. B.; Catangcatang, K.; Sibulo, R.; Campos Yauce, F.; Wasyl, D.; Manaia, C.; Rocha, J.; Martins, J.; Alvaro, P.; Wen, D. D. Y.; Shin, H.; Hur, H.-G.; Yoon, S.; Bosevska, G.; Kochubovski, M.; Cojocaru, R.; Burduniuc, O.; Hong, P.-Y.; Perry, M. R.; Gassama, A.; Radosavljevic, V.; Tay, M. Y. F.; Zuniga-Montanez, R.; Wuertz, S.; Gavacova, D.; Pastuchova, K.; Truska, P.; Trkov, M.; Keddy, K.; Esterhuyse, K.; Song, M. J.; Quintela-Baluja, M.; Gomez Lopez, M.; Cerda-Cuellar, M.; Perera, R. R. D. P.; Bandara, N. K. B. K. R. G. W.; Premasiri, H. I.; Pathirage, S.; Charlemagne, K.; Rutgersson, C.; Norrgren, L.; Oern, S.; Boss, R.; Van der Heijden, T.; Hong, Y.-P.; Kumburu, H. H.; Mdegela, R. H.; Hounmanou, Y. M. G.; Chonsin, K.; Suthienkul, O.; Thamlikitkul, V.; Husman, A. M. de R.; Bidjada, B.; Njanpop-Lafourcade, B.-M.; Nikiema-Pessinaba, S. C.; Levent, B.; Kurekci, C.; Ejobi, F.; Kalule, J. B.; Thomsen, J.; Obaidi, O.; Jassim, L. M.; Moore, A.; Leonard, A.; Graham, D. W.; Bunce, J. T.; Zhang, L.; Gaze, W. H.; Lefor, B.; Capone, D.; Sozzi, E.; Brown, J.; Meschke, J. S.; Sobsey, M. D.; Davis, M.; Beck, N. K.; Sukapanpatharam, P.; Phuong, T.; Lilienthal, R.; Kang, S.; Wittum, T. E.; Rigamonti, N.; Baklayan, P.; Chinh, D. V.; Doan, M. N. T.; Nguyen, D. P.; Kwenda, G.; van Bunnik, B.; Woolhouse, M.; Berglund, F.; Larsson, D. G. J. Unveiling the Global Urban Virome through Wastewater Metagenomics. Nat. Commun. 2025, 16 (1), 10707. 10.1038/s41467-025-65208-x.

(8) Karthikeyan, S.; Levy, J.; De Hoff, P.; Humphrey, G.; Birmingham, A.; Jepsen, K.; Farmer, S.; Tubb, H. M.; Valles, T.; Tribelhorn, C. E.; Tsai, R.; Aigner, S.; Sathe, S.; Moshiri, N.; Henson, B.; Mark, A. M.; Hakim, A.; Baer, N. A.; Barber, T.; Belda-Ferre, P.; Chacon, M.; Cheung, W.; Cresini, E. S.; Eisner, E. R.; Lastrella, A. L.; Lawrence, E. S.; Marotz, C. A.; Ngo, T. T.; Ostrander, T.; Plascencia, A.; Salido, R. A.; Seaver, P.; Smoot, E. W.; McDonald, D.; Neuhard, R. M.; Scioscia, A. L.; Satterlund, A. M.; Simmons, E. H.; Abelman, D. B.; Brenner, D.; Bruner, J. C.; Buckley, A.; Ellison, M.; Gattas, J.; Gonias, S. L.; Hale, M.; Hawkins, F.; Ikeda, L.; Jhaveri, H.; Johnson, T.; Kellen, V.; Kremer, B.; Matthews, G.; McLawhon, R. W.; Ouillet, P.; Park, D.; Pradenas, A.; Reed, S.; Riggs, L.; Sanders, A.; Sollenberger, B.; Song, A.; White, B.; Winbush, T.; Aceves, C. M.; Anderson, C.; Gangavarapu, K.; Hufbauer, E.; Kurzban, E.; Lee, J.; Matteson, N. L.; Parker, E.; Perkins, S. A.; Ramesh, K. S.; Robles-Sikisaka, R.; Schwab, M. A.; Spencer, E.; Wohl, S.; Nicholson, L.; McHardy, I. H.; Dimmock, D. P.; Hobbs, C. A.; Bakhtar, O.; Harding, A.; Mendoza, A.; Bolze, A.; Becker, D.; Cirulli, E. T.; Isaksson, M.; Barrett, K. M. S.; Washington, N. L.; Malone, J. D.; Schafer, A. M.; Gurfield, N.; Stous, S.; Fielding-Miller, R.; Garfein, R. S.; Gaines, T.; Anderson, C.; Martin, N. K.; Schooley, R.; Austin, B.; MacCannell, D. R.; Kingsmore, S. F.; Lee, W.; Shah, S.; McDonald, E.; Yu, A. T.; Zeller, M.; Fisch, K. M.; Longhurst, C.; Maysent, P.; Pride, D.; Khosla, P. K.; Laurent, L. C.; Yeo, G. W.; Andersen, K. G.; Knight, R. Wastewater Sequencing Reveals Early Cryptic SARS-CoV-2 Variant Transmission. Nature 2022, 609 (7925), 101-+. 10.1038/s41586-022-05049-6.

(9) Vo, V.; Harrington, A.; Afzal, S.; Papp, K.; Chang, C.-L.; Baker, H.; Aguilar, P.; Buttery, E.; Picker, M. A.; Lockett, C.; Gerrity, D.; Kan, H.-Y.; Oh, E. C. Identification of a Rare SARS-CoV-2 XL Hybrid Variant in Wastewater and the Subsequent Discovery of Two Infected Individuals in Nevada. Sci. Total Environ. 2023, 858, 160024. 10.1016/j.scitotenv.2022.160024.

(10) Zhuang, X.; Vo, V.; Moshi, M. A.; Dhede, K.; Ghani, N.; Akbar, S.; Chang, C.-L.; Young, A. K.; Buttery, E.; Bendik, W.; Zhang, H.; Afzal, S.; Moser, D.; Cordes, D.; Lockett, C.; Gerrity, D.; Kan, H.-Y.; Oh, E. C. Early Detection of Emerging SARS-CoV-2 Variants from Wastewater through Genome Sequencing and Machine Learning. Nat. Commun. 2025, 16 (1), 6272. 10.1038/s41467-025-61280-5.

(11) Kantor, R. S.; Jiang, M. Considerations and Opportunities for Probe Capture Enrichment Sequencing of Emerging Viruses from Wastewater. Environ. Sci. Technol. 2024, 58 (19), 8161–8168. 10.1021/acs.est.4c02638.

(12) John, A.; Kang, S.; Fuhrmann, L.; Topolsky, I.; Kent, C.; Quick, J.; Stadler, T.; Julian, T. R.; Beerenwinkel, N. Characterizing Influenza A Virus Lineages and Clinically Relevant Mutations through High-Coverage Wastewater Sequencing. Water Res. 2025, 287, 124453. 10.1016/j.watres.2025.124453.

(13) Reyne, M. I.; Allen, D. M.; Levickas, A.; Allingham, P.; Lock, J.; Fitzgerald, A.; McSparron, C.; Nejad, B. F.; McKinley, J.; Lee, A.; Bell, S. H.; Quick, J.; Houldcroft, C. J.; Bamford, C. G. G.; Gilpin, D. F.; McGrath, J. W. Detection of Human Adenovirus F41 in Wastewater and Its Relationship to Clinical Cases of Acute Hepatitis of Unknown Aetiology. Sci. Total Environ. 2023, 857, 159579. 10.1016/j.scitotenv.2022.159579.

(14) Brown, J. R.; Roy, S.; Ruis, C.; Romero, E. Y.; Shah, D.; Williams, R.; Breuer, J. Norovirus Whole-Genome Sequencing by SureSelect Target Enrichment: A Robust and Sensitive Method. J. Clin. Microbiol. 2016, 54 (10), 2530–2537. 10.1128/JCM.01052-16.

(15) Ni, G.; Lu, J.; Maulani, N.; Tian, W.; Yang, L.; Harliwong, I.; Wang, Z.; Mueller, J.; Yang, B.; Yuan, Z.; Hu, S.; Guo, J. Novel Multiplexed Amplicon-Based Sequencing to Quantify SARS-CoV-2 RNA from Wastewater. Environ. Sci. Technol. Lett. 2021, 8 (8), 683–690. 10.1021/acs.estlett.1c00408.

(16) Lin, X.; Glier, M.; Kuchinski, K.; Ross-Van Mierlo, T.; McVea, D.; Tyson, J. R.; Prystajecky, N.; Ziels, R. M. Assessing Multiplex Tiling PCR Sequencing Approaches for Detecting Genomic Variants of SARS-CoV-2 in Municipal Wastewater. Msystems 2021, 6 (5), e01068–21. 10.1128/mSystems.01068-21.

(17) Metsky, H. C.; Siddle, K. J.; Gladden-Young, A.; Qu, J.; Yang, D. K.; Brehio, P.; Goldfarb, A.; Piantadosi, A.; Wohl, S.; Carter, A.; Lin, A. E.; Barnes, K. G.; Tully, D. C.; Corleis, B.; Hennigan, S.; Barbosa-Lima, G.; Vieira, Y. R.; Paul, L. M.; Tan, A. L.; Garcia, K. F.; Parham, L. A.; Odia, I.; Eromon, P.; Folarin, O. A.; Goba, A.; Simon-Loriere, E.; Hensley, L.; Balmaseda, A.; Harris, E.; Kwon, D. S.; Allen, T. M.; Runstadler, J. A.; Smole, S.; Bozza, F. A.; Souza, T. M. L.; Isern, S.; Michael, S. F.; Lorenzana, I.; Gehrke, L.; Bosch, I.; Ebel, G.; Grant, D. S.; Happi, C. T.; Park, D. J.; Gnirke, A.; Sabeti, P. C.; Matranga, C. B. Capturing Sequence Diversity in Metagenomes with Comprehensive and Scalable Probe Design. Nat. Biotechnol. 2019, 37 (2), 160-+. 10.1038/s41587-018-0006-x.

(18) Davina-Nunez, C.; Perez, S.; Cabrera-Alvargonzalez, J. J.; Rincon-Quintero, A.; Treinta-Alvarez, A.; Godoy-Diz, M.; Suarez-Luque, S.; Regueiro-Garcia, B. Performance of Amplicon and Capture Based Next-Generation Sequencing Approaches for the Epidemiological Surveillance of Omicron SARS-CoV-2 and Other Variants of Concern. PLoS ONE 2024, 19 (4), e0289188. 10.1371/journal.pone.0289188.

(19) Li, X.; Xu, B.; Lai, Z.; Qin, J.; Liang, C.; Xu, H.; Zhou, D.; Zhou, H.; Zhong, X.; Liu, Z.; Cheng, C.; Long, Y.; Mao, W.; Liao, C.; Feng, W.; Ma, Y.; Zhang, L.; Wang, D.; Tu, H.; He, C.; Lin, Y.; Yao, Q.; Sun, H.; Wu, J.; Ye, Y.; Mishra, N.; Ranjan, A.; Lu, J.; Tang, S.; Guo, C. Capture Sequencing Demonstrates Promising Public Health Potential for Post-COVID Wastewater Surveillance: A Comparative Multi-Technique and Spatiotemporal Analysis. Environ. Int. 2026, 209, 110146. 10.1016/j.envint.2026.110146.

(20) Bibby, K.; Peccia, J. Identification of Viral Pathogen Diversity in Sewage Sludge by Metagenome Analysis. Environ. Sci. Technol. 2013, 47 (4), 1945–1951. 10.1021/es305181x.

(21) Segelhurst, E.; Bard, J. E.; Pillsbury, A. N.; Alam, M. M.; Lamb, N. A.; Zhu, C.; Pohlman, A.; Boccolucci, A.; Emerson, J.; Marzullo, B. J.; Yergeau, D. A.; Nowak, N. J.; Bradley, I. M.; Surtees, J. A.; Ye, Y. Robust Performance of SARS-CoV-2 Whole-Genome Sequencing from Wastewater with a Nonselective Virus Concentration Method. Acs Est Water 2023, 3 (4), 954–962. 10.1021/acsestwater.2c00456.

(22) Tisza, M.; Javornik Cregeen, S.; Avadhanula, V.; Zhang, P.; Ayvaz, T.; Feliz, K.; Hoffman, K. L.; Clark, J. R.; Terwilliger, A.; Ross, M. C.; Cormier, J.; Moreno, H.; Wang, L.; Payne, K.; Henke, D.; Troisi, C.; Wu, F.; Rios, J.; Deegan, J.; Hansen, B.; Balliew, J.; Gitter, A.; Zhang, K.; Li, R.; Bauer, C. X.; Mena, K. D.; Piedra, P. A.; Petrosino, J. F.; Boerwinkle, E.; Maresso, A. W. Wastewater Sequencing Reveals Community and Variant Dynamics of the Collective Human Virome. Nat. Commun. 2023, 14 (1), 6878. 10.1038/s41467-023-42064-1.

(23) Williams, R. C.; Farkas, K.; Garcia-Delgado, A.; Adwan, L.; Kevill, J. L.; Cross, G.; Weightman, A. J.; Jones, D. L. Simultaneous Detection and Characterization of Common Respiratory Pathogens in Wastewater through Genomic Sequencing. Water Res. 2024, 256, 121612. 10.1016/j.watres.2024.121612.

(24) Khan, M.; Li, L.; Haak, L.; Payen, S. H.; Carine, M.; Adhikari, K.; Uppal, T.; Hartley, P. D.; Vasquez-Gross, H.; Petereit, J.; Verma, S. C.; Pagilla, K. Significance of Wastewater Surveillance in Detecting the Prevalence of SARS-CoV-2 Variants and Other Respiratory Viruses in the Community-A Multi-Site Evaluation. One Health 2023, 16, 100536. 10.1016/j.onehlt.2023.100536.

(25) Wyler, E.; Lauber, C.; Manukyan, A.; Deter, A.; Quedenau, C.; Teixeira Alves, L. G.; Wylezich, C.; Borodina, T.; Seitz, S.; Altmüller, J.; Landthaler, M. Pathogen Dynamics and Discovery of Novel Viruses and Enzymes by Deep Nucleic Acid Sequencing of Wastewater. Environ. Int. 2024, 190, 108875. 10.1016/j.envint.2024.108875.

(26) McCall, C.; Elworth, R. A. L. A.; Wylie, K. M.; Wylie, T. N.; Dyson, K.; Doughty, R.; Treangen, T. J.; Hopkins, L.; Ensor, K.; Stadler, L. B. Targeted Metagenomic Sequencing for Detection of Vertebrate Viruses in Wastewater for Public Health Surveillance. Acs Est Water 2023, 3 (9), 2955–2965. 10.1021/acsestwater.3c00183.

(27) Child, H. T.; Airey, G.; Maloney, D. M.; Parker, A.; Wild, J.; McGinley, S.; Evens, N.; Porter, J.; Templeton, K.; Paterson, S.; van Aerle, R.; Wade, M. J.; Jeffries, A. R.; Bassano, I. Comparison of Metagenomic and Targeted Methods for Sequencing Human Pathogenic Viruses from Wastewater. Mbio 2023, 14 (6), e01468–23. 10.1128/mbio.01468-23.

(28) Chen, Y.; Wang, Y.; Paez-Espino, D.; Polz, M. F.; Zhang, T. Prokaryotic Viruses Impact Functional Microorganisms in Nutrient Removal and Carbon Cycle in Wastewater Treatment Plants. Nat. Commun. 2021, 12 (1), 5398. 10.1038/s41467-021-25678-1.

(29) Tao, X.; Feng, S.; Li, S.; Chen, G.; Wang, J.; Xu, L.; Fu, X.; Yu, J.; Xu, S. A Novel Strand-Specific RNA-Sequencing Protocol Using dU-Adaptor-Assembled Tn5. J. Exp. Bot. 2023, 74 (6), 1806–1820. 10.1093/jxb/erac515.

(30) Greagg, M. A.; Fogg, A. M.; Panayotou, G.; Evans, S. J.; Connolly, B. A.; Pearl, L. H. A Read-Ahead Function in Archaeal DNA Polymerases Detects Promutagenic Template-Strand Uracil. Proc. Natl. Acad. Sci. U. S. A. 1999, 96 (16), 9045–9050. 10.1073/pnas.96.16.9045.

(31) Li, C.; Song, S.; Huang, X.; Liu, X.; Lv, H.; Shen, Y.; Wei, X.; Zhang, W.; Xu, Y. Molecular Epidemiology and Genetic Diversity of Norovirus among Hospitalized Patients with Acute Gastroenteritis in Shandong, China, 2016–2018. J. Med. Virol. 2023, 95 (12), e29339. 10.1002/jmv.29339.

