## Supplementary material for "Maximizing viral abundance for enhanced sequencing performance: A hybridization capture-based sequencing workflow in wastewater": S1 provides additional figures/methods/tables

*Chenyang Xu: E-mail: xu-cy@mail.tsinghua.edu.cn; Tel: +86 18811555318

*Xia Huang: E-mail: xhuang@tsinghua.edu.cn; Tel: +86 (10) 6277-2324

#### Summary

Number of Texts: 10

Number of Figures: 15

Number of Tables: 16

### Contents

**Text** ... **1**

Text S1. Two pre-treatment methods and nucleic acid extraction, enzymatic digestion, library construction and sequencing ... 1

Text S2. Calculation of virus abundance in wastewater ... 3

Text S3. Experimental procedures for four pre-treatment methods ... 4

Text S4. Hybridization capture simulation experiment ... 6

Text S5. qPCR experiment procedures ... 7

Text S6. Protocol modifications following yeast tRNA addition and spiking optimization experiment ... 8

Text S7. Synthesis, clearance verification, and performance evaluation of the deoxyuridine (dU)-replaced template ... 9

Text S8. Ribosomal rRNA blocking and verification ... 10

Text S9 Application of the complete workflow to wastewater samples ... 11

Text S10. Bioinformatics analysis methods ... 12

**Figure** ... **14**

Figure S1. Comparison of viral coverage and mean depth between DC and FC (with or without DNase I treatment) for four viruses ... 14

Figure S2. Dilution curves of viral coverage for four viruses (NoV GII, AstV, Aichi, and SC2) under DC and FC (with or without DNase I treatment). ... 15

Figure S3. Domain-level taxonomic composition under DC and FC (with or without DNase I treatment) ... 16

Figure S4. Dye-tracing experiment simulating liquid residual during washing steps in hybridization capture. ... 17

Figure S5. Evaluation of hybridization capture performance under simulated ideal conditions. ... 18

Figure S6. Negative impact of FC on library quality and hybridization capture efficiency. ... 19

Figure S7. Fold enrichment of NoV GII concentration with varying yeast tRNA spiking amounts using the Qiagen RNeasy PowerMicrobiome Kit. ... 20

Table S13 Sequencing coverage of multi-viruses in wastewater samples ... 37

Table S14 Sequencing mean depth (depth per M reads) of multi-viruses in different WWTPs ... 37

Table S15 Primer and probe sequences used in this study ... 38

Table S16 References of abundance data for selected viruses in wastewater ... 40

References ... 44

### Text

#### Text S1. Two pre-treatment methods and nucleic acid extraction, enzymatic digestion, library construction and sequencing

**Sample collection:** Wastewater influent samples (2 L, 24-h composite) were collected from a wastewater treatment plant in Beijing in February 2024. Samples were immediately transported to the laboratory on ice packs at 4 °C, incubated in a 60 °C water bath for 30 min, and processed without delay.

**Direct Concentration (DC):** For 100 mL of wastewater, add 100 μL of 30 g/L sterile $FeCl_3$ solution[1] (filter-sterilized through a 0.45 μm membrane). Mix thoroughly and let stand for 15 min. Centrifuge at 8000 × g for 15 min. Discard the supernatant. Resuspend the pellet in nuclease-free water, divide into two equal aliquots, and centrifuge at 13000 × g for 1 min. Discard the supernatant. Resuspend the pellet in the prepared buffer (0.2 g/L ascorbic acid mixed 1:1 with 2 mol/L Tris-HCl, pH 7.4, filter-sterilized through a 0.45 μm membrane) to a final volume of 250 μL.

**Filtration Concentration (FC):** For 1 L of wastewater, centrifuge at 8000 × g for 15 min. Pass the supernatant through a 0.45 μm sterile disposable filtration device (PES membrane, Bioland, PES90-L500). Add 1 mL of 30 g/L sterile $FeCl_3$ solution (filter-sterilized through a 0.45 μm membrane) to the filtrate[1]. Mix thoroughly and let stand for 15 min. Centrifuge at 8000 × g for 15 min. Discard the supernatant. Resuspend the pellet in the prepared buffer (as described above). Add PEG 8000 (50% w/v, filter-sterilized through a 0.45 μm membrane; final concentration 10%) and NaCl solution (3 mol/L, filter-sterilized through a 0.45 μm membrane; final concentration 1 mol/L). Mix thoroughly and incubate at 4 °C for 30 min. Centrifuge at 8000 × g for 15 min. Discard the supernatant to obtain the concentrated sample.

**Nucleic acid extraction:** For both DC- and FC-processed samples, nucleic acids were extracted using an in-house-developed extraction kit (commercialized by Tiangen as the TGuide Smart Ultra Virus DNA/RNA Kit, Cat. No. OSR-610-01). Extracted nucleic acids were quantified using the Qubit 4 dsDNA High Sensitivity and RNA High Sensitivity assays.

**Enzymatic digestion and recovery:** A 50 μL aliquot of extracted nucleic acid was treated with DNase I (Tiangen, 5 U/μL, RT411) at 37 °C for 30 min. The digested products were recovered using the MagMax kit (Thermo Fisher, A42352). DC-digested samples are denoted DC-DNase, with DC controls as DC-Control; FC-digested samples are denoted FC-DNase, with FC controls as FC-Control.

**qPCR quantification:** Norovirus (NoV) GII was quantified by RT-qPCR (Yeasen, 11213ES) and qPCR (Yeasen, 11211ES). Detailed procedures are provided in **Text S5**.

**Library construction and sequencing:** Reverse transcription, second-strand cDNA synthesis, library construction, and hybridization capture were performed using the Illumina

Viral Surveillance Panel v1 (VSP) kit. Sequencing was conducted on a NovaSeq X Plus platform using a PE150 strategy.

#### Text S2. Calculation of virus abundance in wastewater

Virus concentration data for various viruses in wastewater were compiled from published literature (**Table S16**). For each virus category, values between the 25th and 75th percentiles were used. Nucleic acid concentrations after wastewater concentration and extraction were derived from Qubit dsDNA/RNA readings reported for three different concentration methods in the literature[2]. The fold enrichment was assumed to be 100.

**For dsDNA viruses (e.g., adenovirus):**

$$Abundance = \frac{virus\ concentration \times genome\ length \times Mr_{base\ pair} \times fold\ enrichment}{DNA\ concentration \times N_A}$$

**For dsRNA viruses (e.g., rotavirus):**

$$Abundance = \frac{virus\ concentration \times genome\ length \times Mr_{base\ pair} \times fold\ enrichment}{RNA\ concentration \times N_A}$$

**For ssRNA viruses (e.g., astrovirus, norovirus, enterovirus, SARS-CoV-2, influenza virus):**

$$Abundance = \frac{virus\ concentration \times genome\ length \times Mr_{ribonnuleotide} \times fold\ enrichment}{RNA\ concentration \times N_A}$$

$Mr_{base\ pair}$: molar mass of a base pair, taken as 650 g/mol

$Mr_{ribonnuleotide}$: molar mass of a nucleotide, taken as 340 g/mol

$N_A$: Avogadro’s constant, taken as $6.02 \times 10^{23}$ $mol^{-1}$

genome length: viral genome length

To estimate the minimum virus abundance required in the final library for adequate sequencing performance, the following calculation was performed:

Assuming 10 M total reads, a 10000 nt RNA virus, a mean sequencing depth of 100×, PE150 sequencing, and a median insert size of 150 bp, the number of reads mapping to the viral reference genome is:

$$virus\ reads = \frac{genome\ length \times mean\ depth}{median\ insert\ size} = \frac{10000 \times 100}{150} = 6667\ reads$$

Assuming no sequencing bias, the abundance of this virus in the final library is:

$$Abundance = \frac{virus\ reads}{total\ reads} = \frac{6667}{10 \times 10^6} = 6.67 \times 10^{-4}$$

#### Text S3. Experimental procedures for four pre-treatment methods

**Sample collection:** Wastewater influent samples (2 L, 24-h composite) were collected from 4 wastewater treatment plants in Beijing in May 2026. Samples were immediately transported to the laboratory on ice packs at 4 °C, incubated in a 60 °C water bath for 30 min, and processed without delay.

**DC:** For 200 mL of wastewater, add 200 μL of 30 g/L sterile $FeCl_3$ solution (filter-sterilized through a 0.45 μm membrane). Mix thoroughly and let stand for 15 min. Centrifuge at 8000 × g for 15 min. Discard the supernatant. Resuspend the pellet in nuclease-free water, divide into four equal aliquots, and centrifuge at 13000 × g for 1 min. Discard the supernatant. Resuspend the pellet in the prepared buffer (0.2 g/L ascorbic acid mixed 1:1 with 2 mol/L Tris-HCl, pH 7.4, filter-sterilized through a 0.45 μm membrane) to a final volume of 250 μL.

**Low-Speed Centrifugation (LSC):** For 200 mL of wastewater, centrifuge at 2000 × g for 15 min. To the supernatant, add 500 μL of 30 g/L sterile $FeCl_3$ solution (filter-sterilized through a 0.45 μm membrane). Mix thoroughly and let stand for 15 min. Centrifuge at 8000 × g for 15 min. Discard the supernatant. Resuspend the pellet in nuclease-free water, divide into two equal aliquots, and centrifuge at 13000 × g for 1 min. Discard the supernatant. Resuspend the pellet in the prepared buffer to a final volume of 250 μL.

**High-Speed Centrifugation (HSC):** For 500 mL of wastewater, centrifuge at 8000 × g for 15 min. To the supernatant, add 500 μL of 30 g/L sterile $FeCl_3$ solution (filter-sterilized through a 0.45 μm membrane). Mix thoroughly and let stand for 15 min. Centrifuge at 8000 × g for 15 min. Discard the supernatant. Resuspend the pellet in nuclease-free water, divide into two equal aliquots, and centrifuge at 13000 × g for 1 min. Discard the supernatant. Resuspend the pellet in the prepared buffer to a final volume of 250 μL.

**FC:** For 500 mL of wastewater, centrifuge at 8000 × g for 15 min. Pass the supernatant through a 0.45 μm flat-top filter (PES membrane, 0.45 μm, Bioland). To the filtrate, add 500 μL of 30 g/L sterile $FeCl_3$ solution (filter-sterilized through a 0.45 μm membrane). Mix thoroughly and let stand for 15 min. Centrifuge at 8000 × g for 15 min. Discard the supernatant. Resuspend the pellet in nuclease-free water, divide into two equal aliquots, and centrifuge at 13000 × g for 1 min. Discard the supernatant. Resuspend the pellet in the prepared buffer to a final volume of 250 μL.

**Nucleic acid extraction and qPCR quantification:** For DC- and FC-processed samples, nucleic acids were extracted using the in-house kit (TGuide Smart Ultra Virus DNA/RNA Kit, Cat. No. OSR-610-01). For untreated raw wastewater, extraction was performed using the MagMax kit (Thermo Fisher, A42352). Extracted nucleic acids were quantified using Qubit 4 dsDNA High Sensitivity and RNA High Sensitivity assays. RT-qPCR was performed for SARS-CoV-2 (SC2), NoV GII, enterovirus (EV), astrovirus (AstV), rotavirus (RotV), influenza virus

(INF), pepper mild mottle virus (PMMoV), and cucumber green mottle mosaic virus (CGMMV) (Yeasen, 11213ES). qPCR was performed for adenovirus (AdeV) (Yeasen, 11211ES). SYBR Green-based qPCR was used for the 16S-V4 gene (Q312-02, Vazyme). Detailed procedures are provided in **Text S5**. Since the RNA concentration of the FC sample was below the detection limit of the Qubit assay (**Table S5**), we estimated its RNA concentration using the 16S V4 gene concentrations obtained from different pretreatment methods.

### Text S4. Hybridization capture simulation experiment

**Dye tracer simulation:** A Rhodamine B solution at an initial concentration of 10 g/L was mixed 1:1 (v/v) with streptavidin magnetic beads (Thermo Fisher, Dynabeads MyOne Streptavidin C1, 65001) across five replicate groups. After thorough mixing, the tubes were placed on a magnetic stand for 2 min. The supernatant was collected as Wash0. An equal volume of 1× wash buffer (2× buffer containing 10 mmol/L Tris-HCl, 1 mmol/L EDTA, and 2 mol/L NaCl, diluted 1:1 with nuclease-free water) was added. After mixing and magnetic separation, the supernatant was collected as Wash1. This process was repeated for a total of four washes, yielding supernatants Wash0-Wash4. For the five replicate groups, the number of washes was set to 0-4, with 20 μL of TE buffer added at elution, denoted Eluate0-Eluate4.

**Hybridization capture simulation under ideal conditions:** A pair of 5’-biotinylated NoV primer (F: 5’-biotin-CARGARBCNATGTTYAGRTGGATGAG-3’, R:5’-biotin-CCRCCNGCATRHCCRTTRTACAT-3’, synthesized by Sangon Biotech) was used to amplify a NoV reference sequence. After AMPure XP purification, biotinylated NoV amplicons were obtained. In parallel, the 16S V3-V4 region was amplified using primers (F: 5’ CCTACGGGAGGCAGCAG-3’, R:5’-GGACTACHVGGGTWTCTAAT-3’, synthesized by Sangon Biotech) and purified to obtain 16S amplicons. The NoV and 16S amplicons were mixed at three molar ratios (NoV: total molar ratio = $10^{-4}$, $10^{-5}$, $10^{-6}$). Hybridization capture was performed using streptavidin magnetic beads (Thermo Fisher, Dynabeads MyOne Streptavidin C1, 65001) with a hybridization program of 58 °C for 15 min. After hybridization, the mixture was placed on a magnetic stand for 2 min, and the supernatant was collected as Wash0. Four subsequent washes were performed as described above, yielding Wash0-Wash4. Elution was performed with 20 μL TE buffer for each wash condition (Eluate0-Eluate4). NoV GII (Yeasen, 11213ES) and 16S-V4 gene (Q312-02, Vazyme) concentrations in Eluate0-Eluate4 were determined by qPCR with four-fold serial dilution to avoid PCR inhibition. Detailed qPCR procedures are provided in **Text S5**. Abundance in this experiment was calculated as the molar fraction of NoV fragments relative to the total fragments.

#### Text S5. qPCR experiment procedures

For Taqman qPCR, the Hieff Unicon® Universal TaqMan Multiplex qPCR Master Mix (11211ES, Yeasen) was used with 5 μL of cDNA or DNA template. The primers and probes targeting NoV GII and AdeV were shown in **Table S15**. The final concentrations of each primer and probe were 500 nM and 250 nM, respectively. The thermal cycling conditions consisted of initial denaturation at 95 °C for 5 min, followed by 45 cycles of 95 °C for 15 s and 60 °C for 30 s on an Applied Biosystems QuantStudio 3 qPCR machine (ThermoFisher). Each batch of qPCR assays included a non-template control (NTC) and a series of standard samples. Detailed information about the standard curve, limit of detection and specificity of each reaction was listed in the attached MIQE checklist (**Supporting Information S2**).

For Taqman RT-qPCR, the Hieff Unicon® V Universal Multiplex One Step RT-qPCR Probe Kit (11213ES, Yeasen) was used with 5 μl of RNA template. The primers and probes targeting NoV GII, AstV, EV, RotV, SC2, INF, PMMoV and CGMMV were shown in **Table S15**. The final concentrations of each primer and probe were 500 nM and 250 nM, respectively. The thermal cycling conditions consisted of reverse transcription at 50 °C for 10 min and initial denaturation at 95 °C for 5 min, followed by 40 cycles of 95 °C for 15 s and 60 °C for 30 s on an Applied Biosystems QuantStudio 3 qPCR machine (ThermoFisher). Each batch of RT-qPCR assays included a non-template control (NTC) and a series of standard samples. Detailed information about the standard curve, limit of detection and specificity of each reaction was listed in the attached MIQE checklist (**Supporting Information S2**).

For SYBR Green-based qPCR, the ChamQ Blue Universal SYBR qPCR Master Mix (Q312-02, Vazyme) was used with 5 μl cDNA or DNA template. The primers targeting 16S-V4 and PhiX174 were shown in **Table S15**. The final concentration of each primer was 500 nM. The thermal cycling conditions consisted of an initial denaturation at 95 °C for 5 min, followed by 40 cycles of 95 °C for 15 s and 60 °C for 30 s, with a default melting curve step subsequently performed by the instrument on an Applied Biosystems QuantStudio 3 qPCR machine (ThermoFisher). Each batch of qPCR assays included a non-template control (NTC). Detailed information about the standard curve, limit of detection and specificity of each reaction was listed in the attached MIQE checklist (**Supporting Information S2**).

#### Text S6. Protocol modifications following yeast tRNA addition and spiking optimization experiment

In this study, two nucleic acid extraction kits supplemented with yeast tRNA (Thermo Fisher, AM7119) were selected, and the corresponding procedures were optimized to maximize target fragment recovery.

**TGuide Smart Ultra Virus DNA/RNA Kit (Cat. No. OSR-610-01):** During extraction, 100 μL of isopropanol was added to the binding buffer (GHH), and 5 μL of 400 ng/μL yeast tRNA (Thermo Fisher, AM7119) was added to the elution buffer.

**Qiagen RNeasy PowerMicrobiome Kit:** After the IRS step, the supernatant was mixed with PM3 and absolute ethanol at a 1:1:3 volume ratio. The mixture was loaded onto the column in six passes, followed by two additional washes with PM5 and two washes with PM4. The relationship between the amount of yeast tRNA extracted using the Qiagen RNeasy PowerMicrobiome Kit and the fold increase in NoV GII concentration is presented in **Figure S7**.

**Yeast tRNA spiking optimization experiment**

Wastewater influent samples (2.5 L, 24-h composite) were collected from a wastewater treatment plant in Beijing in April 2024 and pretreated using the FC protocol described in **Text S1**. Prior to nucleic acid extraction, 0, 2, 5, 10 or 25 μg of yeast tRNA (Thermo Fisher, AM7119) was spiked into parallel samples. Nucleic acid extraction and enzymatic digestion were then performed following the procedures described above and **Text S1**. The concentration of NoV GII was determined by RT-qPCR both before and after enzymatic digestion. Detailed qPCR procedures are provided in **Text S5**.

#### Text S7. Synthesis, clearance verification, and performance evaluation of the deoxyuridine (dU)-replaced template

A PhiX174 fragment was synthesized (Sangon Biotech) and amplified for 20 cycles using hot-start Taq polymerase (Takara, R007A) with dNTP-dUTP (Beyotime, D7376) as the substrate (primers listed in **Table S15**). The PCR product was purified using AMPure XP beads (Beckman, A63880) to obtain the deoxyuridine (dU)-replaced template (dU-template).

To verify the clearance capacity of Uracil DNA Glycosylase (UDG) (Sangon Biotech, B110042-0200), 10 pg and 100 pg of pBR322 plasmid (Sangon Biotech) were each spiked with 10 ng of the dU-template and processed through library construction. For each concentration, both UDG-treated and control groups were included. All libraries were sequenced on a NovaSeq X Plus platform using a PE150 strategy. The clearance efficiency of UDG was evaluated by analyzing the proportion of reads mapping to the PhiX174 reference genome.

Additionally, agarose gel electrophoresis was used to compare band intensity of dU-template with and without UDG treatment, as well as normal templates (synthesized with dNTPs, without dUTP) with and without UDG treatment. SYBR Green qPCR was also performed to assess PhiX174 amplification before and after UDG treatment (Q312-02, Vazyme).

Wastewater influent samples (2.5 L, 24-h composite) were collected from a wastewater treatment plant in Beijing in April 2024 and pretreated using the FC protocol described in **Text S1**. Three groups were then processed for nucleic acid extraction and library preparation. The Control group followed the procedures in **Text S1** without modification. For the dU group, 3 ng of dU-template was added before dscDNA recovery, and UDG treatment was applied prior to library amplification to remove the template (details in **Supporting Information S3**). The dU+tRNA group received the same treatment as the dU group, with an additional 10 μg of yeast tRNA spiked in before nucleic acid extraction. Sequencing was performed on a NovaSeq X Plus platform with a PE150 strategy. Bioinformatic analysis was carried out following the procedures described in **Text S10**.

#### Text S8. Ribosomal rRNA blocking and verification

Wastewater influent samples (2.5 L, 24-h composite) were collected from a wastewater treatment plant in Beijing in April 2024 and pretreated using the FC protocol described in **Text S1**. Nucleic acid extraction and enzymatic digestion were performed as described in **Supporting Information S3**. RNA recovered after enzymatic digestion was fragmented and subjected to rRNA blocking using the Qiagen FastSelect–5S/16S/23S Kit (335925). Total RNA (15 μL reaction volume) was mixed with specific probes at four concentration gradients (500×, 1000×, 5000×, and 10000×, where 500× denotes a 1/500 dilution of the probe relative to the reaction volume, and so forth), followed by thermal incubation at 89 °C for fragmentation and stepwise cooling (75 °C to 25 °C) to achieve selective hybridization of probes to target rRNA. The recovered RNA, purified using QIAseq beads, was used directly for subsequent library construction. Library preparation was performed as described in **Supporting Information S3**. The resulting libraries were named 500×, 1000×, 5000×, and 10000× rRNA blocking probe groups, respectively. Sequencing was carried out on a NovaSeq X Plus platform using a PE150 strategy.

NoV GII and 16S-V4 fragment concentrations after rRNA blocking were quantified by qPCR (Yeasen, 11211ES and Q312-02, Vazyme). Detailed qPCR procedures are provided in **Text S5**. The effect of rRNA blocking on viral sequences was assessed by evaluating NoV GII coverage. The rRNA removal efficiency was evaluated by aligning reads to the SILVA SSU database (SILVA_138_2_k2db.tgz).

### Text S9 Application of the complete workflow to wastewater samples

Nine wastewater influent samples (2 L, 24-h composite) were collected from seven wastewater treatment plants in Beijing during June and August 2024. Samples were immediately transported to the laboratory on ice packs at 4 °C, incubated in a 60 °C water bath for 30 min, and processed without delay. All experimental procedures were performed following the protocols described in **Supporting Information S3**. The recovery rates of PMMoV and CGMMV were employed as quality control metrics for the pretreatment process. Sequencing was carried out on a NovaSeq X Plus platform using a PE150 strategy. Bioinformatic analysis was conducted according to the procedures in **Text S10**.

### Text S10. Bioinformatics analysis methods

#### Viral coverage and sequencing depth analysis

Raw sequencing data were first quality-controlled using fastp[3] (v0.23.4) with default parameters for adapter removal and low-quality base filtering. Cleaned reads were aligned to a reference genome database using Bowtie2[4] (v2.5.3) with default parameters. SAM files were converted to BAM format, and samtools[5] (v1.19.2) was used to filter unmapped and non-concordant reads, followed by coordinate sorting and indexing. Genome coverage percentage and per-base sequencing depth were calculated using samtools coverage and samtools depth, respectively. Coverage was defined as the proportion of genome bases covered at ≥10× depth. Mean sequencing depth was calculated as the average depth across all genomic positions.

#### Viral reference genome database construction

Reference genome sequences were downloaded from the NCBI GenBank database, comprising the complete genomes of all target viruses analyzed in this study (accession numbers listed in the **Supporting information S4**). A Bowtie2[4] (v2.5.3) alignment index was built using default parameters.

#### NoV GI reference genome database construction

Due to the poor alignment performance of NoV GI reference sequences within the VSP panel, a dedicated NoV GI reference database was constructed. A total of 239 full-length NoV GI sequences were downloaded from NCBI GenBank and clustered at a 0.7 similarity threshold using CD-HIT[6] (v4.8.1), yielding 6 representative reference sequences (accession numbers listed in the **Supporting information S4**). A Bowtie2[4] (v2.5.3) index was built with default parameters for downstream alignment and coverage analysis of NoV GI reads.

#### Taxonomic composition analysis

To evaluate the sequence proportions of bacteria, fungi, eukaryotes, and viruses in each sample, taxonomic classification was performed on quality-controlled reads using Kraken2[7] (v2.0.7-beta) with the standard Kraken2 database and default parameters. Sequence proportions were tabulated for bacteria, fungi, eukaryotes, and viruses based on the taxonomic ranks reported.

#### rRNA compositional analysis

To assess the proportion of ribosomal RNA in the sequencing data, quality-controlled reads were aligned to the SSU (16S/18S rRNA) and LSU (23S/28S rRNA) reference sequences of the SILVA[8] database (Release 138.2). As the SILVA database contains RNA sequences (with U), all sequences were converted to DNA by replacing U with T prior to index construction. Bowtie2[4] (v2.5.3) indices were built separately for SSU and LSU with default parameters. The number and proportion of reads mapping to SSU and LSU were reported.

#### PhiX174 and yeast tRNA alignment

To evaluate potential contamination from exogenous sequences in the sequencing data, the reads after quality control were aligned against the PhiX174 reference genome (NCBI Assembly: GCF_000819615.1) and the yeast tRNA reference sequences. The latter were obtained from the tRNAscan-SE[9] database, comprising mature tRNA sequences of *Saccharomyces cerevisiae*, which were deduplicated and converted from U to T prior to alignment with Bowtie2[4] (v2.5.3) using default settings.

#### Rarefaction curves

To evaluate the effect of sequencing data on viral genome coverage and sequencing depth, specific numbers of read pairs were randomly subsampled from quality-controlled paired-end data using SeqKit[10] (v2.12.0). Subsampled sizes were 0.001M, 0.002M, 0.005M, 0.01M, 0.02M, 0.05M, 0.1M, 0.2M, 0.5M, 1M, 2M, 5M, 7.5M, 10M, 15M, 20M, and 30M. For each subset, the same alignment pipeline was applied. Rarefaction curves were plotted with the number of subsampled reads on the x-axis and coverage on the y-axis, to determine the minimum sequencing depth required for near-complete genome coverage.

#### Phylogenetic analysis

Consensus sequences for each sample were generated from BAM files using samtools[5] (v1.19.2) and iVar[11] (v1.4.4) with the following parameters: minimum base frequency threshold of 50%, minimum coverage depth of 10×, and minimum base quality of 20. Positions failing these thresholds were called as N. Consensus sequences from all samples were merged with NoV GII, NoV GI, and AstV reference sequences downloaded from GenBank. Multiple sequence alignment was performed using MAFFT[12] (v7.520) with default parameters. Maximum-likelihood phylogenetic trees were constructed separately for NoV GII, NoV GI, and AstV using FastTree[13] (v2.2.0) under the GTR nucleotide substitution model. Trees were visualized and annotated using the online platform TvBot[14].

### Figure

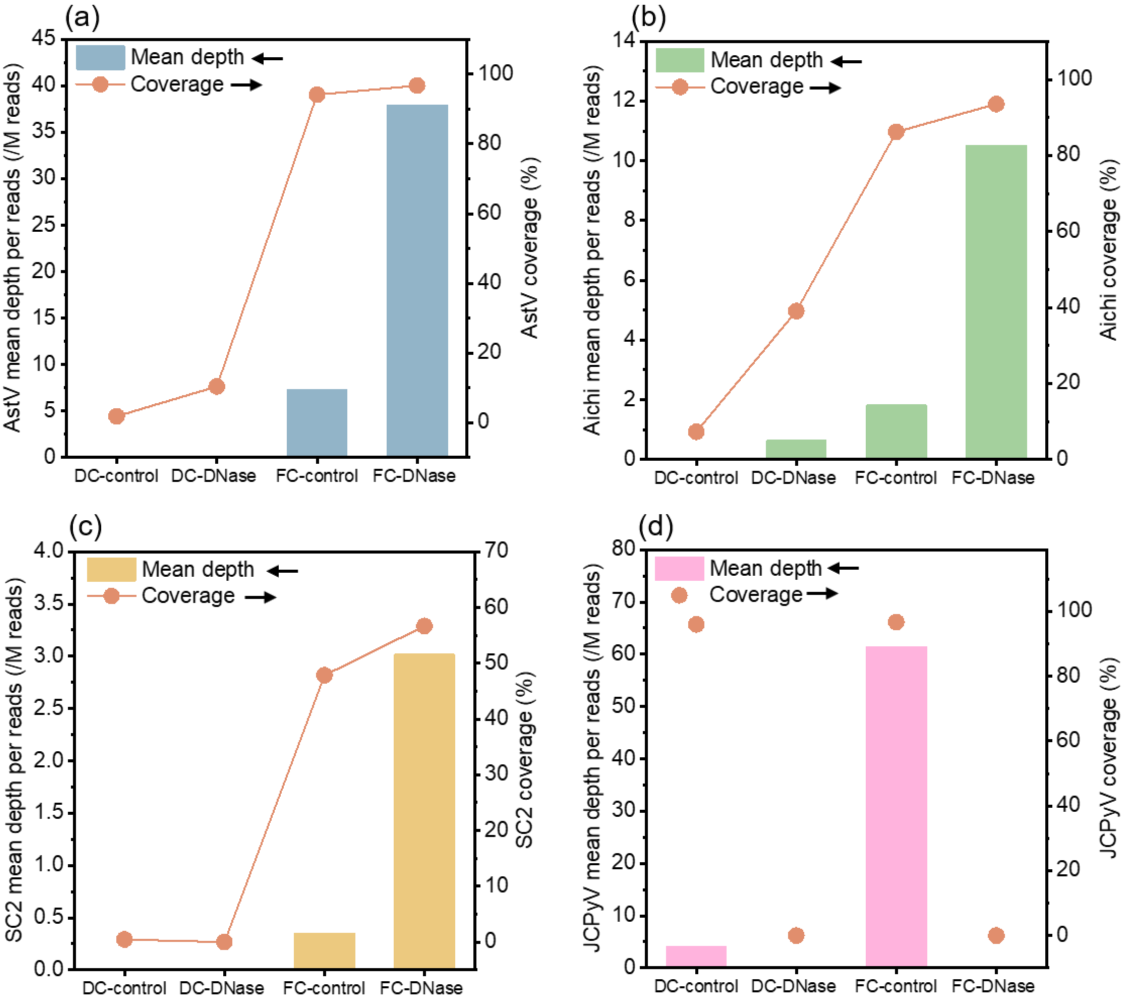

**Figure S1. Comparison of viral coverage and mean depth between DC and FC (with or without DNase I treatment) for four viruses**: (a) AstV (RNA virus), (b) Aichi (RNA virus), (c) SC2 (RNA virus), and (d) JC polyomavirus (JCPyV , DNA virus).

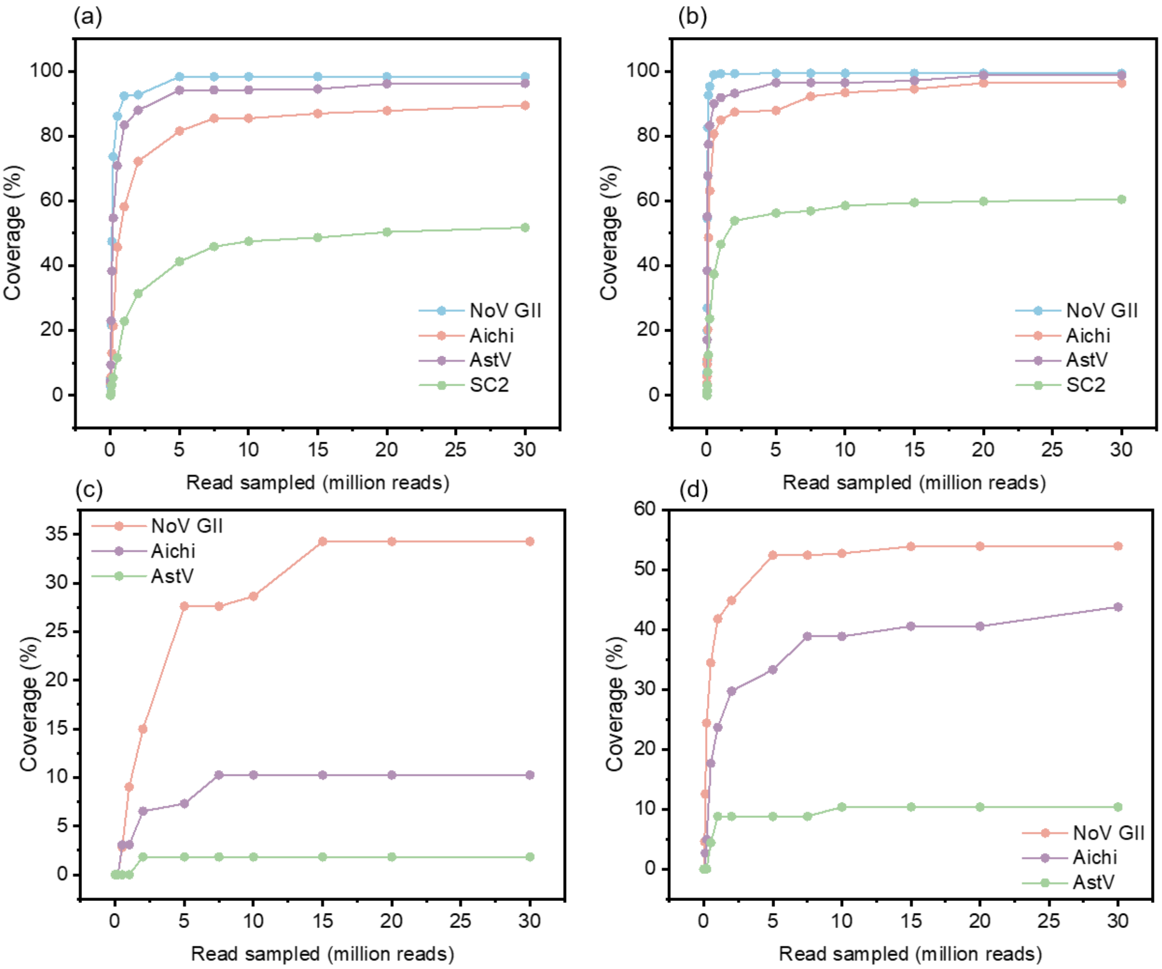

**Figure S2. Dilution curves of viral coverage for four viruses (NoV GII, AstV, Aichi, and SC2) under DC and FC (with or without DNase I treatment).** (a) FC-Control, (b) FC-DNase, (c) DC-Control, (d) DC-DNase. SC2 data are not shown in (c) and (d) due to zero coverage.

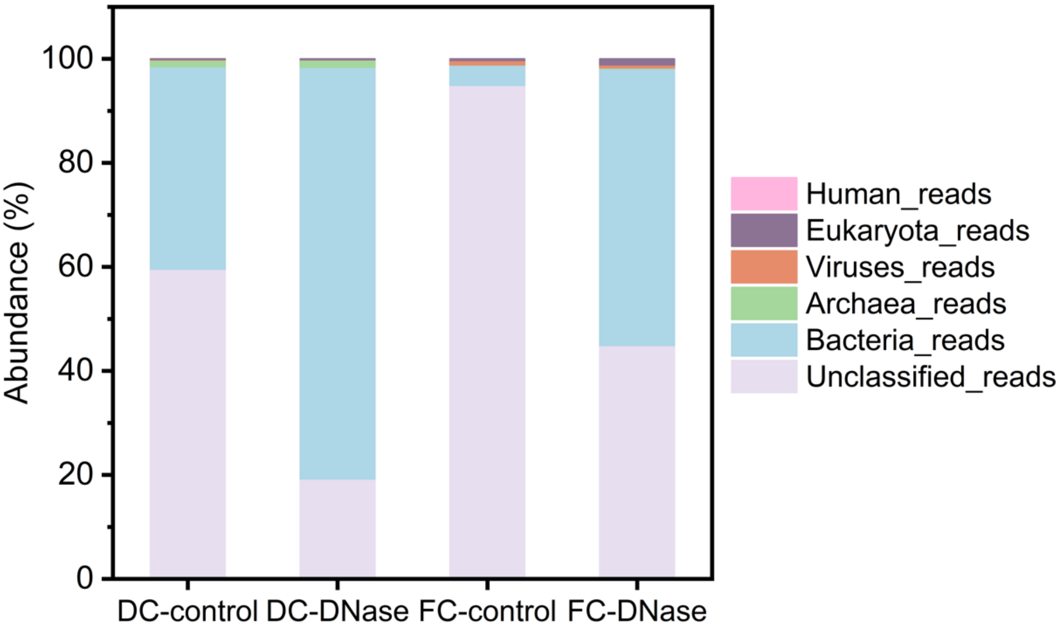

**Figure S3. Domain-level taxonomic composition under DC and FC (with or without DNase I treatment).** Unclassified represents reads that could not be assigned to any known taxonomic unit by Kraken2, and human reads denotes reads classified as Homo sapiens.

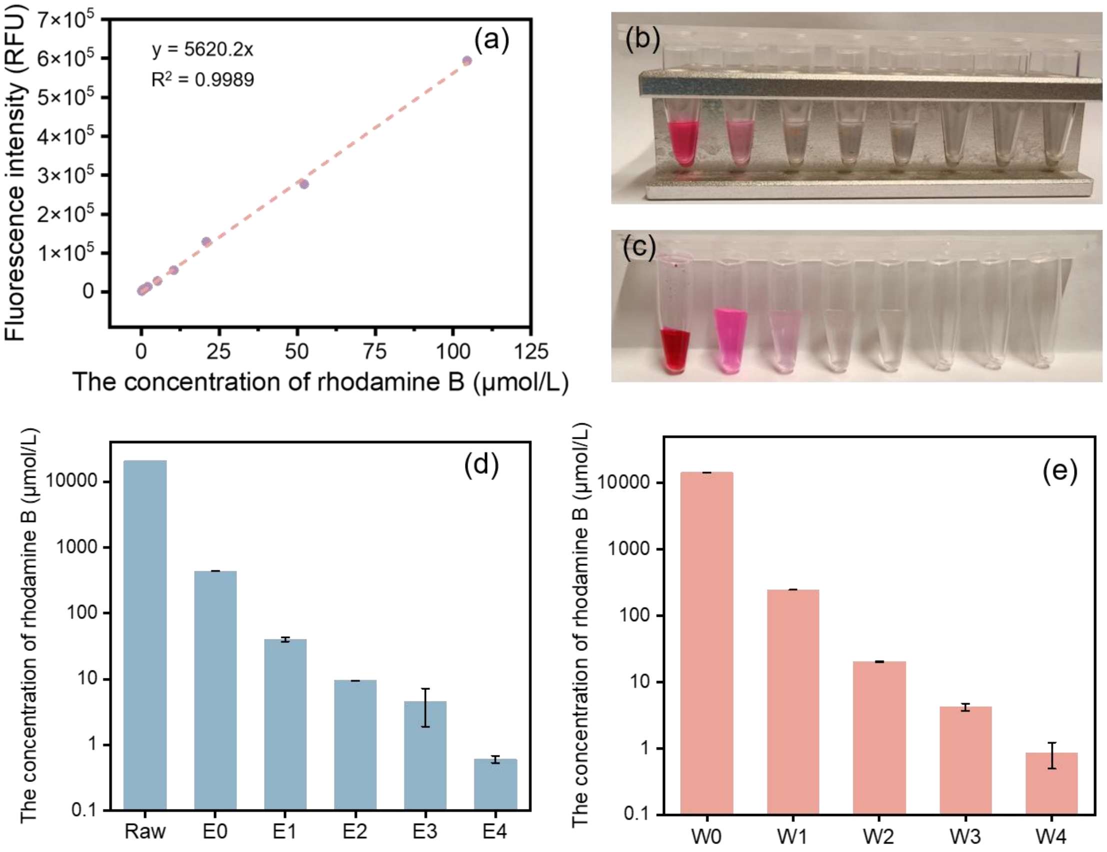

**Figure S4. Dye-tracing experiment simulating liquid residual during washing steps in hybridization capture.** (a) Correlation between rhodamine B concentration and ROX fluorescence intensity. (b) Color changes from Eluate0-Eluate4 (abbreviated as E0–E4). (c) Color changes from Wash0-Wash4 (abbreviated as W0–W4). (d) Rhodamine B concentrations in E0–E4; Raw represents the concentration in the original solution. (e) Rhodamine B concentrations in W0–W4.

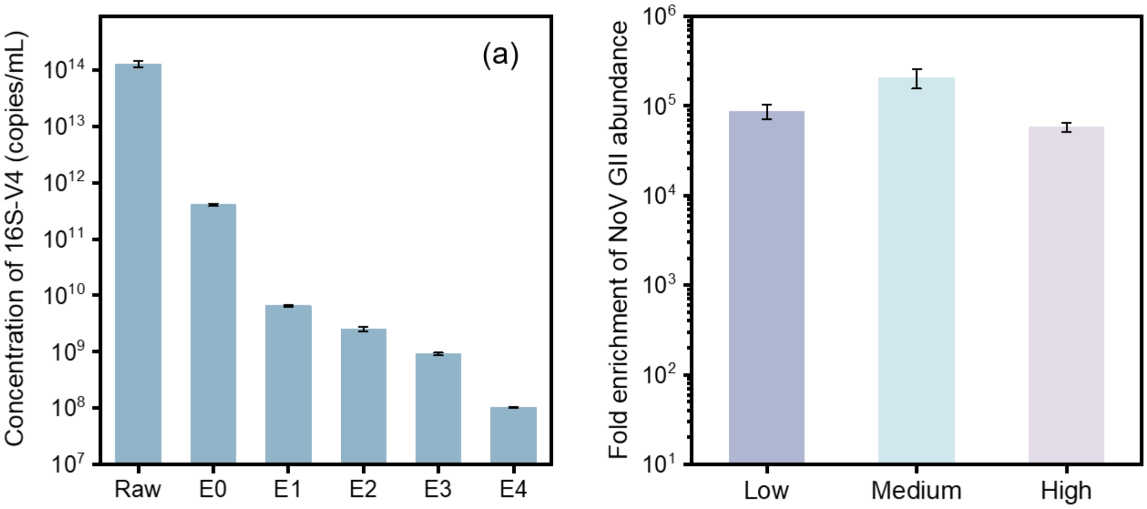

**Figure S5. Evaluation of hybridization capture performance under simulated ideal conditions.** (a) 16S-V4 gene concentrations in Eluate0-Eluate4 (abbreviated as E0–E4); Raw represents the concentration in the original solution. (b) Fold enrichment of NoV GII abundance at three initial abundance levels (low, medium, and high, corresponding to NoV GII fragment molar fractions of $10^{-6}$, $10^{-5}$, and $10^{-4}$, respectively.).

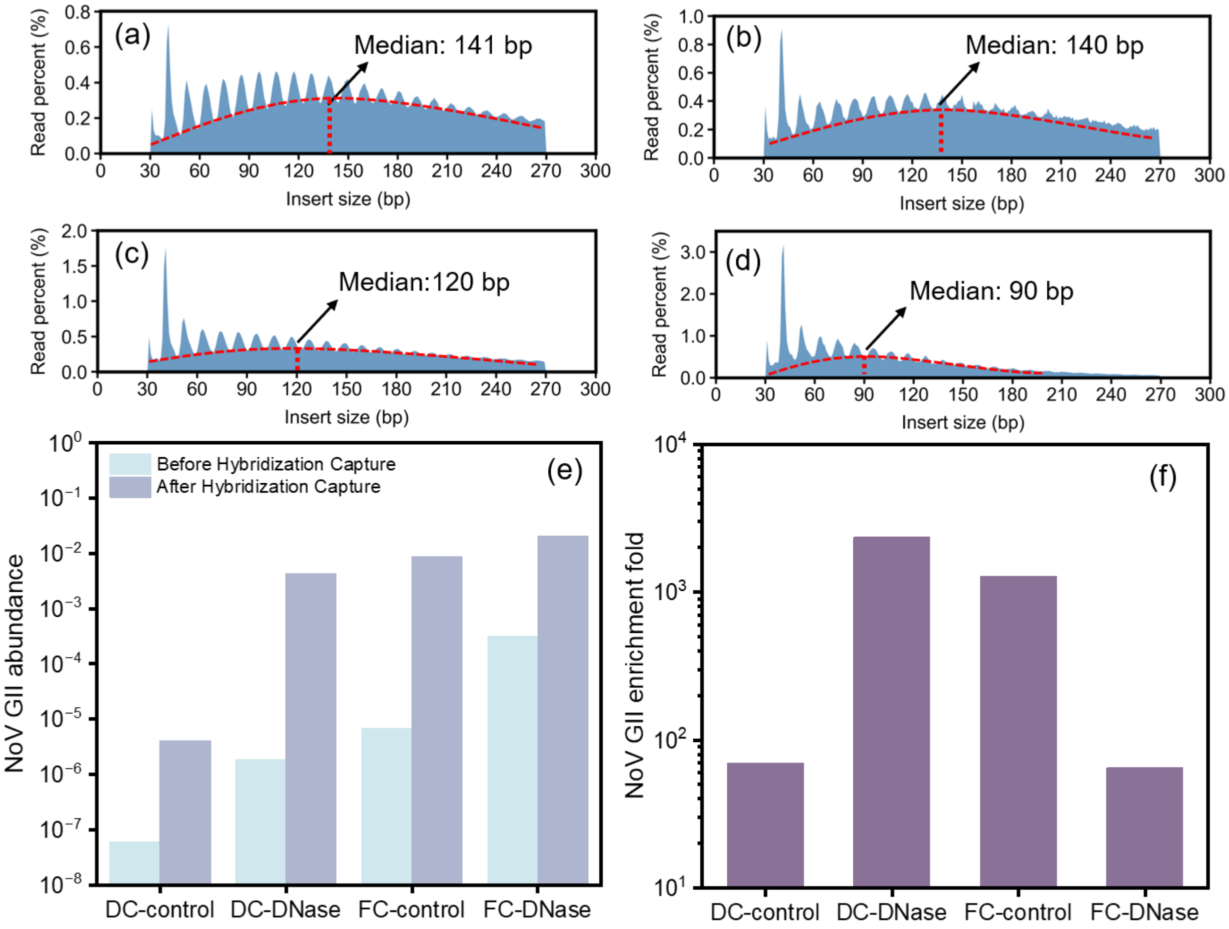

**Figure S6. Negative impact of FC on library quality and hybridization capture efficiency.** (a) Insert size distribution of DC-Control library. (b) Insert size distribution of DC-DNase library. (c) Insert size distribution of FC-Control library. (d) Insert size distribution of FC-DNase library. (e) NoV GII abundance before and after hybridization capture under DC and FC (with or without DNase treatment). (f) Fold enrichment of NoV GII by hybridization capture under DC and FC (with or without DNase treatment). Median indicates the median insert size.

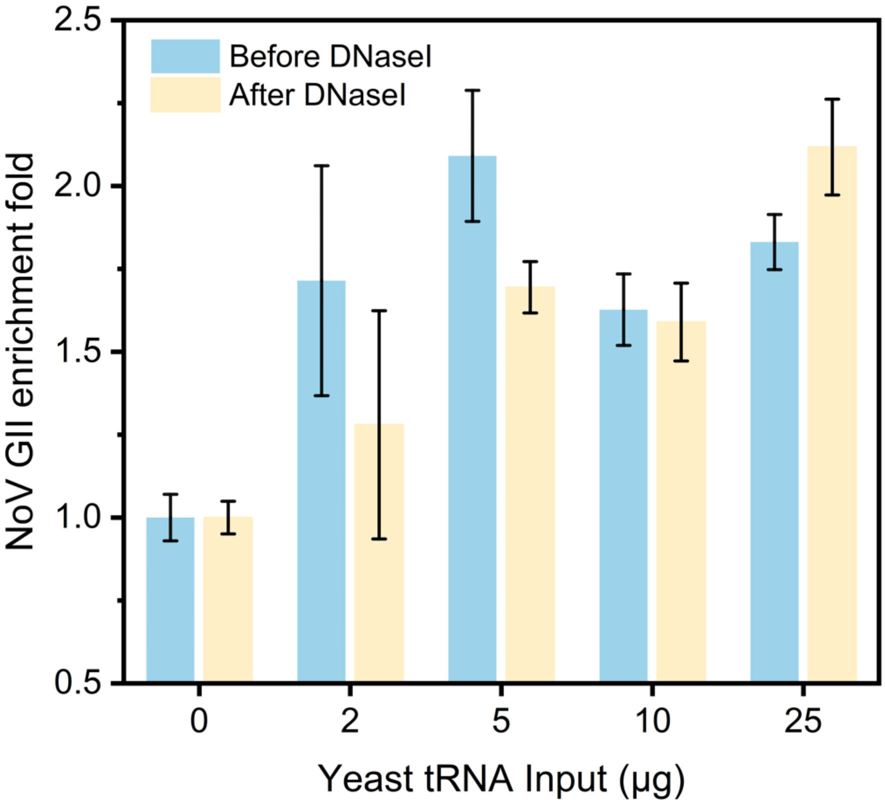

**Figure S7. Fold enrichment of NoV GII concentration with varying yeast tRNA spiking amounts using the Qiagen RNeasy PowerMicrobiome Kit.**

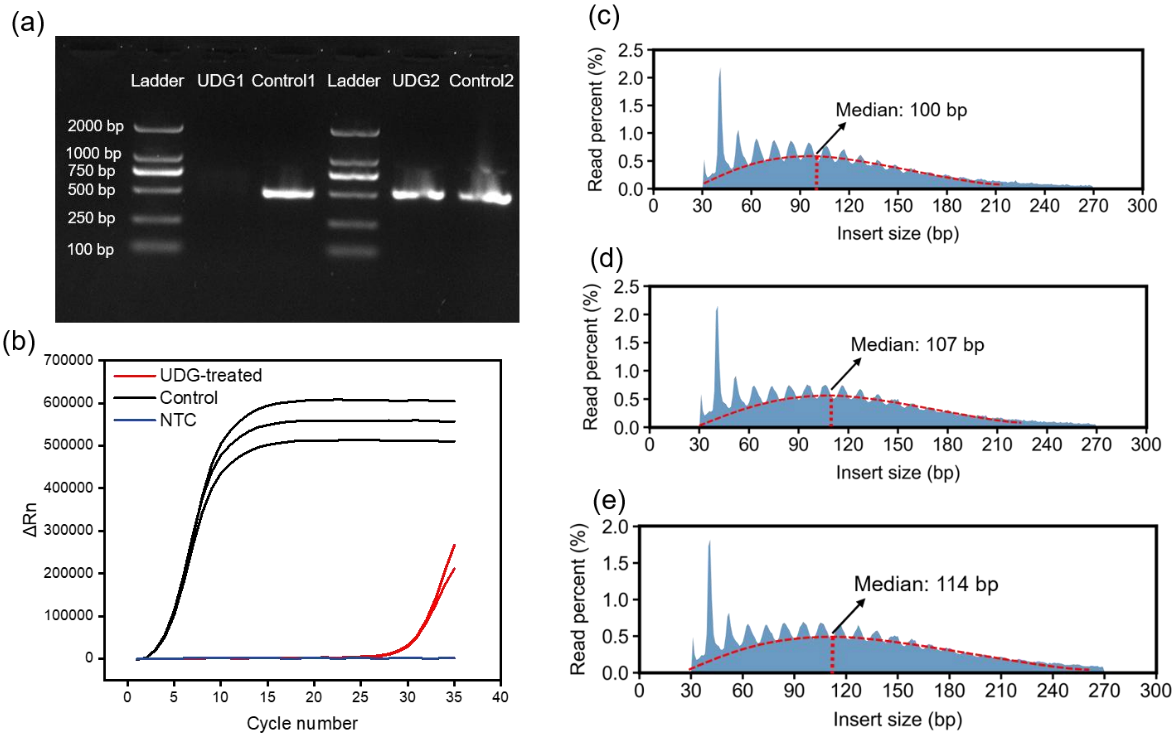

**Figure S8. Validation of UDG-mediated removal of dU-template.** (a) Agarose gel electrophoresis analysis. UDG1: dU-template treated with UDG; Control1: dU-template without UDG treatment; UDG2: normal template (dNTPs, no dUTP) treated with UDG; Control2: normal template without UDG treatment. (b) Amplification curves with and without UDG treatment as determined by qPCR targeting PhiX174 fragments. (c) Insert size distribution of the Control group library. (d) Insert size distribution of the dU group library. (e) Insert size distribution of the dU+tRNA group library. Median indicates the median insert size.

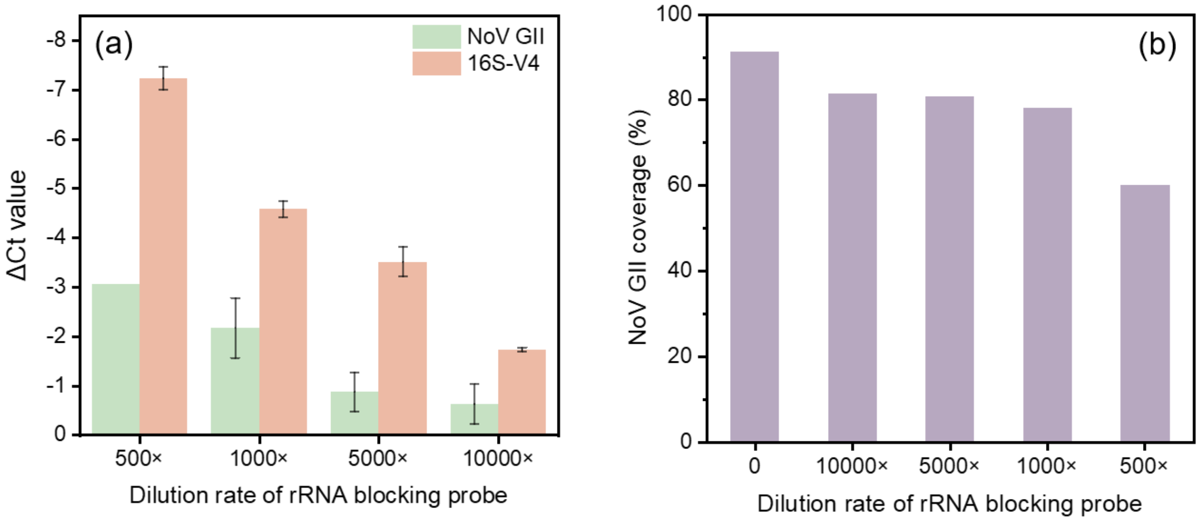

**Figure S9. Impact of rRNA blocking probe concentration on target fragment detection efficiency.** (a) ΔCt values of NoV GII and 16S-V4 genes across different rRNA blocking probe concentrations. (b) NoV GII coverage across different rRNA blocking probe concentrations.

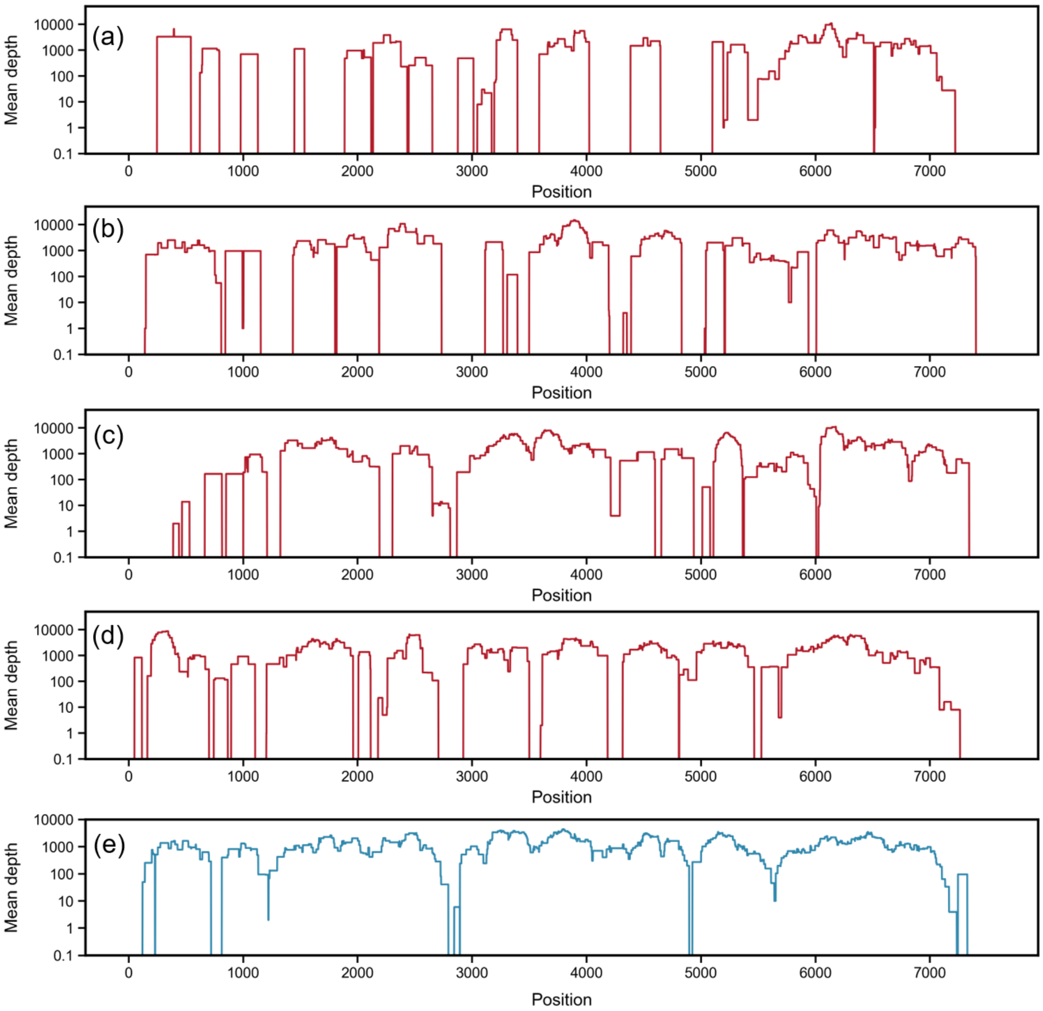

**Figure S10. Genome-wide sequencing depth distribution of NoV GII under different rRNA blocking probe concentrations.** (a) 500× rRNA blocking probes, (b) 1000× rRNA blocking probes, (c) 5000× rRNA blocking probes, (d) 10000× rRNA blocking probes, (e) without rRNA blocking probes.

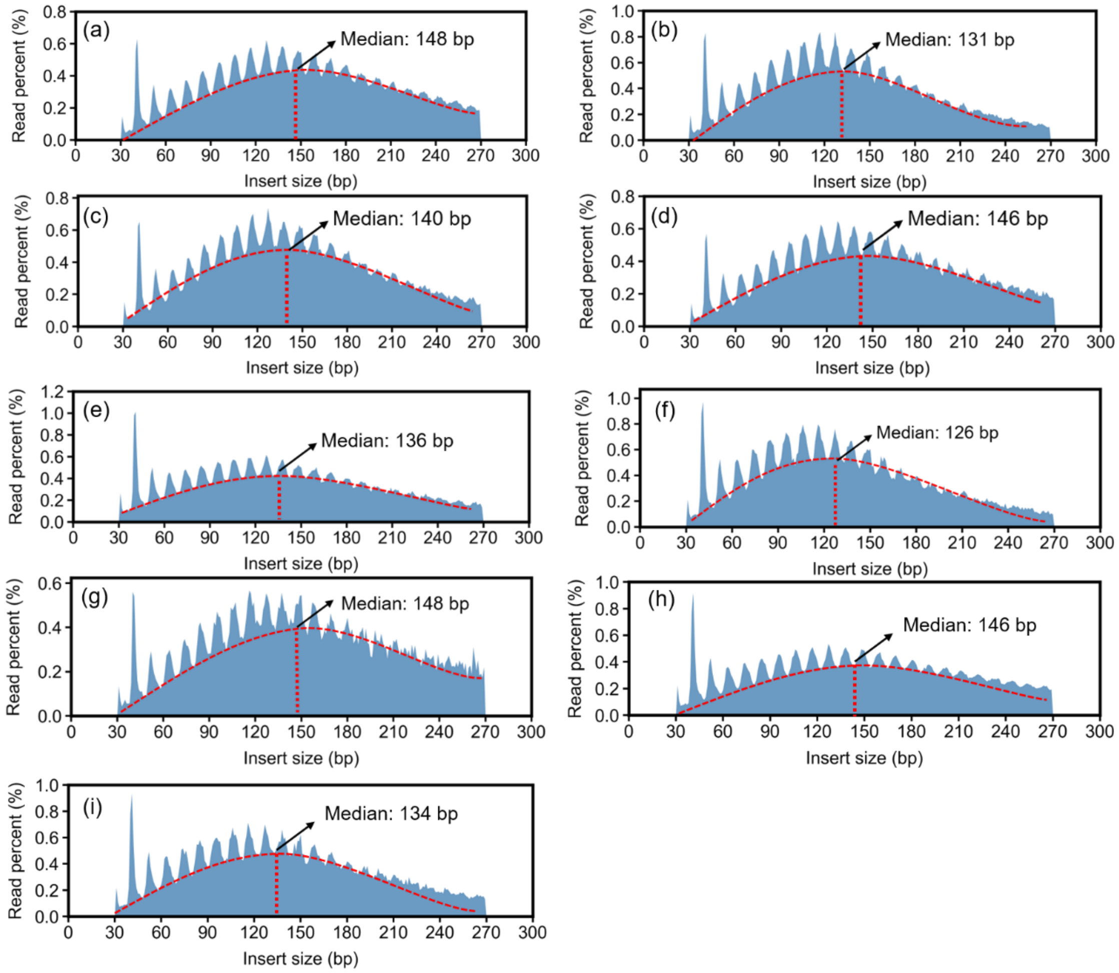

**Figure S11. Insert size distributions of libraries from nine wastewater samples** (Median indicates the median insert size). (a) W1, (b) W2, (c) W3, (d) W4, (e) W5, (f) W6, (g) W7, (h) W8, (i) W9.

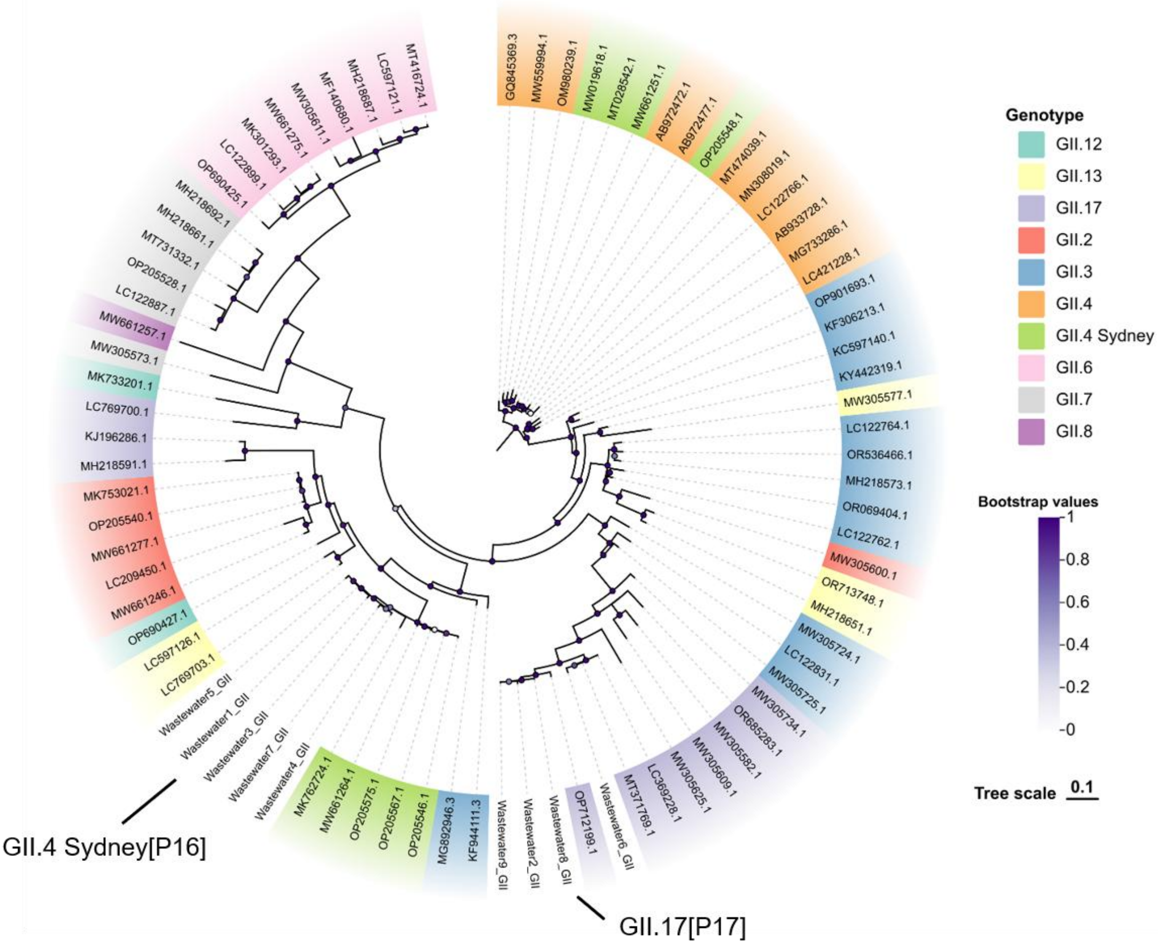

**Figure S12. Phylogenetic tree of NoV GII from wastewater samples** (major genotypes identified as GII.4 Sydney[P16] and GII.17[P17]; samples with coverage >70% were included).

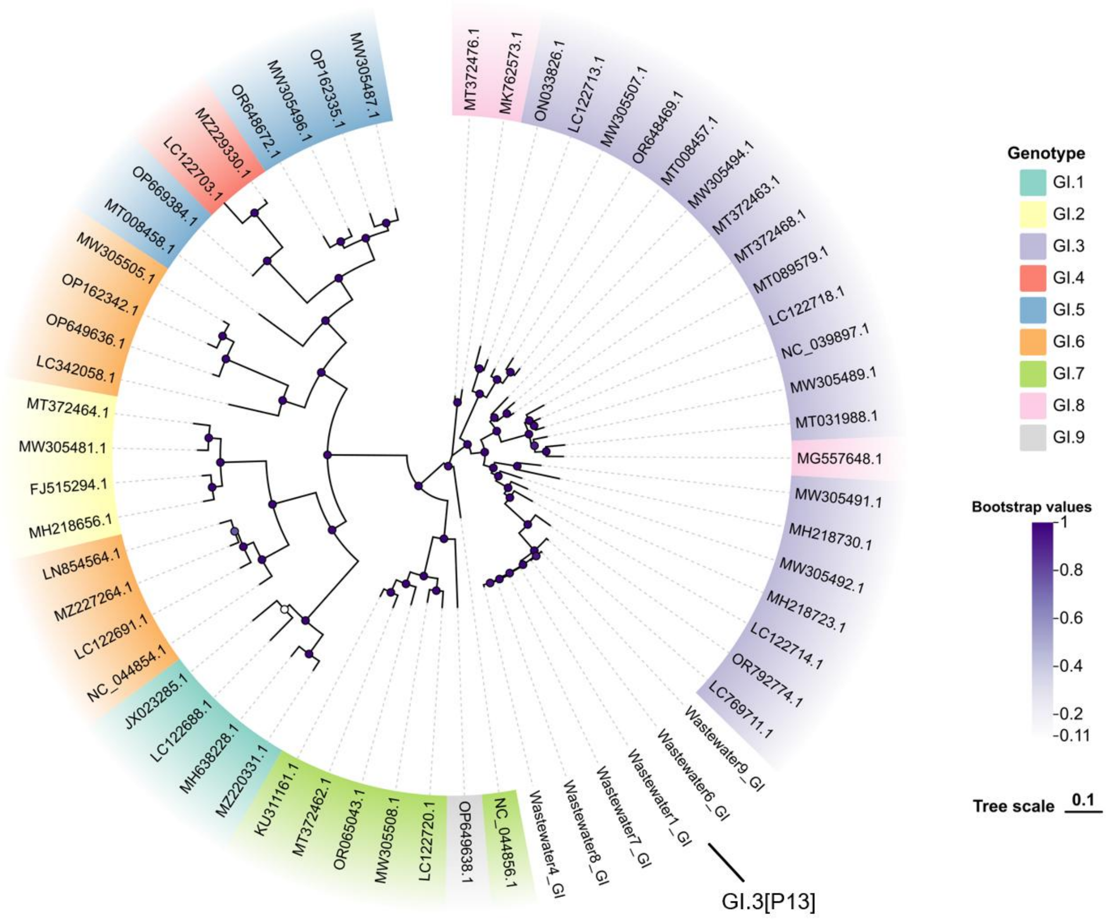

**Figure S13. Phylogenetic tree of NoV GI from wastewater samples** (major genotype identified as GI.3[P13]; samples with coverage >70% were included).

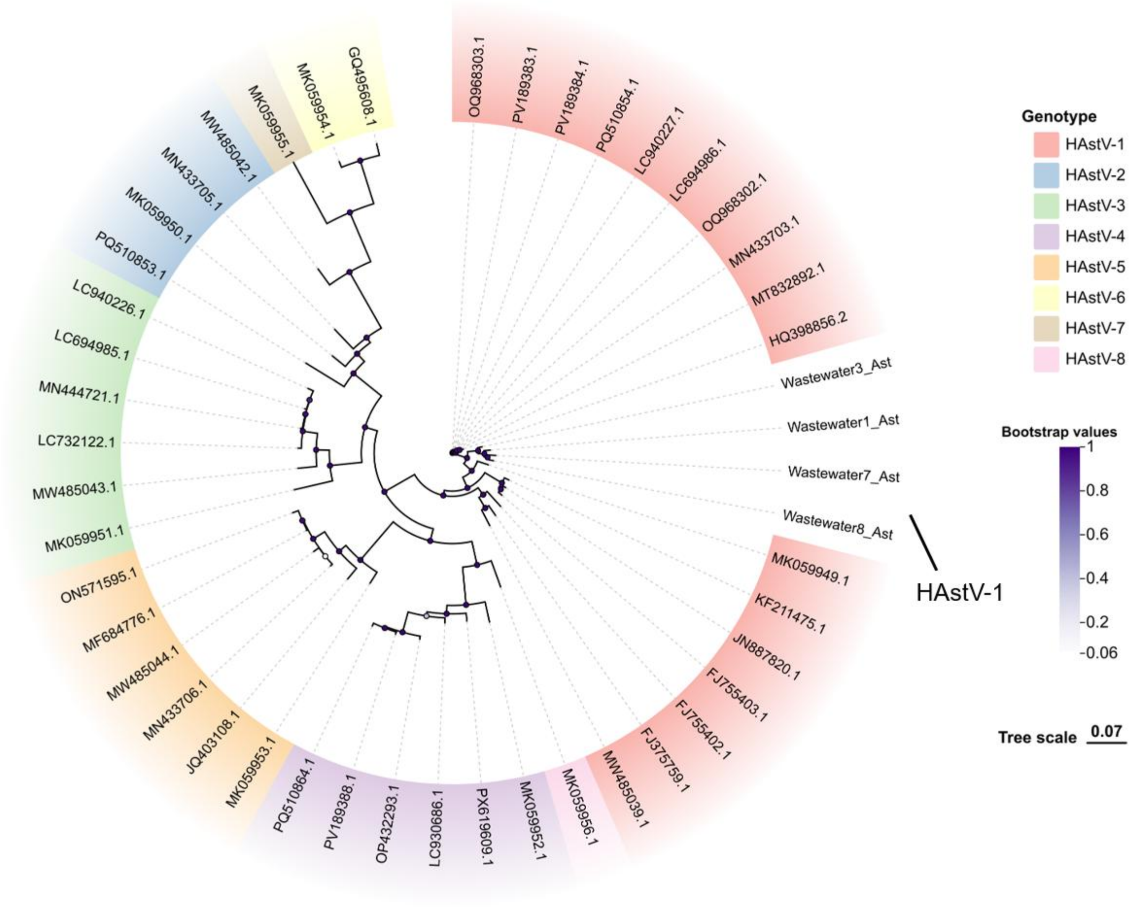

**Figure S14. Phylogenetic tree of AstV from wastewater samples** (major genotype identified as HAstV-1; samples with coverage >70% were included).

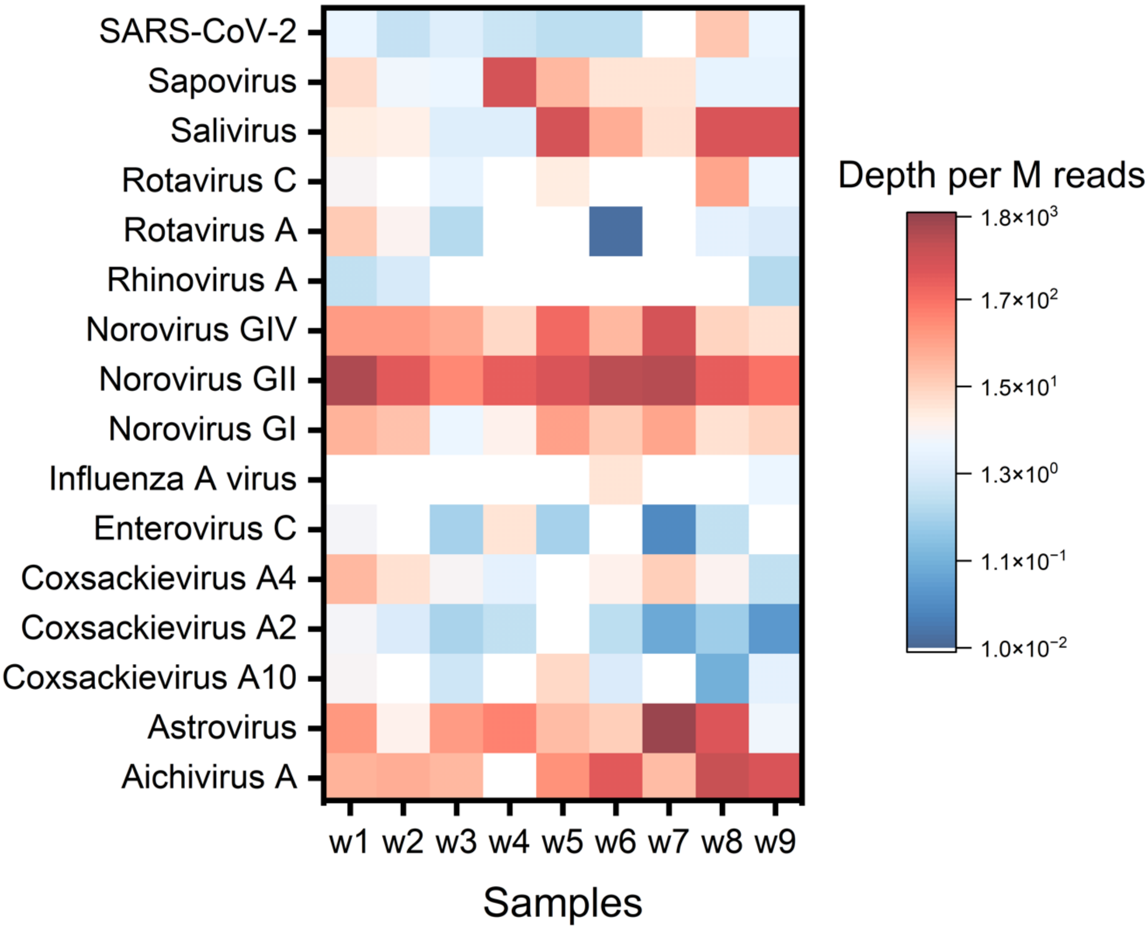

**Figure S15. Mean depth (depth per M reads) of multiple human viruses in wastewater samples.** Values below 0.01 are not displayed.

### Table

**Table S1 Nucleic acid metrics obtained by DC and FC**

| Method | Fold enrichment | dsDNA concentration (ng/μL) | RNA concentration (ng/μL) | NoV GII concentration (copies/μL) | NoV GII abundance |
|---|---|---|---|---|---|
| DC | 200 | 97.3 | 246.0 | 4911 | $8.50 \times 10^{-8}$ |
| FC | 2000 | 4.2 | 0.89 | 5179 | $2.47 \times 10^{-5}$ |

**Table S2 dscDNA metrics obtained by DC and FC** (Control: without DNase I; DNase: with DNase I)

| Method | dscDNA concentration (ng/μL) | NoV GII concentration (copies/μL) | NoV GII abundance |
|---|---|---|---|
| DC-Control | 12.3 | 2694 | $9.28 \times 10^{-7}$ |
| DC-DNase | 4.4 | 2930 | $2.82 \times 10^{-6}$ |
| FC- Control | 0.4 | 6700 | $7.10 \times 10^{-5}$ |
| FC- DNase | <0.1 | 3500 | $1.48 \times 10^{-4}$ |

**Table S3 Comparison of sequencing coverage across different viruses**

| Genome type | Virus | DC-Control | DC-DNase | FC-Control | FC-DNase |
|---|---|---|---|---|---|
| RNA | Norovirus GII | 27.82 | 47.84 | 98.33 | 99.33 |
| | Astrovirus | 1.83 | 10.38 | 94.13 | 96.74 |
| | Aichivirus A | 7.31 | 39.06 | 86.2 | 93.53 |
| | SARS-CoV-2 | 0.48 | ND | 47.86 | 56.68 |
| | Salivirus | ND | ND | 22.71 | 33.42 |
| | Norovirus GI | 3.84 | 7.45 | 52.96 | 93.66 |
| DNA | BK polyomavirus | 85.31 | ND | 98.41 | ND |
| | JC polyomavirus | 95.96 | ND | 96.67 | ND |
| | Human adenovirus type 7 | 58.04 | ND | 63.66 | ND |

*ND: Not detected

**Table S4 Comparison of sequencing mean depth (depth per M reads) across different viruses**

| Genome type | Virus | DC-Control | DC-DNase | FC-Control | FC-DNase |
|---|---|---|---|---|---|
| RNA | Norovirus GII | 0.11 | 1.01 | 9.02 | 47.90 |
| | Astrovirus | 0.01 | 0.15 | 7.27 | 37.94 |
| | Aichivirus A | 0.04 | 0.64 | 1.82 | 10.51 |
| | SARS-CoV-2 | 0.00 | ND | 0.36 | 3.02 |
| | Salivirus | ND | ND | 0.11 | 0.68 |
| | Norovirus GI | 0.01 | 0.01 | 0.26 | 1.93 |
| DNA | BK polyomavirus | 0.93 | ND | 7.30 | ND |
| | JC polyomavirus | 4.17 | ND | 61.51 | ND |
| | Human adenovirus type 7 | 0.82 | ND | 1.19 | ND |

*ND: Not detected

**Table S5 Virus and nucleic acid concentrations obtained by different pretreatment methods**

| Method | WWTP | Qubit dsDNA (ng/μL) | Qubit RNA (ng/μL) | SC2 (copies/mL) | NoV GII (copies/mL) | INF (copies/mL) | EV (copies/mL) | AstV (copies/mL) | RotV (copies/mL) | AdeV (copies/mL) | 16S-V4 (copies/mL) |
|---|---|---|---|---|---|---|---|---|---|---|---|
| DC | 1 | 112.8 | 132.8 | 2.8E+03 | 3.4E+06 | 5.2E+02 | 1.4E+04 | 1.2E+07 | 5.6E+03 | 2.4E+06 | 4.4E+13 |
| LSC | 1 | 67.8 | 78.8 | 2.3E+03 | 2.1E+06 | ND | 1.0E+04 | 8.4E+06 | 7.8E+03 | 1.8E+06 | 1.0E+13 |
| HSC | 1 | 21.6 | 20.8 | 3.8E+03 | 2.3E+06 | ND | 2.1E+04 | 1.1E+07 | 1.2E+04 | 1.9E+06 | 1.9E+12 |
| FC | 1 | 4.8 | ND | 1.4E+03 | 1.2E+06 | ND | 1.2E+04 | 7.1E+06 | 5.6E+03 | 1.4E+06 | 8.6E+10 |
| DC | 2 | 220 | 190.4 | 1.3E+03 | 3.1E+06 | ND | 2.6E+04 | 8.7E+06 | 4.6E+03 | 1.5E+06 | 7.7E+13 |
| LSC | 2 | 34 | 125.6 | 9.5E+02 | 2.1E+06 | ND | 7.8E+03 | 6.0E+06 | 1.9E+04 | 1.4E+06 | 1.7E+13 |
| HSC | 2 | 24.8 | 27 | 2.9E+03 | 1.6E+06 | ND | 6.2E+03 | 8.7E+06 | 7.5E+03 | 2.0E+06 | 1.3E+12 |
| FC | 2 | 4.6 | ND | 2.6E+03 | 1.4E+06 | ND | 1.1E+04 | 1.4E+07 | 6.3E+03 | 2.6E+06 | 1.2E+11 |
| DC | 3 | 314 | 143.2 | ND | 1.5E+06 | 3.9E+01 | 5.7E+03 | 4.3E+06 | 4.5E+03 | 1.3E+06 | 6.4E+13 |
| LSC | 3 | 116 | 56 | ND | 1.1E+06 | ND | 8.9E+03 | 8.1E+06 | 6.6E+03 | 1.8E+06 | 1.1E+13 |
| HSC | 3 | 50.8 | 37.6 | 1.9E+02 | 1.4E+06 | ND | 1.5E+04 | 1.3E+07 | 1.0E+04 | 2.7E+06 | 8.2E+12 |
| FC | 3 | 6.14 | ND | 5.5E+02 | 1.0E+06 | 1.2E+02 | 2.2E+04 | 1.5E+07 | 1.3E+04 | 3.8E+06 | 2.7E+11 |
| DC | 4 | 496 | 137.6 | 6.9E+02 | 1.1E+06 | 5.0E+04 | 3.9E+03 | 1.2E+06 | 4.7E+03 | 1.7E+05 | 4.5E+14 |
| LSC | 4 | 214 | 129.2 | ND | 8.3E+05 | 9.4E+03 | 7.8E+03 | 7.2E+05 | 2.9E+03 | 4.6E+05 | 4.7E+13 |
| HSC | 4 | 48 | 38.4 | 1.9E+01 | 7.7E+05 | 3.0E+03 | 1.4E+04 | 7.4E+05 | 6.7E+03 | 5.7E+05 | 1.1E+13 |
| FC | 4 | 7.66 | ND | ND | 1.6E+05 | ND | 9.3E+03 | 1.6E+04 | 1.6E+03 | 1.1E+05 | 2.9E+10 |

*ND: Not detected

**Table S6 Concentration and recovery rate of indicator viruses obtained by different pretreatment methods**

| Method | WWTP | PMMoV after enrichment (copies/mL) | CGMMV after enrichment (copies/mL) | PMMoV before enrichment (copies/mL) | CGMMV before enrichment (copies/mL) | PMMoV recovery rate (%) | CGMMV recovery rate (%) |
| --- | --- | --- | --- | --- | --- | --- | --- |
| DC | 1 | 2.8E+08 | 3.6E+09 | 2.2E+06 | 6.0E+07 | 31.8 | 14.9 |
| LSC | 1 | 2.5E+08 | 3.1E+09 | 1.3E+06 | 4.2E+07 | 46.5 | 18.4 |
| HSC | 1 | 3.0E+08 | 3.4E+09 | 1.2E+06 | 3.7E+07 | 32.7 | 11.6 |
| FC | 1 | 3.6E+08 | 3.0E+09 | 7.4E+05 | 1.7E+07 | 24.5 | 8.6 |
| DC | 2 | 2.3E+08 | 2.8E+09 | 4.2E+06 | 4.6E+07 | 13.6 | 15.1 |
| LSC | 2 | 2.2E+08 | 2.0E+09 | 1.4E+06 | 3.2E+07 | 38.7 | 15.4 |
| HSC | 2 | 4.0E+08 | 2.9E+09 | 1.6E+06 | 3.5E+07 | 31.4 | 10.3 |
| FC | 2 | 5.8E+08 | 2.6E+09 | 8.2E+05 | 1.4E+07 | 35.5 | 9.4 |
| DC | 3 | 3.1E+08 | 2.4E+09 | 1.2E+06 | 1.5E+07 | 67.0 | 40.8 |
| LSC | 3 | 1.9E+08 | 1.4E+09 | 7.1E+05 | 8.3E+06 | 65.2 | 43.2 |
| HSC | 3 | 3.2E+08 | 2.1E+09 | 6.2E+05 | 5.5E+06 | 65.4 | 48.4 |
| FC | 3 | 2.8E+08 | 1.4E+09 | 4.7E+05 | 3.4E+06 | 29.7 | 20.3 |
| DC | 4 | 4.4E+08 | 2.9E+09 | 2.1E+06 | 2.3E+07 | 41.6 | 31.0 |
| LSC | 4 | 2.7E+08 | 2.1E+09 | 9.1E+05 | 1.3E+07 | 59.4 | 41.8 |
| HSC | 4 | 4.6E+08 | 3.1E+09 | 4.8E+05 | 6.7E+06 | 94.8 | 57.9 |
| FC | 4 | 1.9E+08 | 1.2E+09 | 1.6E+05 | 1.5E+06 | 49.0 | 38.5 |

**Table S7 Normalized abundance of multiple viruses across different pretreatment methods**

| Virus | DC | LSC | HSC | FC |
| --- | --- | --- | --- | --- |
| SC2 | 1 | 3.3 | 82.1 | 1597.2 |
| NoV GII | 1 | 1.3 | 3.8 | 481.2 |
| EV | 1 | 1.9 | 7.1 | 1288.2 |
| AstV | 1 | 2.3 | 8.1 | 1634.5 |
| RotV | 1 | 4.2 | 11.2 | 1560.1 |
| AdeV | 1 | 3.7 | 9.7 | 119.0 |

**Table S8 Proportions of PhiX174 and Yeast in the final library**

| Group | PhiX174 alignment rate (%) | Yeast tRNA alignment rate (%) |
| --- | --- | --- |
| dU+tRNA | 0.05 | 0.00 |
| dU | 0.13 | 0.00 |
| Control | 0.44 | 0.00 |
| 500× blocking probes | 0.14 | 0.00 |
| 1000× blocking probes | 0.13 | 0.00 |
| 5000× blocking probes | 0.00 | 0.00 |
| 10000× blocking probes | 0.17 | 0.00 |
| W1 | 0.04 | 0.00 |
| W2 | 0.16 | 0.00 |
| W3 | 0.14 | 0.00 |
| W4 | 0.09 | 0.00 |
| W5 | 0.32 | 0.00 |
| W6 | 0.18 | 0.00 |
| W7 | 0.27 | 0.00 |
| W8 | 0.01 | 0.00 |
| W9 | 0.01 | 0.00 |

**Table S9 Proportions of rRNA in different groups**

| Group | SSU alignment rate (%) | LSU alignment rate (%) |
| --- | --- | --- |
| dU+tRNA | 32.06 | 28.33 |
| dU | 26.92 | 30.78 |
| Control | 25.94 | 29.89 |
| 500× blocking probes | 2.04 | 5.17 |
| 1000× blocking probes | 4.36 | 14.51 |
| 5000× blocking probes | 8.33 | 20.93 |
| 10000× blocking probes | 18.88 | 23.99 |

**Table S10 Concentration of NoV GII and recovery rate of indicator viruses in different wastewater samples**

| Samples | NoV GII concentration (copies/mL) | PMMoV recovery rate (%) | CGMMV recovery rate (%) |
| --- | --- | --- | --- |
| DC | 4.9E+06 | 36.82 | 35.96 |
| FC | 5.2E+06 | 33.80 | 25.45 |
| dU and blocking probes group | 7.8E+05 | 12.03 | 19.36 |
| W1 | 8.0E+06 | 22.79 | 17.73 |
| W2 | 6.4E+05 | 36.90 | 40.59 |
| W3 | 1.3E+06 | 22.11 | 22.90 |
| W4 | 2.7E+06 | 34.37 | 52.72 |
| W5 | 1.4E+06 | 31.42 | 38.71 |
| W6 | 2.1E+05 | 22.31 | 25.73 |
| W7 | 7.6E+05 | 21.14 | 21.66 |
| W8 | 1.1E+06 | 42.10 | 37.17 |
| W9 | 5.2E+05 | 29.48 | 20.33 |

*The data for the four pretreatment methods are summarized in **Table S6**. Since the dU optimization and rRNA-blocking probe groups were tested on the same wastewater sample, they are collectively referred to as the “dU and blocking probes group”.

**Table S11 Proportion of targeted viral reads in wastewater samples**

| Sample | Targeted viral ratio (%) |
| --- | --- |
| W1 | 6.92 |
| W2 | 2.77 |
| W3 | 1.11 |
| W4 | 3.57 |
| W5 | 5.58 |
| W6 | 3.84 |
| W7 | 9.80 |
| W8 | 5.65 |
| W9 | 3.00 |

**Table S12 Hybridization capture enrichment fold of viral reads in two representative samples.**

| Sample | Targeted viral ratio (%) (unenriched) | Targeted viral ratio (%) (enriched) | Enrichment fold |
| --- | --- | --- | --- |
| W1 | 0.0026 | 6.92 | 2699 |
| W6 | 0.0012 | 3.84 | 3264 |

**Table S13 Sequencing coverage of multi-viruses in wastewater samples**

| Virus | W1 | W2 | W3 | W4 | W5 | W6 | W7 | W8 | W9 |
|---|---|---|---|---|---|---|---|---|---|
| Norovirus GII | 98.27 | 95.46 | 95.33 | 89.14 | 98.35 | 96.64 | 95.73 | 98.68 | 97.56 |
| Astrovirus | 85.65 | 17.95 | 76.87 | 61.72 | 38.90 | 19.61 | 87.92 | 98.72 | 22.15 |
| Aichivirus A | 73.52 | 64.04 | 81.28 | ND | 87.29 | 92.91 | 18.73 | 99.16 | 98.05 |
| Norovirus GIV | 92.49 | 67.50 | 86.94 | 20.09 | 95.06 | 36.22 | 85.35 | 91.76 | 61.94 |
| Norovirus GI | 84.77 | 66.81 | 44.50 | 34.05 | 92.67 | 76.03 | 69.83 | 77.10 | 75.18 |
| Salivirus | 41.32 | 7.61 | 24.98 | 3.51 | 97.09 | 58.63 | 11.54 | 99.07 | 99.04 |
| Sapovirus | 60.91 | 6.09 | 24.61 | 91.86 | 52.48 | 10.53 | 3.98 | 45.07 | 3.07 |

*ND: Not detected

**Table S14 Sequencing mean depth (depth per M reads) of multi-viruses in different WWTPs**

| Virus | W1 | W2 | W3 | W4 | W5 | W6 | W7 | W8 | W9 |
|---|---|---|---|---|---|---|---|---|---|
| Norovirus GII | 1217.69 | 356.24 | 96.40 | 318.33 | 436.50 | 883.17 | 1005.49 | 287.32 | 162.28 |
| Astrovirus | 68.54 | 5.69 | 61.84 | 118.74 | 26.66 | 15.97 | 1582.92 | 382.11 | 3.41 |
| Aichivirus A | 31.98 | 40.20 | 28.31 | ND | 76.94 | 321.31 | 26.50 | 751.18 | 424.00 |
| Norovirus GIV | 59.35 | 65.19 | 41.18 | 12.23 | 200.26 | 28.16 | 467.82 | 14.61 | 9.64 |
| Norovirus GI | 34.28 | 24.35 | 2.84 | 5.61 | 52.48 | 17.44 | 50.02 | 9.76 | 14.81 |
| Salivirus | 6.60 | 5.82 | 1.58 | 1.61 | 522.01 | 36.31 | 10.09 | 449.79 | 427.49 |
| Sapovirus | 11.46 | 3.23 | 3.10 | 503.16 | 31.52 | 9.27 | 8.46 | 2.35 | 2.25 |

*ND: Not detected

**Table S15 Primer and probe sequences used in this study**

| Virus | primer/probe | sequence | reference |
| --- | --- | --- | --- |
| SC2 | Primer F | ACAGGTACGTTAATAGTTAATAGCGT | [15] |
| | Primer R | ATATTGCAGCAGTACGCACACA | |
| | Probe P | ACACTAGCCATCCTTACTGCGCTTCG<br>(5’-FAM, 3’-BHQ1) | |
| INF | Primer F | CAAGACCAATCYTGTCACCTCTGAC | [16] |
| | Primer R | GCATTYTGGACAAAVCGTCTACG | |
| | Probe P | TGCAGTCCTCGCTCACTGGGCACG<br>(5’-VIC，3’-BHQ1) | |
| NoV_GII | Primer F | CARGARBCNATGTTYAGRTGGATGAG | [17] |
| | Primer R | TCGACGCCATCTTCATTCACA | |
| | Probe P | TGGGAGGGCGATCGCAATCT<br>(5’-ROX, 3’-BHQ2) | |
| EV | Primer F1 | GGTGYGAAGAGYCTATTGAGCT | self-designed |
| | Primer F2 | GGTGYGAAGAGYCTATTGAGCTA | |
| | Primer R | CCAAAGTAGTCGGTTCCGC | |
| | Probe P | CTCCGGCCCCTGAATGCGG<br>(5’-FAM, 3’-BHQ1) | |
| RotV | Primer F | ACCATCTWCACRTRACCCTCTATGAG | [18] |
| | Primer R | GGTCACATAACGCCCCTATAGC | |
| | Probe P | AGTTAAAAGCTAACACTGTCAAA<br>(5’-VIC, 3’-BHQ1) | |
| AstV | Primer F | TCTYATAGACCGYATTATTGG | [19] |
| | Primer R | TCAAATTCTACATCATCACCAA | |
| | Probe P | CCCCADCCATCATCATCTTCATCA<br>(5’-FAM, 3’-BHQ1) | |
| AdeV | Primer F | AACTTTCTCTCTTAATAGACGCC | [20] |
| | Primer R | AGGGGGCTAGAAAACAAAA | |
| | Probe P | CTGACACGGGCACTCTTCGC<br>(5’-FAM, 3’-BHQ1) | |
| PMMoV | Primer F | GAGTGGTTTGACCTTAACGTTTGA | [21] |
| | Primer R | TTGTCGGTTGCAATGCAAGT | |
| | Probe P | FAM-CCTACCGAAGCAAATG-MGB<br>(5’-FAM, 3’-BHQ1) | |
| CGMMV | Primer F | GCATAGTGCTTTCCCGTTCAC | [22] |
| | Primer R | TGCAGAATTACTGCCCATAGAAAC | |
| | Probe P | CGGTTTGCTCATTGGTTTGCGGA<br>(5’-ROX, 3’-BHQ2) | |
| PhiX174 | Primer F | CCTTGCGCAGCTCGAGAA | [23] |
| | Primer R | ATCCAACGCGTCAGTTTTTGA | |
| 16S-V4 | Primer F | GTGCCAGCMGCCGCGGTAA | [24] |

| | |
| --- | --- |
| Primer R | GGACTACHVGGGTWTCTAAT |

**Table S16 References of abundance data for selected viruses in wastewater**

| Virus | Concentration (copies/L) | Country | Year | Reference |
| --- | --- | --- | --- | --- |
| NoV GII | 316228 | Sweden | 2005~2007 | [25] |
| NoV GII | 74131 | Ireland | 2011 | [26] |
| NoV GII | 3162278 | USA | 2018/2019 | [27] |
| NoV GII | 2511886 | Brazil | 2013~2014 | [28] |
| NoV GII | 3631000 | England | 2012~2015 | [29] |
| NoV GII | 33400000 | Italy | 2004~2006 | [30] |
| NoV GII | 2100000 | Norway | 2011~2012 | [31] |
| NoV GII | 6309573 | China | 2013~2018 | [32] |
| NoV GII | 398107 | Brazil | 2015~2016 | [33] |
| NoV GII | 2300000 | Finland | 2010~2012 | [34] |
| NoV GII | 501187 | Spain | 2019 | [35] |
| NoV GII | 501187 | France | 2014 | [36] |
| NoV GII | 130000 | Italy | 2017~2018 | [37] |
| NoV GII | 29400 | USA | 2017~2018 | [38] |
| NoV GII | 158489 | New Zealand | 2003~2004 | [39] |
| NoV GII | 373500 | Spain | | [40] |
| NoV GII | 28184 | USA | 2014~2015 | [41] |
| NoV GII | 100000 | New Zealand | | [42] |
| NoV GII | 79432823 | Swedon | | [43] |
| NoV GII | 1000000 | New Zealand | 2012~2013 | [44] |
| RotV | 10000 | Singapore | 2011~2012 | [45] |
| RotV | 125892541 | Brazil | 2015~2016 | [46] |
| RotV | 1200000 | Italy | 2017~2018 | [37] |
| RotV | 2399 | USA | 2014~2015 | [41] |
| RotV | 5800000000 | Tunisia | 2016~2017 | [47] |
| RotV | 33000 | New Zealand | | [42] |
| RotV | 440000 | France | 2013~2015 | [48] |
| RotV | 131000 | USA | 2015~2016 | |
| RotV | 27100 | Kenya | 2015 | [49] |
| RotV | 148000 | USA | 2015~2016 | |
| RotV | 6250000 | Tunisia | | [50] |
| RotV | 11000000 | Egypt | | [51] |
| RotV | 3500 | China | | [52] |
| RotV | 50000 | Argentina | 2009~2011 | [53] |
| RotV | 1000000 | Brazil | | [54] |
| RotV | 10000000 | Japan | 2014~2016 | [55] |
| RotV | 933254 | Spain | 2017~2018 | [56] |
| RotV | 10000 | Uruguay | 2011~2013 | [57] |
| RotV | 50119 | New Zealand | 2012~2013 | [44] |
| RotV | 1810 | Uganda | 2016 | [58] |

| | | | | |
|---|---|---|---|---|
| RotV | 1000000 | Bolivia | 2012 | [59] |
| RotV | 500 | Japan | | [60] |
| RotV | 316228 | France | 2014 | [36] |
| AdeV | 501 | USA | 2018/2020 | [27] |
| AdeV | 1000000 | USA | 2017~2018 | [38] |
| AdeV | 5100000 | Norway | 2011~2012 | [31] |
| AdeV | 6900000 | Norway | 2011~2012 | |
| AdeV | 980000 | Finland | 2010~2012 | [34] |
| AdeV | 1905461 | New Zealand | 2003~2004 | [61] |
| AdeV | 31623 | England | - | [62] |
| AdeV | 602559586 | Italy | 2016/2017 | [63] |
| AdeV | 1995262 | Brazil | 2015~2016 | [46] |
| AdeV | 545000 | Australia | 2016/2017 | [64] |
| AdeV | 2100000 | Sweden | 2015 | [65] |
| AdeV | 512861 | USA | 2018 | [66] |
| AdeV | 5400000 | Italy | 2017~2018 | [37] |
| AdeV | 518416 | Switzerland | 2010~2011 | [67] |
| AdeV | 3162278 | USA | 2008 | [39] |
| AdeV | 131826 | Spain | | [40] |
| AdeV | 158489 | New Zealand | 2003~2004 | [68] |
| AdeV | 50119 | England | | [69] |
| AdeV | 7943 | Austria | 2013 | [70] |
| AdeV | 5000 | Germany | | [71] |
| AdeV | 237137 | USA | 2014~2015 | [41] |
| AdeV | 29512 | England | 2013~2014 | [72] |
| AdeV | 2500 | Italy | 2007~2008 | [73] |
| AdeV | 616595002 | Italy | 2007~2010 | [74] |
| AdeV | 1995262 | Egypt | | [75] |
| AdeV | 170000 | New Zealand | | [42] |
| AdeV | 25000000 | Brazil | 2018 | [76] |
| AdeV | 123027 | China | 2018 | [77] |
| AdeV | 11220185 | Swedon | | [43] |
| AdeV | 10000 | Uruguay | 2011~2013 | [57] |
| AdeV | 2970000 | Brazil | 2009~2010 | [78] |
| AdeV | 501187 | New Zealand | 2012~2013 | [44] |
| AdeV | 3311311 | Australia | 2014~2015 | [79] |
| AdeV | 2200000 | Japan | 2007~2008 | [80] |
| AdeV | 13700000 | Australia | | [81] |
| AdeV | 11700000 | Uganda | 2016 | [58] |
| AdeV | 33000000000 | Italy | | [82] |
| AdeV | 100000 | Singapore | 2011~2012 | [45] |
| EV | 50119 | France | 2014 | [36] |
| EV | 199526 | New Zealand | 2003~2004 | [61] |
| EV | 316228 | Singapore | 2011~2012 | [45] |

| | | | | |
|---|---|---|---|---|
| EV | 85114 | USA | 2014~2015 | [41] |
| EV | 39811 | New Zealand | | [42] |
| EV | 3720000 | USA | 2015~2016 | |
| EV | 11800 | Kenya | 2015 | [49] |
| EV | 6180 | USA | 2015~2016 | |
| EV | 3100 | China | | [52] |
| EV | 1000000 | China | 2018 | [77] |
| EV | 28183829 | Swedon | | [43] |
| EV | 1790000 | Australia | | [81] |
| EV | 39100000 | Uganda | 2016 | [58] |
| EV | 2600 | Japan | | [60] |
| AstV | 1360000 | USA | 2017~2018 | [38] |
| AstV | 1000000 | Italy | 2017~2018 | [37] |
| AstV | 2600 | New Zealand | | [42] |
| AstV | 891251 | Swedon | | [43] |
| AstV | 190546 | China | 2018 | [77] |
| AstV | 912011 | Spain | 2017~2018 | [56] |
| AstV | 700000 | Sweden | 2015 | [65] |
| AstV | 10000000 | Uruguay | 2011~2013 | [57] |
| AstV | 1810 | Brazil | 2009~2010 | [78] |
| AstV | 2200000 | New Zealand | 2012~2013 | [44] |
| AstV | 1700000 | Japan | | [60] |
| AstV | 100000 | Singapore | 2011~2012 | [45] |
| SC2 | 30000 | China | 2022 | [83] |
| SC2 | 2100000 | | | |
| SC2 | 16000 | China | 2024 | [84] |
| SC2 | 3400000 | USA | 2022 | [85] |
| SC2 | 269153 | Spain | 2021-2023 | [86] |
| SC2 | 2000 | Germany | 2020 | [87] |
| SC2 | 3000000 | | | |
| SC2 | 1350 | Australia | 2021 | [88] |
| SC2 | 119000 | | | |
| SC2 | 63000 | Italy | 2021 | [89] |
| SC2 | 18500000 | France | 2021 | [90] |
| SC2 | 21000 | Mexico | 2021 | [91] |
| SC2 | 140000000 | | | |
| SC2 | 1700 | Canada | 2020 | [92] |
| SC2 | 380000 | | | |
| SC2 | 310000 | Brazil | 2020 | [93] |
| SC2 | 4800000 | | | |
| SC2 | 750 | United Arab Emirates | 2020 | [94] |
| SC2 | 34000 | | | |
| SC2 | 660 | India | 2020 | [95] |
| SC2 | 24000 | India | | |

| | | | | |
|---|---|---|---|---|
| SC2 | 3100 | England | 2020 | [96] |
| SC2 | 600000 | | | |
| INF | 12589 | Spain | 2021-2023 | [86] |
| INF | 3900 | Italy | 2022 | [97] |
| INF | 44000 | | | |
| INF | 930000 | | | |
| INF | 374 | Germany | 2022 | [98] |
| INF | 2418 | | | |
| INF | 140 | India | 2023 | [99] |
| INF | 2200 | | | |
| INF | 1738 | Australia | 2023 | [100] |
| INF | 407380 | | | |
| INF | 4200 | USA | 2024 | [101] |
| INF | 40706 | | | |
| INF | 980 | Germany | 2022 | [102] |
| INF | 84000 | | | |
| INF | 3600 | | | |
| INF | 300000 | | | |

### References

(1) Langenfeld, K.; Chin, K.; Roy, A.; Wigginton, K.; Duhaime, M. Comparison of Ultrafiltration and Iron Chloride Flocculation in the Preparation of Aquatic Viromes from Contrasting Sample Types. *PeerJ* **2021**, *9*, e11111. https://doi.org/10.7717/peerj.11111.

(2) Jiang, M.; Wang, A. L. W.; Be, N. A.; Mulakken, N.; Nelson, K. L.; Kantor, R. S. Evaluation of the Impact of Concentration and Extraction Methods on the Targeted Sequencing of Human Viruses from Wastewater. *Environ. Sci. Technol.* **2024**, *58* (19), 8239–8250. https://doi.org/10.1021/acs.est.4c00580.

(3) Chen, S. Fastp 1.0: An Ultra-Fast All-Round Tool for FASTQ Data Quality Control and Preprocessing. *iMeta* **2025**, *4* (5), e70078. https://doi.org/10.1002/imt2.70078.

(4) Langmead, B.; Salzberg, S. L. Fast Gapped-Read Alignment with Bowtie 2. *Nat. Methods* **2012**, *9* (4), 357–359. https://doi.org/10.1038/nmeth.1923.

(5) Li, H.; Handsaker, B.; Wysoker, A.; Fennell, T.; Ruan, J.; Homer, N.; Marth, G.; Abecasis, G.; Durbin, R.; 1000 Genome Project Data Processing Subgroup. The Sequence Alignment/Map Format and SAMtools. *Bioinformatics* **2009**, *25* (16), 2078–2079. https://doi.org/10.1093/bioinformatics/btp352.

(6) Fu, L.; Niu, B.; Zhu, Z.; Wu, S.; Li, W. CD-HIT: Accelerated for Clustering the next-Generation Sequencing Data. *Bioinformatics* **2012**, *28* (23), 3150–3152. https://doi.org/10.1093/bioinformatics/bts565.

(7) Wood, D. E.; Lu, J.; Langmead, B. Improved Metagenomic Analysis with Kraken 2. *Genome Biol.* **2019**, *20* (1), 257. https://doi.org/10.1186/s13059-019-1891-0.

(8) Pruesse, E.; Quast, C.; Knittel, K.; Fuchs, B. M.; Ludwig, W.; Peplies, J.; Glöckner, F. O. SILVA: A Comprehensive Online Resource for Quality Checked and Aligned Ribosomal RNA Sequence Data Compatible with ARB. *Nucleic Acids Res.* **2007**, *35* (21), 7188–7196. https://doi.org/10.1093/nar/gkm864.

(9) Lowe, T. M.; Chan, P. P. tRNAscan-SE On-Line: Integrating Search and Context for Analysis of Transfer RNA Genes. *Nucleic Acids Res.* **2016**, *44* (W1), W54–W57. https://doi.org/10.1093/nar/gkw413.

(10) Shen, W.; Sipos, B.; Zhao, L. SeqKit2: A Swiss Army Knife for Sequence and Alignment Processing. *iMeta* **2024**, *3* (3), e191. https://doi.org/10.1002/imt2.191.

(11) Grubaugh, N. D.; Gangavarapu, K.; Quick, J.; Matteson, N. L.; De Jesus, J. G.; Main, B. J.; Tan, A. L.; Paul, L. M.; Brackney, D. E.; Grewal, S.; Gurfield, N.; Van Rompay, K. K. A.; Isern, S.; Michael, S. F.; Coffey, L. L.; Loman, N. J.; Andersen, K. G. An Amplicon-Based Sequencing Framework for Accurately Measuring Intrahost Virus Diversity Using PrimalSeq and iVar. *Genome Biol.* **2019**, *20* (1), 8. https://doi.org/10.1186/s13059-018-1618-7.

(12) Katoh, K.; Standley, D. M. MAFFT Multiple Sequence Alignment Software Version 7: Improvements in Performance and Usability. *Mol. Biol. Evol.* **2013**, *30* (4), 772–780. https://doi.org/10.1093/molbev/mst010.

(13) Price, M. N.; Dehal, P. S.; Arkin, A. P. FastTree 2 – Approximately Maximum-Likelihood Trees for Large Alignments. *PLOS ONE* **2010**, *5* (3), e9490. https://doi.org/10.1371/journal.pone.0009490.

(14) Xie, J.; Chen, Y.; Cai, G.; Cai, R.; Hu, Z.; Wang, H. Tree Visualization By One Table (tvBOT): A Web Application for Visualizing, Modifying and Annotating Phylogenetic

Trees. *Nucleic Acids Res.* **2023**, *51* (W1), W587–W592. https://doi.org/10.1093/nar/gkad359.

(15) Corman, V. M.; Landt, O.; Kaiser, M.; Molenkamp, R.; Meijer, A.; Chu, D. K. W.; Bleicker, T.; Bruenink, S.; Schneider, J.; Schmidt, M. L.; Mulders, D. G. J. C.; Haagmans, B. L.; van der Veer, B.; van den Brink, S.; Wijsman, L.; Goderski, G.; Romette, J.-L.; Ellis, J.; Zambon, M.; Peiris, M.; Goossens, H.; Reusken, C.; Koopmans, M. P. G.; Drosten, C. Detection of 2019 Novel Coronavirus (2019-nCoV) by Real-Time RT-PCR (Publication with Expression of Concern). *Eurosurveillance* **2020**, *25* (3), 23–30. https://doi.org/10.2807/1560-7917.ES.2020.25.3.2000045.

(16) Zheng, X.; Zhao, K.; Xu, X.; Deng, Y.; Leung, K.; Wu, J. T.; Leung, G. M.; Peiris, M.; Poon, L. L. M.; Zhang, T. Development and Application of Influenza Virus Wastewater Surveillance in Hong Kong. *Water Res.* **2023**, *245*, 120594. https://doi.org/10.1016/j.watres.2023.120594.

(17) Kageyama, T.; Kojima, S.; Shinohara, M.; Uchida, K.; Fukushi, S.; Hoshino, F. B.; Takeda, N.; Katayama, K. Broadly Reactive and Highly Sensitive Assay for Norwalk-like Viruses Based on Real-Time Quantitative Reverse Transcription-PCR. *J. Clin. Microbiol.* **2003**, *41* (4), 1548–1557. https://doi.org/10.1128/JCM.41.4.1548-1557.2003.

(18) Liu, J.; Gratz, J.; Amour, C.; Kibiki, G.; Becker, S.; Janaki, L.; Verweij, J. J.; Taniuchi, M.; Sobuz, S. U.; Haque, R.; Haverstick, D. M.; Houpt, E. R. A Laboratory-Developed TaqMan Array Card for Simultaneous Detection of 19 Enteropathogens. *J. Clin. Microbiol.* **2013**, *51* (2), 472–480. https://doi.org/10.1128/JCM.02658-12.

(19) van Maarseveen, N. M.; Wessels, E.; de Brouwer, C. S.; Vossen, A. C. T. M.; Claas, E. C. J. Diagnosis of Viral Gastroenteritis by Simultaneous Detection of Adenovirus Group F, Astrovirus, Rotavirus Group A, Norovirus Genogroups I and II, and Sapovirus in Two Internally Controlled Multiplex Real-Time PCR Assays. *J. Clin. Virol.* **2010**, *49* (3), 205–210. https://doi.org/10.1016/j.jcv.2010.07.019.

(20) Ko, G.; Jothikumar, N.; Hill, V. R.; Sobsey, M. D. Rapid Detection of Infectious Adenoviruses by mRNA Real-Time RT-PCR. *J. Virol. Methods* **2005**, *127* (2), 148–153. https://doi.org/10.1016/j.jviromet.2005.02.017.

(21) Haramoto, E.; Kitajima, M.; Kishida, N.; Konno, Y.; Katayama, H.; Asami, M.; Akiba, M. Occurrence of Pepper Mild Mottle Virus in Drinking Water Sources in Japan. *Appl. Environ. Microbiol.* **2013**, *79* (23), 7413–7418. https://doi.org/10.1128/AEM.02354-13.

(22) Tian, Y.; Fei, J.; Luo, J.; Chen, L.; Ye, J.; Du, W.; Yu, C. Development of a Reverse-Transcription Droplet Digital PCR Method for Quantitative Detection of Cucumber Green Mottle Mosaic Virus. *Heliyon* **2023**, *9* (2). https://doi.org/10.1016/j.heliyon.2022.e12643.

(23) Chen, M.; Xing, Y.; Kong, J.; Wang, D.; Lu, Y. Bubble Manipulates the Release of Viral Aerosols in Aeration. *J. Hazard. Mater.* **2024**, *461*, 132534. https://doi.org/10.1016/j.jhazmat.2023.132534.

(24) Caporaso, J. G.; Lauber, C. L.; Walters, W. A.; Berg-Lyons, D.; Lozupone, C. A.; Turnbaugh, P. J.; Fierer, N.; Knight, R. Global Patterns of 16S rRNA Diversity at a Depth of Millions of Sequences per Sample. *Proc. Natl. Acad. Sci. U. S. A.* **2011**, *108*, 4516–4522. https://doi.org/10.1073/pnas.1000080107.

(25) Nordgren, J.; Matussek, A.; Mattsson, A.; Svensson, L.; Lindgren, P.-E. Prevalence of Norovirus and Factors Influencing Virus Concentrations during One Year in a Full-Scale

Wastewater Treatment Plant. *Water Res.* **2009**, *43* (4), 1117–1125. https://doi.org/10.1016/j.watres.2008.11.053.

(26) Flannery, J.; Keaveney, S.; Rajko-Nenow, P.; O’Flaherty, V.; Doré, W. Norovirus and FRNA Bacteriophage Determined by RT-qPCR and Infectious FRNA Bacteriophage in Wastewater and Oysters. *Water Res.* **2013**, *47* (14), 5222–5231. https://doi.org/10.1016/j.watres.2013.06.008.

(27) Jahne, M. A.; Brinkman, N. E.; Keely, S. P.; Zimmerman, B. D.; Wheaton, E. A.; Garland, J. L. Droplet Digital PCR Quantification of Norovirus and Adenovirus in Decentralized Wastewater and Graywater Collections: Implications for Onsite Reuse. *Water Res.* **2020**, *169*, 115213. https://doi.org/10.1016/j.watres.2019.115213.

(28) Fumian, T. M.; Fioretti, J. M.; Lun, J. H.; dos Santos, I. A. L.; White, P. A.; Miagostovich, M. P. Detection of Norovirus Epidemic Genotypes in Raw Sewage Using next Generation Sequencing. *Environ. Int.* **2019**, *123*, 282–291. https://doi.org/10.1016/j.envint.2018.11.054.

(29) Campos, C. J. A.; Avant, J.; Lowther, J.; Till, D.; Lees, D. N. Human Norovirus in Untreated Sewage and Effluents from Primary, Secondary and Tertiary Treatment Processes. *Water Res.* **2016**, *103*, 224–232. https://doi.org/10.1016/j.watres.2016.07.045.

(30) La Rosa, G.; Pourshaban, M.; Iaconelli, M.; Muscillo, M. Quantification of Norovirus Genogroups I and II in Environmental and Clinical Samples Using TaqMan Real-Time RT-PCR. *Food Environ. Virol.* **2009**, *1* (1), 15–22. https://doi.org/10.1007/s12560-008-9002-5.

(31) Grøndahl-Rosado, R. C.; Yarovitsyna, E.; Trettenes, E.; Myrmel, M.; Robertson, L. J. A One Year Study on the Concentrations of Norovirus and Enteric Adenoviruses in Wastewater and A Surface Drinking Water Source in Norway. *Food Environ. Virol.* **2014**, *6* (4), 232–245. https://doi.org/10.1007/s12560-014-9161-5.

(32) Lu, J.; Peng, J.; Fang, L.; Zeng, L.; Lin, H.; Xiong, Q.; Liu, Z.; Jiang, H.; Zhang, C.; Yi, L.; Song, T.; Ke, C.; Li, C.; Ke, B.; He, G.; Zhu, G.; He, J.; Sun, L.; Li, H.; Zheng, H. Capturing Noroviruses Circulating in the Population: Sewage Surveillance in Guangdong, China (2013–2018). *Water Res.* **2021**, *196*, 116990. https://doi.org/10.1016/j.watres.2021.116990.

(33) Prado, T.; de Castro Bruni, A.; Barbosa, M. R. F.; Garcia, S. C.; Moreno, L. Z.; Sato, M. I. Z. Noroviruses in Raw Sewage, Secondary Effluents and Reclaimed Water Produced by Sand-Anthracite Filters and Membrane Bioreactor/Reverse Osmosis System. *Sci. Total Environ.* **2019**, *646*, 427–437. https://doi.org/10.1016/j.scitotenv.2018.07.301.

(34) Kauppinen, A.; Martikainen, K.; Matikka, V.; Veijalainen, A.-M.; Pitkänen, T.; Heinonen-Tanski, H.; Miettinen, I. T. Sand Filters for Removal of Microbes and Nutrients from Wastewater during a One-Year Pilot Study in a Cold Temperate Climate. *J. Environ. Manage.* **2014**, *133*, 206–213. https://doi.org/10.1016/j.jenvman.2013.12.008.

(35) Truchado, P.; Garre, A.; Gil, M. I.; Simón-Andreu, P. J.; Sánchez, G.; Allende, A. Monitoring of Human Enteric Virus and Coliphages throughout Water Reuse System of Wastewater Treatment Plants to Irrigation Endpoint of Leafy Greens. *Sci. Total Environ.* **2021**, *782*, 146837. https://doi.org/10.1016/j.scitotenv.2021.146837.

(36) Courault, D.; Albert, I.; Perelle, S.; Fraisse, A.; Renault, P.; Salemkour, A.; Amato, P. Assessment and Risk Modeling of Airborne Enteric Viruses Emitted from Wastewater

Reused for Irrigation. *Sci. Total Environ.* **2017**, *592*, 512–526. https://doi.org/10.1016/j.scitotenv.2017.03.105.

(37) Cioffi, B.; Monini, M.; Salamone, M.; Pellicanò, R.; Di Bartolo, I.; Guida, M.; La Rosa, G.; Fusco, G. Environmental Surveillance of Human Enteric Viruses in Wastewaters, Groundwater, Surface Water and Sediments of Campania Region. *Reg. Stud. Mar. Sci.* **2020**, *38*, 101368. https://doi.org/10.1016/j.rsma.2020.101368.

(38) McCall, C.; Wu, H.; Miyani, B.; Xagoraraki, I. Identification of Multiple Potential Viral Diseases in a Large Urban Center Using Wastewater Surveillance. *Water Res.* **2020**, *184*, 116160. https://doi.org/10.1016/j.watres.2020.116160.

(39) Kuo, D. H.-W.; Simmons, F. J.; Blair, S.; Hart, E.; Rose, J. B.; Xagoraraki, I. Assessment of Human Adenovirus Removal in a Full-Scale Membrane Bioreactor Treating Municipal Wastewater. *Water Res.* **2010**, *44* (5), 1520–1530. https://doi.org/10.1016/j.watres.2009.10.039.

(40) Gonzales-Gustavson, E.; Rusiñol, M.; Medema, G.; Calvo, M.; Girones, R. Quantitative Risk Assessment of Norovirus and Adenovirus for the Use of Reclaimed Water to Irrigate Lettuce in Catalonia. *Water Res.* **2019**, *153*, 91–99. https://doi.org/10.1016/j.watres.2018.12.070.

(41) Schmitz, B. W.; Kitajima, M.; Campillo, M. E.; Gerba, C. P.; Pepper, I. L. Virus Reduction during Advanced Bardenpho and Conventional Wastewater Treatment Processes. *Environ. Sci. Technol.* **2016**, *50* (17), 9524–9532. https://doi.org/10.1021/acs.est.6b01384.

(42) Kaas, L.; Ogorzaly, L.; Lecellier, G.; Berteaux-Lecellier, V.; Cauchie, H.-M.; Langlet, J. Detection of Human Enteric Viruses in French Polynesian Wastewaters, Environmental Waters and Giant Clams. *Food Environ. Virol.* **2019**, *11* (1), 52–64. https://doi.org/10.1007/s12560-018-9358-0.

(43) Wang, H.; Neyvaldt, J.; Enache, L.; Sikora, P.; Mattsson, A.; Johansson, A.; Lindh, M.; Bergstedt, O.; Norder, H. Variations among Viruses in Influent Water and Effluent Water at a Wastewater Plant over One Year as Assessed by Quantitative PCR and Metagenomics. *Appl. Environ. Microbiol.* **2020**, *86* (24), e02073-20. https://doi.org/10.1128/AEM.02073-20.

(44) Kaas, L.; Gourinat, A.-C.; Urbès, F.; Langlet, J. A 1-Year Study on the Detection of Human Enteric Viruses in New Caledonia. *Food Environ. Virol.* **2016**, *8* (1), 46–56. https://doi.org/10.1007/s12560-015-9224-2.

(45) Kitajima, M.; Iker, B. C.; Pepper, I. L.; Gerba, C. P. Relative Abundance and Treatment Reduction of Viruses during Wastewater Treatment Processes - Identification of Potential Viral Indicators. *Sci. Total Environ.* **2014**, *488*, 290–296. https://doi.org/10.1016/j.scitotenv.2014.04.087.

(46) Prado, T.; Bruni, A. de C.; Funada Barbosa, M. R.; Garcia, S. C.; de Jesus Melo, A. M.; Zanoli Sato, M. I. Performance of Wastewater Reclamation Systems in Enteric Virus Removal. *Sci. Total Environ.* **2019**, *678*, 33–42. https://doi.org/10.1016/j.scitotenv.2019.04.435.

(47) Ibrahim, C.; Hammami, S.; Pothier, P.; Khelifi, N.; Hassen, A. The Performance of Biological and Tertiary Wastewater Treatment Procedures for Rotaviruses A Removal. *Environ. Sci. Pollut. Res.* **2020**, *27* (6), 5718–5729. https://doi.org/10.1007/s11356-019-05487-2.

(48) Miura, T.; Schaeffer, J.; Le Saux, J.-C.; Le Mehaute, P.; Le Guyader, F. S. Virus Type-Specific Removal in a Full-Scale Membrane Bioreactor Treatment Process. *Food Environ. Virol.* **2018**, *10* (2), 176–186. https://doi.org/10.1007/s12560-017-9330-4.

(49) Kiulia, N. M.; Gonzalez, R.; Thompson, H.; Aw, T. G.; Rose, J. B. Quantification and Trends of Rotavirus and Enterovirus in Untreated Sewage Using Reverse Transcription Droplet Digital PCR. *Food Environ. Virol.* **2021**, *13* (2), 154–169. https://doi.org/10.1007/s12560-020-09455-9.

(50) Hmaied, F.; Keskes, S.; Jebri, S.; Amri, I.; Yahya, M.; Loisy-Hamon, F.; Lebeau, B.; Hamdi, M. Removal of Rotavirus and Bacteriophages by Membrane Bioreactor Technology from Sewage. *Curr. Microbiol.* **2015**, *71* (5), 540–545. https://doi.org/10.1007/s00284-015-0882-y.

(51) El-Senousy, W. M.; Abou-Elela, S. I. Assessment and Evaluation of an Integrated Hybrid Anaerobic-Aerobic Sewage Treatment System for the Removal of Enteric Viruses. *Food Environ. Virol.* **2017**, *9* (3), 287–303. https://doi.org/10.1007/s12560-017-9286-4.

(52) Zhou, J.; Wang, X. C.; Ji, Z.; Xu, L.; Yu, Z. Source Identification of Bacterial and Viral Pathogens and Their Survival/Fading in the Process of Wastewater Treatment, Reclamation, and Environmental Reuse. *World J. Microbiol. Biotechnol.* **2015**, *31* (1), 109–120. https://doi.org/10.1007/s11274-014-1770-5.

(53) Barril, P. A.; Fumian, T. M.; Prez, V. E.; Gil, P. I.; Martinez, L. C.; Giordano, M. O.; Masachessi, G.; Isa, M. B.; Ferreyra, L. J.; Re, V. E.; Miagostovich, M.; Pavan, J. V.; Nates, S. V. Rotavirus Seasonality in Urban Sewage from Argentina: Effect of Meteorological Variables on the Viral Load and the Genetic Diversity. *Environ. Res.* **2015**, *138*, 409–415. https://doi.org/10.1016/j.envres.2015.03.004.

(54) Fumian, T. M.; Gagliardi Leite, J. P.; Rose, T. L.; Prado, T.; Miagostovich, M. P. One Year Environmental Surveillance of Rotavirus Specie A (RVA) Genotypes in Circulation after the Introduction of the Rotarix® Vaccine in Rio de Janeiro, Brazil. *Water Res.* **2011**, *45* (17), 5755–5763. https://doi.org/10.1016/j.watres.2011.08.039.

(55) Ito, E.; Pu, J.; Miura, T.; Kazama, S.; Nishiyama, M.; Ito, H.; Konta, Y.; Omura, T.; Watanabe, T. Detection of Rotavirus Vaccine Strains in Oysters and Sewage and Their Relationship with the Gastroenteritis Epidemic. *Appl. Environ. Microbiol.* **2021**, *87* (10), e02547-20. https://doi.org/10.1128/AEM.02547-20.

(56) Randazzo, W.; Piqueras, J.; Evtoski, Z.; Sastre, G.; Sancho, R.; Gonzalez, C.; Sanchez, G. Interlaboratory Comparative Study to Detect Potentially Infectious Human Enteric Viruses in Influent and Effluent Waters. *Food Environ. Virol.* **2019**, *11* (4), 350–363. https://doi.org/10.1007/s12560-019-09392-2.

(57) Lizasoain, A.; Tort, L. F. L.; Garcia, M.; Gillman, L.; Alberti, A.; Leite, J. P. G.; Miagostovich, M. P.; Pou, S. A.; Cagiao, A.; Razsap, A.; Huertas, J.; Berois, M.; Victoria, M.; Colina, R. Human Enteric Viruses in a Wastewater Treatment Plant: Evaluation of Activated Sludge Combined with UV Disinfection Process Reveals Different Removal Performances for Viruses with Different Features. *Lett. Appl. Microbiol.* **2018**, *66* (3), 215–221. https://doi.org/10.1111/lam.12839.

(58) O’Brien, E.; Nakyazze, J.; Wu, H.; Kiwanuka, N.; Cunningham, W.; Kaneene, J. B.; Xagoraraki, I. Viral Diversity and Abundance in Polluted Waters in Kampala, Uganda. *Water Res.* **2017**, *127*, 41–49. https://doi.org/10.1016/j.watres.2017.09.063.

(59) Simmons, F. J.; Kuo, D. H.-W.; Xagoraraki, I. Removal of Human Enteric Viruses by a Full-Scale Membrane Bioreactor during Municipal Wastewater Processing. *Water Res.* **2011**, *45* (9), 2739–2750. https://doi.org/10.1016/j.watres.2011.02.001.

(60) Kobayashi, N.; Oshiki, M.; Ito, T.; Segawa, T.; Hatamoto, M.; Kato, T.; Yamaguchi, T.; Kubota, K.; Takahashi, M.; Iguchi, A.; Tagawa, T.; Okubo, T.; Uemura, S.; Harada, H.; Motoyama, T.; Araki, N.; Sano, D. Removal of Human Pathogenic Viruses in a Down-Flow Hanging Sponge (DHS) Reactor Treating Municipal Wastewater and Health Risks Associated with Utilization of the Effluent for Agricultural Irrigation. *Water Res.* **2017**, *110*, 389–398. https://doi.org/10.1016/j.watres.2016.10.054.

(61) Hewitt, J.; Leonard, M.; Greening, G. E.; Lewis, G. D. Influence of Wastewater Treatment Process and the Population Size on Human Virus Profiles in Wastewater. *Water Res.* **2011**, *45* (18), 6267–6276. https://doi.org/10.1016/j.watres.2011.09.029.

(62) Farkas, K.; Cooper, D. M.; McDonald, J. E.; Malham, S. K.; de Rougemont, A.; Jones, D. L. Seasonal and Spatial Dynamics of Enteric Viruses in Wastewater and in Riverine and Estuarine Receiving Waters. *Sci. Total Environ.* **2018**, *634*, 1174–1183. https://doi.org/10.1016/j.scitotenv.2018.04.038.

(63) Verani, M.; Federigi, I.; Donzelli, G.; Cioni, L.; Carducci, A. Human Adenoviruses as Waterborne Index Pathogens and Their Use for Quantitative Microbial Risk Assessment. *Sci. Total Environ.* **2019**, *651*, 1469–1475. https://doi.org/10.1016/j.scitotenv.2018.09.295.

(64) Sidhu, J. P. S.; Sena, K.; Hodgers, L.; Palmer, A.; Toze, S. Comparative Enteric Viruses and Coliphage Removal during Wastewater Treatment Processes in a Sub-Tropical Environment. *Sci. Total Environ.* **2018**, *616*, 669–677. https://doi.org/10.1016/j.scitotenv.2017.10.265.

(65) Wang, H.; Sikora, P.; Rutgersson, C.; Lindh, M.; Brodin, T.; Bjorlenius, B.; Larsson, D. G. J.; Norder, H. Differential Removal of Human Pathogenic Viruses from Sewage by Conventional and Ozone Treatments. *Int. J. Hyg. Environ. Health* **2018**, *221* (3), 479–488. https://doi.org/10.1016/j.ijheh.2018.01.012.

(66) Wu, Z.; Greaves, J.; Arp, L.; Stone, D.; Bibby, K. Comparative Fate of CrAssphage with Culturable and Molecular Fecal Pollution Indicators during Activated Sludge Wastewater Treatment. *Environ. Int.* **2020**, *136*, 105452. https://doi.org/10.1016/j.envint.2019.105452.

(67) Masclaux, F. G.; Hotz, P.; Friedli, D.; Savova-Bianchi, D.; Oppliger, A. High Occurrence of Hepatitis E Virus in Samples from Wastewater Treatment Plants in Switzerland and Comparison with Other Enteric Viruses. *Water Res.* **2013**, *47* (14), 5101–5109. https://doi.org/10.1016/j.watres.2013.05.050.

(68) Hewitt, J.; Greening, G. E.; Leonard, M.; Lewis, G. D. Evaluation of Human Adenovirus and Human Polyomavirus as Indicators of Human Sewage Contamination in the Aquatic Environment. *Water Res.* **2013**, *47* (17), 6750–6761. https://doi.org/10.1016/j.watres.2013.09.001.

(69) Purnell, S.; Ebdon, J.; Buck, A.; Tupper, M.; Taylor, H. Removal of Phages and Viral Pathogens in a Full-Scale MBR: Implications for Wastewater Reuse and Potable Water. *Water Res.* **2016**, *100*, 20–27. https://doi.org/10.1016/j.watres.2016.05.013.

(70) Mayer, R. E.; Sofill-Mas, S.; Egle, L.; Reischer, G. H.; Schade, M.; Fernandez-Cassi, X.; Fuchs, W.; Mach, R. L.; Lindner, G.; Kirschner, A.; Gaisbauer, M.; Piringer, H.; Blaschke, A. P.; Girones, R.; Zessnet, M.; Sommer, R.; Farnleitner, A. H. Occurrence of Human-

Associated Bacteroidetes Genetic Source Tracking Markers in Raw and Treated Wastewater of Municipal and Domestic Origin and Comparison to Standard and Alternative Indicators of Faecal Pollution. *Water Res.* **2016**, *90*, 265–276. https://doi.org/10.1016/j.watres.2015.12.031.

(71) Jurzik, L.; Hamza, I. A.; Wilhelm, M. Investigating the Reduction of Human Adenovirus (HAdV) and Human Polyomavirus (HPyV) in a Sewage Treatment Plant with a Polishing Pond as a Tertiary Treatment. *Water. Air. Soil Pollut.* **2015**, *226* (9), 284. https://doi.org/10.1007/s11270-015-2545-9.

(72) Dias, E.; Ebdon, J.; Taylor, H. The Application of Bacteriophages as Novel Indicators of Viral Pathogens in Wastewater Treatment Systems. *Water Res.* **2018**, *129*, 172–179. https://doi.org/10.1016/j.watres.2017.11.022.

(73) Carducci, A.; Battistini, R.; Rovini, E.; Verani, M. Viral Removal by Wastewater Treatment: Monitoring of Indicators and Pathogens. *Food Environ. Virol.* **2009**, *1* (2), 85–91. https://doi.org/10.1007/s12560-009-9013-x.

(74) Carducci, A.; Verani, M. Effects of Bacterial, Chemical, Physical and Meteorological Variables on Virus Removal by a Wastewater Treatment Plant. *Food Environ. Virol.* **2013**, *5* (1), 69–76. https://doi.org/10.1007/s12560-013-9105-5.

(75) Hamza, H.; Rizk, N. M.; Gad, M. A.; Hamza, I. A. Pepper Mild Mottle Virus in Wastewater in Egypt: A Potential Indicator of Wastewater Pollution and the Efficiency of the Treatment Process. *Arch. Virol.* **2019**, *164* (11), 2707–2713. https://doi.org/10.1007/s00705-019-04383-x.

(76) Oliveira, T. J. J.; Santiago, A. da F.; Lanna, M. C. da S.; Fongaro, G.; Milagres, N. L.; Cunha, T. R.; Correa, A. L. I. Rural Blackwater Treatment by a Full-Scale Brazilian Biodigester Septic Tank: Microbial Indicators and Pathogen Removal Efficiency. *Environ. Sci. Pollut. Res.* **2021**, *28* (18), 23235–23242. https://doi.org/10.1007/s11356-020-12229-2.

(77) Wei, Z.; Miao, J.; Yang, Z.; Shi, D.; Wu, H.; Yang, D.; Yin, J.; Wang, H.; Li, H.; Chen, Z.; Li, J.; Jin, M. Contamination Sources of the Enteric Virus in Recreational Marine Water Shift in a Seasonal Pattern. *Sci. Total Environ.* **2020**, *743*, 140641. https://doi.org/10.1016/j.scitotenv.2020.140641.

(78) Fumian, T. M.; Vieira, C. B.; Gagliardi Leite, J. P.; Miagostovich, M. P. Assessment of Burden of Virus Agents in an Urban Sewage Treatment Plant in Rio de Janeiro, Brazil. *J. Water Health* **2013**, *11* (1), 110–119. https://doi.org/10.2166/wh.2012.123.

(79) Sidhu, J. P. S.; Ahmed, W.; Palmer, A.; Smith, K.; Hodgers, L.; Toze, S. Optimization of Sampling Strategy to Determine Pathogen Removal Efficacy of Activated Sludge Treatment Plant. *Environ. Sci. Pollut. Res.* **2017**, *24* (23), 19001–19010. https://doi.org/10.1007/s11356-017-9557-5.

(80) Hata, A.; Kitajima, M.; Katayama, H. Occurrence and Reduction of Human Viruses, F-Specific RNA Coliphage Genogroups and Microbial Indicators at a Full-Scale Wastewater Treatment Plant in Japan. *J. Appl. Microbiol.* **2013**, *114* (2), 545–554. https://doi.org/10.1111/jam.12051.

(81) Hughes, B.; Beale, D. J.; Dennis, P. G.; Cook, S.; Ahmed, W. Cross-Comparison of Human Wastewater-Associated Molecular Markers in Relation to Fecal Indicator Bacteria and Enteric Viruses in Recreational Beach Waters. *Appl. Environ. Microbiol.* **2017**, *83* (8),

e00028. https://doi.org/10.1128/AEM.00028.

(82) La Rosa, G.; Pourshaban, M.; Iaconelli, M.; Muscillo, M. Quantitative Real-Time PCR of Enteric Viruses in Influent and Effluent Samples from Wastewater Treatment Plants in Italy. *Ann. DellIstituto Super. Sanità* **2010**, *46*, 266–273. https://doi.org/10.1590/S0021-25712010000300007.

(83) Chai, X.; Liu, S.; Liu, C.; Bai, J.; Meng, J.; Tian, H.; Han, X.; Han, G.; Xu, X.; Li, Q. Surveillance of SARS-CoV-2 in Wastewater by Quantitative PCR and Digital PCR: A Case Study in Shijiazhuang City, Hebei Province, China. *Emerg. Microbes Infect.* *13* (1), 2324502. https://doi.org/10.1080/22221751.2024.2324502.

(84) Zhao, Q.; Zhang, X.; Peng, J.; Ma, X.; Wang, Y.; Luo, J.; Su, X.; Yang, S.; Yan, X.; Wei, Y.; Zhang, J. Wastewater-Based Surveillance of SARS-CoV-2 for Early Warning of COVID-19 Infection Dynamics. *Viruses* **2026**, *18* (5), 569. https://doi.org/10.3390/v18050569.

(85) Polanco, J. A.; Schmitz, B.; Choi, S.; Safarik, J.; Prasek, S.; Plumlee, M. H. SARS-CoV-2 Genetic Material Is Removed during Municipal Wastewater Treatment and Is Undetectable after Advanced Treatment. *Sci. Total Environ.* **2023**, *859*, 159575. https://doi.org/10.1016/j.scitotenv.2022.159575.

(86) Girón-Guzmán, I.; Cuevas-Ferrando, E.; Barranquero, R.; Díaz-Reolid, A.; Puchades-Colera, P.; Falcó, I.; Pérez-Cataluña, A.; Sánchez, G. Urban Wastewater-Based Epidemiology for Multi-Viral Pathogen Surveillance in the Valencian Region, Spain. *Water Res.* **2024**, *255*, 121463. https://doi.org/10.1016/j.watres.2024.121463.

(87) Agrawal, S.; Orschler, L.; Lackner, S. Long-Term Monitoring of SARS-CoV-2 RNA in Wastewater of the Frankfurt Metropolitan Area in Southern Germany. *Sci. Rep.* **2021**, *11* (1), 5372. https://doi.org/10.1038/s41598-021-84914-2.

(88) Ahmed, W.; Tscharke, B.; Bertsch, P. M.; Bibby, K.; Bivins, A.; Choi, P.; Clarke, L.; Dwyer, J.; Edson, J.; Nguyen, T. M. H.; O’Brien, J. W.; Simpson, S. L.; Sherman, P.; Thomas, K. V.; Verhagen, R.; Zaugg, J.; Mueller, J. F. SARS-CoV-2 RNA Monitoring in Wastewater as a Potential Early Warning System for COVID-19 Transmission in the Community: A Temporal Case Study. *Sci. Total Environ.* **2021**, *761*, 144216. https://doi.org/10.1016/j.scitotenv.2020.144216.

(89) Baldovin, T.; Amoruso, I.; Fonzo, M.; Buja, A.; Baldo, V.; Cocchio, S.; Bertoncello, C. SARS-CoV-2 RNA Detection and Persistence in Wastewater Samples: An Experimental Network for COVID-19 Environmental Surveillance in Padua, Veneto Region (NE Italy). *Sci. Total Environ.* **2021**, *760*, 143329. https://doi.org/10.1016/j.scitotenv.2020.143329.

(90) Betancourt, W. Q.; Schmitz, B. W.; Innes, G. K.; Prasek, S. M.; Pogreba Brown, K. M.; Stark, E. R.; Foster, A. R.; Sprissler, R. S.; Harris, D. T.; Sherchan, S. P.; Gerba, C. P.; Pepper, I. L. COVID-19 Containment on a College Campus via Wastewater-Based Epidemiology, Targeted Clinical Testing and an Intervention. *Sci. Total Environ.* **2021**, *779*, 146408. https://doi.org/10.1016/j.scitotenv.2021.146408.

(91) Carrillo-Reyes, J.; Barragán-Trinidad, M.; Buitrón, G. Surveillance of SARS-CoV-2 in Sewage and Wastewater Treatment Plants in Mexico. *J. Water Process Eng.* **2021**, *40*, 101815. https://doi.org/10.1016/j.jwpe.2020.101815.

(92) D’Aoust, P. M.; Mercier, E.; Montpetit, D.; Jia, J.-J.; Alexandrov, I.; Neault, N.; Baig, A. T.; Mayne, J.; Zhang, X.; Alain, T.; Langlois, M.-A.; Servos, M. R.; MacKenzie, M.;

Figeys, D.; MacKenzie, A. E.; Graber, T. E.; Delatolla, R. Quantitative Analysis of SARS-CoV-2 RNA from Wastewater Solids in Communities with Low COVID-19 Incidence and Prevalence. *Water Res.* **2021**, *188*, 116560. https://doi.org/10.1016/j.watres.2020.116560.

(93) Fongaro, G.; Stoco, P. H.; Souza, D. S. M.; Grisard, E. C.; Magri, M. E.; Rogovski, P.; Schörner, M. A.; Barazzetti, F. H.; Christoff, A. P.; de Oliveira, L. F. V.; Bazzo, M. L.; Wagner, G.; Hernández, M.; Rodríguez-Lázaro, D. The Presence of SARS-CoV-2 RNA in Human Sewage in Santa Catarina, Brazil, November 2019. *Sci. Total Environ.* **2021**, *778*, 146198. https://doi.org/10.1016/j.scitotenv.2021.146198.

(94) Hasan, S. W.; Ibrahim, Y.; Daou, M.; Kannout, H.; Jan, N.; Lopes, A.; Alsafar, H.; Yousef, A. F. Detection and Quantification of SARS-CoV-2 RNA in Wastewater and Treated Effluents: Surveillance of COVID-19 Epidemic in the United Arab Emirates. *Sci. Total Environ.* **2021**, *764*, 142929. https://doi.org/10.1016/j.scitotenv.2020.142929.

(95) Hemalatha, M.; Kiran, U.; Kuncha, S. K.; Kopperi, H.; Gokulan, C. G.; Mohan, S. V.; Mishra, R. K. Surveillance of SARS-CoV-2 Spread Using Wastewater-Based Epidemiology: Comprehensive Study. *Sci. Total Environ.* **2021**, *768*, 144704. https://doi.org/10.1016/j.scitotenv.2020.144704.

(96) Martin, J.; Klapsa, D.; Wilton, T.; Zambon, M.; Bentley, E.; Bujaki, E.; Fritzsche, M.; Mate, R.; Majumdar, M. Tracking SARS-CoV-2 in Sewage: Evidence of Changes in Virus Variant Predominance during COVID-19 Pandemic. *Viruses-Basel* **2020**, *12* (10), 1144. https://doi.org/10.3390/v12101144.

(97) Maida, C. M.; Mazzucco, W.; Priano, W.; Palermo, R.; Graziano, G.; Costantino, C.; Russo, A.; Andolina, G.; Restivo, I.; Giangreco, V.; Iaia, F. R.; Santino, A.; Li Muli, R.; Guzzetta, V.; Vitale, F.; Tramuto, F. Detection of Influenza Virus in Urban Wastewater during the Season 2022/2023 in Sicily, Italy. *Front. Public Health* **2024**, *12*. https://doi.org/10.3389/fpubh.2024.1383536.

(98) Neusser, J.; Zierer, A.; Riedl, A.; Javanmardi, J.; Rubio-Acero, R.; Waldeck, E.; Kletke, T.; Bschorer, A.; Huber, S.; Dudler, P.; Hoch, M.; Bohmer, M. M.; Herr, C.; Eberle, U.; Sing, A.; Ackermann, N.; Hoelscher, M.; Springer, K.; Wieser, A. High-Resolution Wastewater-Based Surveillance of Three Influenza Seasons (2022-2025) Reveals Distinct Seasonal Patterns of Viral Activity in Munich, Germany. *Microorganisms* **2025**, *13* (11), 2630. https://doi.org/10.3390/microorganisms13112630.

(99) Panneerselvam, S.; Parambil, A. M.; Jayaram, A.; Varamballi, P.; Mukhopadhyay, C.; Jagadesh, A. Surveillance of Influenza A and B Viruses from Community and Hospital Wastewater Treatment Plants. *Environ. Microbiol. Rep.* **2024**, *16* (4), e13317. https://doi.org/10.1111/1758-2229.13317.

(100) Ahmed, W.; Bivins, A.; Stephens, M.; Metcalfe, S.; Smith, W. J. M.; Sirikanchana, K.; Kitajima, M.; Simpson, S. L. Occurrence of Multiple Respiratory Viruses in Wastewater in Queensland, Australia: Potential for Community Disease Surveillance. *Sci. Total Environ.* **2023**, *864*, 161023. https://doi.org/10.1016/j.scitotenv.2022.161023.

(101) Faherty, E. A. G.; Yuce, D.; Korban, C.; Bemis, K.; Kowalski, R.; Gretsch, S.; Ramirez, E.; Poretsky, R.; Packman, A.; Leisman, K. P.; Pierce, M.; Kittner, A.; Teran, R.; Pacilli, M. Correlation of Wastewater Surveillance Data with Traditional Influenza Surveillance Measures in Cook County, Illinois, October 2022-April 2023. *Sci. Total Environ.* **2024**, *912*, 169551. https://doi.org/10.1016/j.scitotenv.2023.169551.

(102) Dumke, R.; Geissler, M.; Skupin, A.; Helm, B.; Mayer, R.; Schubert, S.; Oertel, R.; Renner, B.; Dalpke, A. H. Simultaneous Detection of SARS-CoV-2 and Influenza Virus in Wastewater of Two Cities in Southeastern Germany, January to May 2022. *Int. J. Environ. Res. Public. Health* **2022**, *19* (20), 13374. https://doi.org/10.3390/ijerph192013374.
