## Supplementary material for "Maximizing viral abundance for enhanced sequencing performance: A hybridization capture-based sequencing workflow in wastewater": S3 describes the hybridization capture-based sequencing workflow in wastewater

#### Part I: Wastewater Concentration

1. Prepare the wastewater sample(s) for testing. To ensure optimal performance, the sample volume should be no less than 500 mL.

**Note:** Samples should be processed as fresh as possible. Wastewater collected within 24 h is strongly recommended.

**2. [Optional]** To inactivate potential pathogens, incubate the wastewater sample in a water bath at 65 °C for 30 min.

**3a. [Option 1]** Aliquot the wastewater into 500 mL centrifuge bottles. Centrifuge at 8,000 × g at 4 °C for 15 min. Carefully decant the supernatant for subsequent steps.

**3b. [Option 2]** Aliquot the wastewater into 50 mL centrifuge tubes. Centrifuge at 8,000 × g at 4 °C for 15 min. Carefully decant the supernatant for subsequent steps.

**Note:** If the available centrifuge cannot reach the recommended speed, a reduced speed of 2,000–2,500 × g is sufficient to remove particulates and prevent filter clogging in subsequent steps.

**3c.** Place a new filter paper into a pre-sterilized Buchner funnel. Add a small volume of deionized water to seat the filter paper. Turn on the vacuum pump and slowly pour the wastewater into the funnel for filtration. Retain the filtrate for subsequent steps.

**Note:** When processing multiple wastewater samples sequentially, rinse the Buchner funnel and receiving flask with 1% sodium hypochlorite solution between samples, followed by at least three rinses with deionized water to remove residual chlorine.

**4a. [Option 1]** Transfer the supernatant or filtrate from Step 3 into a new 500 mL sterile disposable filter unit. Connect the vacuum pump and filter-sterilize the sample.

**4b. [Option 2]** Filter the supernatant (from Steps 3a/3b) or filtrate (from Step 3c) through a 0.45 μm sterile disposable syringe filter into a new sterile 500 mL bottle.

5. Prepare sterile $FeCl_3$ solution in advance: dissolve 1.5 g anhydrous $FeCl_3$ in 50 mL deionized water, sonicate for 3–5 min, and sterilize by filtration through a 0.45 μm sterile disposable filter. The sterile $FeCl_3$ solution is stable for one week when stored at 4 °C.

**Note:** Anhydrous $FeCl_3$ is hygroscopic and may not fully dissolve. Filter directly after sonication without requiring complete dissolution.

6. Add 0.5 mL of 30 g/L sterile $FeCl_3$ solution to the filtrate from Step 4. Mix thoroughly and let stand at room temperature for 15 min.

**Note:** Within 2–3 min after mixing, fine white floc should become visible. Prolonged standing produces a reddish-brown sediment at the bottom. If flocculation is insufficient, supplement with sodium bicarbonate solution to a final concentration of 30 mg/L.

7. After 15 min, resuspend the sample and aliquot into 50 mL centrifuge tubes. Centrifuge at 8,000 × g at 4 °C

for 15 min. Carefully discard the supernatant and retain the pellet for subsequent steps.

**Note:** If the centrifuge cannot reach 8,000 × g, 2,000–2,500 × g is adequate to pellet colloid-entrapped viruses.

**Note:** Use of 500 mL centrifuge bottles is not recommended for this step, as the pellet tends to be loose and may be lost during decanting.

8. Prepare sterile Tris–ascorbic acid solution in advance: dissolve 0.5 g ascorbic acid in 50 mL deionized water, sonicate for 3–5 min, and sterilize by filtration through a 0.45 μm sterile disposable filter. The sterile ascorbic acid solution is stable for one week. Mix equal volumes of the ascorbic acid solution and 2 mol/L sterile Tris–HCl buffer (pH 7.4) to prepare the Tris–ascorbic acid working solution. This working solution must be prepared fresh on the day of use.

9. Add 1 mL of Tris–ascorbic acid solution to the pellet from Step 7. Pipette thoroughly to dissolve the ferric hydroxide colloid. Transfer all liquid to a new 50 mL centrifuge tube. Repeat until all pellets from the sample are fully resuspended. Transfer the final suspension to a new 15 mL sterile centrifuge tube.

10. Prepare sterile PEG and NaCl solutions in advance: dissolve 250 g PEG 8000 in deionized water to a final volume of 500 mL and sonicate until fully dissolved (~1 h). Filter-sterilize through a new 500 mL sterile disposable filter unit to obtain 50% (w/v) sterile PEG solution. Separately, dissolve NaCl in deionized water and filter-sterilize through a 0.45 μm sterile filter to obtain 3 mol/L sterile NaCl solution.

**Note:** Filtration of 50% PEG solution is very slow. It is recommended to prepare this solution well in advance of the experiment.

11. To the resuspended pellet from Step 9, add sterile 50% PEG and 3 mol/L sterile NaCl to final concentrations of 10% PEG and 1 mol/L NaCl, respectively. Mix thoroughly and incubate at 4 °C for 30 min. For example, if the resuspension volume from Step 9 is 5 mL (typical), add 4 mL of 3 mol/L NaCl, 2.4 mL of 50% PEG, and bring to a final volume of 12 mL with nuclease-free water.

12. After 30 min, resuspend the sample and centrifuge at 8,000 × g at 4 °C for 15 min. Carefully discard the majority of the supernatant (retain ~1 mL) and keep the pellet for subsequent steps.

**Note:** If a 15 mL centrifuge rotor is unavailable, transfer the resuspended pellet from Step 9 into a 50 mL sterile centrifuge tube and set up the reaction in Step 11 accordingly.

13. Resuspend the entire pellet in the remaining ~1 mL supernatant by pipetting. Aliquot equally into two new 1.5 mL centrifuge tubes. Centrifuge at 15,000 × g at 4 °C for 5–10 min. Discard all supernatant. The pellet constitutes the VSP-concentrated sample.

**[Safe Stopping Point: The concentrated sample may be stored at 4 °C temporarily, or at -80 °C for up to 2 weeks.]**

### Part II: Nucleic Acid Extraction and Enzymatic Purification

1. Add 550 μL Buffer SL to the VSP-concentrated sample from Part I. Mix thoroughly by pipetting and transfer to a bead-beating tube.

**Note:** We used a self-developed nucleic acid extraction kit (TGuide Smart Ultra virus DNA/RNA Kit, Cat. No. OSR-610-01, Tiangen). Kits designed for wastewater-enriched samples may also be suitable, but optimization is recommended as described below.

2. Add 5 μL of 2 μg/μL yeast tRNA to the bead-beating tube. Optionally, add 100 μL of phenol:chloroform:isoamyl alcohol (Volume ratio 25:24:1, pH 8.0).

**3a. [Option 1]** Place the tube in a bead-beating homogenizer and homogenize at 6 m/s for 1 min.

**3b. [Option 2]** Place the tube on a vortex mixer and homogenize at maximum speed for 10 min.

4. Remove the tube from the homogenizer or vortex mixer. Centrifuge at 10,000 × g in a benchtop microcentrifuge for 1 min.

5. Transfer the entire supernatant to a new 1.5 mL centrifuge tube. Add 100 μL Buffer SE. Invert several times to mix, then centrifuge at 10,000 × g for 1 min.

6. Prepare the OSR-S610-02 plate-based reagent strip: add 100 μL isopropanol to columns 1, 2, 7, and 8 (optional if isopropanol is unavailable); add 5 μL of 400 ng/μL yeast tRNA to columns 5 and 11; add 30 μL magnetic beads (E) to columns 6 and 12.

7. Aliquot the supernatant from Step 5 at 250–300 μL per well into columns 1 and 2 or columns 7 and 8. Place the plate on the nucleic acid extraction instrument and run the corresponding program.

8. Upon completion, retrieve the samples from columns 5 and 11. This constitutes the extracted DNA/RNA.

**[Safe Stopping Point: Nucleic acid samples may be stored at 4 °C temporarily, or at -80 °C for up to 1 week.]**

**[Checkpoint 1: qPCR]**

**1. Take 5 μL of nucleic acid solution and quantify norovirus GII by RT-qPCR. A detectable norovirus GII signal with a Ct value < 32 indicates that the concentration and extraction proceeded normally.**

9. Transfer 50 μL of the nucleic acid solution from Step 8 into a new PCR tube/stripper tube. Add 6 μL RDD Buffer, 4 μL of 5 U/μL DNase I, and 3 μL Murine RNase Inhibitor. Mix by pipetting, brief-spin, and run the following program on a thermal cycler:(Heat Lid: 42°C, Volume: 60 μL)

| Temperature | Time | Cycles |
| --- | --- | --- |
| 37 °C | 30 min | 1 |
| 4 °C | Hold | — |

**Note:** DNase I (5 U/μL, Cat. No. RT411, Tiangen) was employed for enzymatic digestion in this step.

10. Remove the tubes from the thermal cycler, brief-spin, and place on a tube rack. To each reaction, add 90 μL Binding Solution and 10 μL dynamic beads. Mix thoroughly by pipetting, brief-spin, and equilibrate at room temperature for 5–10 min.

**Note:** The MagMAX kit (Cat. No. A42352, Thermo Fisher Scientific) was employed to recover the enzymatic digestion products.

11. Place the tubes on a magnetic stand and allow beads to separate for 5 min.

12. Carefully aspirate all supernatant. Remove the tubes from the magnetic stand. Add 180 μL Wash Buffer, resuspend thoroughly by pipetting, and return to the magnetic stand until complete bead separation.

13. Prepare fresh 80% ethanol: add 40 mL absolute ethanol to a 50 mL sterile centrifuge tube and bring to 50 mL with nuclease-free water.

**Note:** Use freshly prepared 80% ethanol on the day of the experiment. Discard after 24 h.

14. With a 200 μL pipette tip, carefully aspirate all supernatant. Keeping the tubes on the magnetic stand, add 180 μL of the fresh 80% ethanol and wash at room temperature for 30 s.

15. Aspirate all supernatant as above. Keeping the tubes on the magnetic stand, add another 180 μL of fresh 80% ethanol and wash at room temperature for 30 s.

16. Aspirate all supernatant. Close the tube lids, brief-spin for 30 s, return to the magnetic stand, and use a 20/200 μL tip to remove any residual ethanol.

17. Keep the tubes on the magnetic stand and air-dry for 2–3 min.

18. Remove the tubes from the magnetic stand. Add 20 μL Elution Buffer to each well. Resuspend thoroughly by pipetting and run the following program: (Heat Lid: 70°C, Volume: 25 μL)

| Temperature | Time | Cycles |
| --- | --- | --- |
| 65 °C | 10 min | 1 |
| 4 °C | Hold | — |

19. Brief-spin the tubes, place on the magnetic stand, and after complete bead separation, transfer all supernatant to new tubes. The resulting solution is the enzymatically purified RNA.

**[Safe Stopping Point: Purified RNA may be stored at 4 °C temporarily, or at −80 °C for up to 1 week.]**

### Part III: Library Construction

1. Place the PCR tubes/strips on ice. Aliquot 8.5 μL EPH3 solution per sample. Add 8.5 μL of the enzymatically purified RNA. Mix by pipetting, brief-spin, and run: (Heat Lid: 70°C, Volume: 17 μL)

| Temperature | Time | Cycles |
| --- | --- | --- |
| 65 °C | 5 min | 1 |
| 4 °C | Hold | — |

**Note:** The Illumina Viral Surveillance Panel v1 (VSP) kit was employed for library construction and subsequent hybridization capture.

2. Remove the tubes, brief-spin, and place on ice.

3. In a 1.5 mL nuclease-free centrifuge tube, prepare the first-strand cDNA synthesis premix per sample:

| Component | Volume |
| --- | --- |
| RVT | 1 × N μL |
| FSA | 9 × N μL |

**Note:** RVT contains reverse transcriptase. Do not vortex RVT or the premix to protect enzyme activity.

**Note:** FSA contains actinomycin D, a carcinogen. Handle with appropriate precautions.

4. Mix the premix from Step 3 by pipetting and brief-spin. Add 8 μL of the premix to each tube from Step 2. Mix by pipetting, brief-spin, and run: (Heat Lid: 80°C, Volume: 25 μL)

| Temperature | Time | Cycles |
| --- | --- | --- |
| 25 °C | 10 min | 1 |
| 42 °C | 15 min | 1 |
| 70 °C | 15 min | 1 |
| 4 °C | Hold | — |

5. Remove the tubes, brief-spin, and place on ice. Add 25 μL SMM to each well. Mix by pipetting, brief-spin, and run: (Heat Lid: 40°C, Volume: 50 μL)

| Temperature | Time | Cycles |
| --- | --- | --- |
| 16 °C | 60 min | 1 |

**Note:** Before starting, check the heated lid temperature. If above 45 °C, keep the lid open until the temperature drops below 45 °C before closing, as excessive lid temperature may compromise cDNA second-strand integrity.

6. Remove Agencourt AMPure XP Beads from storage and allow to equilibrate to room temperature.

**Note:** AMPure XP Beads must reach above 20 °C before use. It is recommended to remove them for equilibration when initiating second-strand synthesis.

7. Prepare the a deoxyuridine (dU)-replaced template (dU-template): thaw the dU-template stored at −80 °C. Quantify dsDNA concentration using Qubit and dilute to 1 ng/μL with nuclease-free water.

**8a. [Option 1]** After the Step 5 program, remove the tubes, brief-spin, and keep at room temperature (do not place on ice). Add 3 μL [or 2 μL; see Steps 15a/15b] of 1 ng/μL dU-template per well. Mix thoroughly, add 90 μL Agencourt AMPure XP Beads, mix again, brief-spin, and incubate at room temperature for 5 min.

**Note:** AMPure XP Bead performance is temperature-sensitive. In cold environments without temperature control, follow Option 8b.

**8b. [Option 2]** After the Step 5 program, remove the tubes, brief-spin, and keep at room temperature. Add 3 μL of 1 ng/μL dU-template per well. Mix thoroughly, add 90 μL AMPure XP Beads, mix again, brief-spin, and run: (Heat Lid: 40°C, Volume: 100 μL)

| Temperature | Time | Cycles |
| --- | --- | --- |
| 30 °C | 5 min | 1 |
| 20 °C | Hold | — |

9. Place the tubes on a magnetic stand and allow beads to separate for 2–3 min.

10. Prepare fresh 80% ethanol as described in Part II, Step 13.

11. Aspirate all supernatant with a 200 μL tip. Keeping the tubes on the magnetic stand, add 180 μL of fresh 80% ethanol and wash at room temperature for 30 s.

12. Aspirate all supernatant. Keeping the tubes on the magnetic stand, add another 180 μL of fresh 80% ethanol and wash at room temperature for 30 s.

13. Aspirate all supernatant. Close the lids, brief-spin for 30 s, return to the magnetic stand, and remove any residual ethanol with a 20/200 μL tip.

14. Keep the tubes on the magnetic stand and air-dry for 2–3 min.

**15a. [Option 1]** Remove the tubes from the magnetic stand. Add 35 μL RSB to each well, resuspend thoroughly, and run: (Heat Lid: 70°C, Volume: 50 μL)

| Temperature | Time | Cycles |
| --- | --- | --- |
| 65 °C | 10 min | 1 |
| 4 °C | Hold | — |

**Note:** Elution with 35 μL RSB is strongly recommended. Given the length of the VSP workflow, a larger elution volume of dscDNA provides a buffer for potential re-iteration of downstream steps. Additionally, dscDNA is more stable than RNA, facilitating downstream validation experiments.

**15b. [Option 2]** Remove the tubes from the magnetic stand. Add 23 μL RSB to each well, resuspend thoroughly, and run the same program as above.

**Note:** If following Option 15b, the dU-template volume in Steps 8a/8b may be reduced to 2 μL.

16. Brief-spin the tubes, place on the magnetic stand, and after complete bead separation, transfer all supernatant to new tubes. The resulting solution is the dscDNA.

**[Safe Stopping Point: dscDNA may be stored at 4 °C for 1–2 days, at −20 °C for 1 week, or at −80 °C for long-term storage.]**

**[Checkpoint 2: Qubit & qPCR]**

**1. Take 1 μL of dscDNA solution and quantify using the Qubit HS dsDNA Assay. The expected concentration is typically below the limit of detection or < 0.5 ng/μL.**

**2. Take 2 μL of dscDNA solution, dilute 10-fold with nuclease-free water, and quantify norovirus GII by qPCR. A detectable norovirus GII signal with a Ct value < 32 is expected.**

17. In a 1.5 mL nuclease-free centrifuge tube, prepare the tagmentation premix per sample:

| Component | Volume |
| --- | --- |
| EBLT | 11.5 × N μL |
| TB1 | 11.5 × N μL |
| Nuclease-free Water | 14.5 × N μL |

18. Mix the tagmentation premix by pipetting (do not centrifuge to prevent bead aggregation). Aliquot 32.5 μL per sample into new PCR tubes/strips. Add 17.5 μL of dscDNA from Step 16 to each aliquot. Mix gently by pipetting, avoiding splashing onto tube walls or lids (do not centrifuge). Run: (Heat Lid: 70°C, Volume: 50 μL)

| Temperature | Time | Cycles |
| --- | --- | --- |
| 55 °C | 5 min | 1 |
| 10 °C | Hold | — |

19. Remove the tubes, brief-spin, and place on a tube rack. Add 10 μL ST2 solution to each reaction, mix thoroughly, and let stand at room temperature for 5 min.

20. Close the lids, brief-spin, and place on the magnetic stand. Allow beads to separate for 2–3 min, then aspirate all supernatant with a 200 μL tip.

21. Remove the tubes from the magnetic stand. Add 100 μL TWB solution to each well, resuspend beads thoroughly, and place on the magnetic stand. After complete separation, aspirate all supernatant.

22. Repeat the TWB wash as in Step 21.

**23a. [Option 1]** Remove the tubes from the magnetic stand. Perform a third TWB wash (100 μL), resuspend beads, place on the magnetic stand, and allow to separate. Do not aspirate the supernatant yet.

**23b. [Option 2]** Perform a third TWB wash as in Step 21, aspirate all supernatant, then add 100 μL of 10 mM Tris–HCl (pH 8.0), resuspend beads, and place on the magnetic stand. Allow to separate without aspirating.

**Note:** In some cases, residual TWB is difficult to remove completely. An additional wash with Tris–HCl can improve subsequent amplification efficiency.

24. In a 1.5 mL nuclease-free centrifuge tube, prepare the amplification premix per sample. Mix thoroughly and brief-spin:

| Component | Volume |
| --- | --- |
| EPM | 23 × N μL |
| Nuclease-free Water | 23 × N μL |

25. Aspirate all supernatant from Step 23a using a 200 μL tip, then remove any residual liquid with a 20/200 μL tip. Add 40 μL of the amplification premix from Step 24 to each well. Place the tubes on ice.

**Note:** TWB is not ethanol. Do not air-dry the beads, as this may reduce amplification efficiency.

**26a.** Add 10 μL of a unique Nextera UDI adapter to each well. Mix gently to resuspend beads without splashing (do not centrifuge). Run: (Heat Lid: 80°C, Volume: 50 μL)

| Temperature | Time | Cycles |
| --- | --- | --- |
| 72 °C | 3 min | 1 |
| 10 °C | Hold | — |

**Note:** EPM is a non-hot-start high-fidelity DNA polymerase premix. To minimize primer degradation, perform Step 26 as quickly as possible. When using strip tubes, a multichannel pipette is recommended for adding UDI adapters.

27. Remove the tubes, brief-spin, and place on ice. Add 2 μL thermolabile UDG enzyme to each well. Mix gently (do not centrifuge). Run: (Heat Lid: 105°C, Volume: 50 μL)

| Temperature | Time | Cycles |
| --- | --- | --- |
| 20 °C | 15 min | 1 |
| 95 °C | 3 min | 1 |
| 98 °C | 20 s | 20–22 |
| 60 °C | 30 s | |
| 72 °C | 1 min | |
| 72 °C | 3 min | 1 |
| 10 °C | Hold | — |

**Note:** When following Steps 26a + 27, the dU-template from Steps 8a/8b is degraded by UDG and completely removed. If residual levels below 10% are acceptable, follow Step 26b instead and skip Step 27.

**26b.** Add 10 μL of a unique Nextera UDI adapter to each well. Mix gently (do not centrifuge). Run: (Heat Lid: 105°C, Volume: 50 μL)

| Temperature | Time | Cycles |
| --- | --- | --- |
| 72 °C | 3 min | 1 |
| 95 °C | 3 min | 1 |
| 98 °C | 20 s | 20–22 |
| 60 °C | 30 s | |
| 72 °C | 1 min | |
| 72 °C | 3 min | 1 |
| 10 °C | Hold | — |

**[Safe Stopping Point: The amplified library may be held in the thermal cycler overnight.]**

**Workflow Transition: The following are post-PCR operations. To prevent cross-contamination, proceed to the post-amplification area for all subsequent steps.**

28. Remove Agencourt AMPure XP Beads from storage and equilibrate to room temperature.

**Note:** Use a separate bottle of AMPure XP Beads from that used in Part II, Step 6, to avoid cross-contamination.

29. Brief-spin the tubes from Step 27/26b, place on the magnetic stand, and after complete bead separation, transfer 50 μL of supernatant to new tubes. Add 60 μL AMPure XP Beads, mix thoroughly, brief-spin, and incubate at room temperature for 5 min.

**Note:** A 1.2× bead ratio is recommended. Given the small fragment sizes generated, 0.8–0.9× ratios may cause fragment loss, while 1.8× may leave adapter dimer contamination.

30. Place the tubes on the magnetic stand and allow beads to separate for 2–3 min.

31. Prepare fresh 80% ethanol as described in Part II, Step 13.

32–35. Perform two 80% ethanol washes (180 μL each, 30 s per wash) and remove residual ethanol, following the same procedure as Steps 11–14 in Part III.

36. Remove the tubes from the magnetic stand. Add 15 μL RSB to each well, resuspend thoroughly, and run:

(Heat Lid: 70°C, Volume: 50 μL)

| Temperature | Time | Cycles |
| --- | --- | --- |
| 65 °C | 10 min | 1 |
| 4 °C | Hold | — |

37. Brief-spin the tubes, place on the magnetic stand, and after complete bead separation, transfer all supernatant to new tubes. The resulting solution is the pre-hybridization library.

**[Safe Stopping Point: The pre-hybridization library may be stored at 4 °C for 1 week or at -20 °C for 1 month.]**

38. Take 2 μL of library, dilute with 8 μL nuclease-free water, and quantify 1 μL of the diluted library using the Qubit HS DNA Assay to estimate the original library concentration. A concentration ≥ 60 ng/μL is considered acceptable. If < 60 ng/μL, proceed to Steps 39–42.

39. In a 1.5 mL nuclease-free centrifuge tube, prepare the re-amplification premix per sample as needed. Mix thoroughly and brief-spin:

| Component | Volume |
| --- | --- |
| 5× KAPA HiFi Buffer | 12 × N μL |
| 10 mM dNTP Mix | 1.8 × N μL |
| KAPA HiFi HS Polymerase | 1.2 × N μL |
| 10 μM Illumina P5 Primer | 3 × N μL |
| 10 μM Illumina P7 Primer | 3 × N μL |
| Nuclease-free Water | 27 × N μL |

40. Aliquot 40 μL of the re-amplification premix per sample into new PCR tubes/strips. Add 10 μL of the pre-hybridization library from Step 37. Mix thoroughly, brief-spin, and run: (Heat Lid: 105°C, Volume: 50 μL)

| Temperature | Time | Cycles |
| --- | --- | --- |
| 95 °C | 3 min | 1 |
| 98 °C | 20 s | as needed |
| 60 °C | 30 s | |
| 72 °C | 1 min | |
| 72 °C | 3 min | 1 |
| 10 °C | Hold | — |

41–42. Equilibrate AMPure XP Beads to room temperature. Add 60 μL beads to the PCR products from Step 40, mix, and incubate at room temperature for 5 min. Repeat Steps 30–38 until the library concentration reaches ≥ 60 ng/μL.

**[Checkpoint 3: Electrophoresis & qPCR]**

**1. Analyze the library fragment distribution using an Agilent 2100/4150/4200 Bioanalyzer, Qseq400, or agarose gel electrophoresis. Based on prior experience, the major VSP library fragments range from 200 to 400 bp. Note that some degree of adapter contamination may be observed due to multiple rounds of amplification; this is acceptable provided adapters constitute a minor proportion of the library.**

**2. Take 1 μL of library solution, dilute 1,000-fold with nuclease-free water, and quantify norovirus GII by qPCR. A detectable norovirus GII signal with a Ct value < 25–26 confirms that the target viral sequences have been successfully incorporated into the library and are ready for hybridization capture.**

### Part IV: Hybridization Capture

1. In a new PCR strip tube, add the following per sample: 12.5 μL NHB2, 2.5 μL EHB2, and 2.5 μL VSP Oligos.

2. For qualified libraries (≥ 60 ng/μL) from Part III, dilute as follows:

| Condition | Action |
| --- | --- |
| 60 ≤ concentration ≤ 80 ng/μL | No dilution required |
| Concentration > 80 ng/μL | Dilute to 80 ng/μL with RSB |

3. Add 7.5 μL of the diluted library from Step 2 to each reaction from Step 1. Mix thoroughly, close the lids firmly (press 3 times to ensure a tight seal), brief-spin, and run: (Heat Lid: 105°C, Volume: 25 μL)

| Temperature | Time | Cycles |
| --- | --- | --- |
| 94 °C | 1 min | 1 |
| 92 °C | 2 min | 1 |
| 90 °C | 2 min | 1 |
| 88 °C | 2 min | 1 |
| 86 °C | 2 min | 1 |
| 84 °C | 2 min | 1 |
| 82 °C | 2 min | 1 |
| 80 °C | 2 min | 1 |
| 78 °C | 2 min | 1 |
| 76 °C | 2 min | 1 |
| 74 °C | 2 min | 1 |
| 72 °C | 2 min | 1 |
| 70 °C | 2 min | 1 |
| 68 °C | 2 min | 1 |
| 66 °C | 2 min | 1 |
| 64 °C | 2 min | 1 |
| 62 °C | 2 min | 1 |
| 60 °C | 2 min | 1 |
| 58 °C | 3 h | 1 |
| 58 °C | Hold | — |

**[Safe Stopping Point: The hybridization duration at 58 °C may be adjusted between 3–24 h. Probe–target binding is largely stable after 3 h. Overnight hybridization is recommended but should not exceed 12 h, as prolonged incubation may lead to evaporation and reduced hybridization efficiency.]**

**Note:** Multiplexed hybridization of multiple libraries is possible but not recommended, as viral loads vary significantly across wastewater samples and may lead to uneven data distribution or loss of information. If pooling two libraries, add 3.75 μL of each indexed library per reaction; if pooling three, add 2.5 μL of each.

4. Pre-aliquot 55 μL EEW solution per sample (× 4 washes) into strip tubes. Keep the aliquoted EEW at 62 °C in a thermal cycler, metal bath, or similar heating device.

**Note:** If no heating device other than the thermal cycler is available, the EEW tubes may be placed directly in the 58 °C thermal cycler.

5. Pre-warm a desktop heating pad to 55–65 °C. Place tube racks and magnetic stands on the heating pad.

6. Remove the hybridization strip tubes from the thermal cycler, brief-spin, and place on a tube rack. Add 62.5 μL SMB3 and gently pipette-mix to resuspend the beads. Brief-spin and return to the 58 °C thermal cycler.

7. After 5 min, open the thermal cycler and tube lids. Pipette-mix gently several times to prevent streptavidin bead aggregation. Repeat this 5-min resuspension cycle at least 3 times.

8. Remove the strip tubes, brief-spin, and place on the magnetic stand. After complete bead separation, rapidly aspirate all supernatant. Remove the tubes from the stand and quickly add 50 μL of the pre-warmed (62 °C) EEW solution. Resuspend beads immediately.

**Note:** Replace strip tube lids after each wash to prevent residual non-target library from the lid.

**Note:** For Steps 9–11 and 13: if at least two single-module thermal cyclers or one dual-module thermal cycler are available, follow Options a; otherwise, follow Options b.

**9a. [Option 1: two thermal cyclers or dual-module cycler]** Brief-spin the strip tubes from Step 8, quickly place in the 62 °C thermal cycler for 5 min. Open lids, pipette-mix, close lids, brief-spin, then transfer to the 58 °C thermal cycler for 5 min. Remove, brief-spin, place on the magnetic stand, aspirate all supernatant, and add 50 μL of pre-warmed EEW. Resuspend beads immediately.

**9b. [Option 2: single thermal cycler]** Brief-spin the strip tubes, place in the 58 °C thermal cycler for 5 min. Open lids, pipette-mix, close lids, brief-spin, return to 58 °C for 5 min. Remove, brief-spin, place on the magnetic stand, aspirate all supernatant, and add 50 μL of pre-warmed EEW. Resuspend beads immediately.

**10a. [Option 1: two thermal cyclers or dual-module cycler]** Brief-spin the strip tubes from Step 9, quickly place in the 62 °C thermal cycler for 5 min. Open lids, pipette-mix, close lids, brief-spin, then transfer to the 58 °C thermal cycler for 5 min. Remove, brief-spin, place on the magnetic stand, aspirate all supernatant, and add 50 μL of pre-warmed EEW. Resuspend beads immediately.

**10b. [Option 2: single thermal cycler]** Brief-spin the strip tubes, place in the 58 °C thermal cycler for 5 min. Open lids, pipette-mix, close lids, brief-spin, return to 58 °C for 5 min. Remove, brief-spin, place on the magnetic stand, aspirate all supernatant, and add 50 μL of pre-warmed EEW. Resuspend beads immediately.

**11a. [Option 1: two thermal cyclers or dual-module cycler]** Brief-spin the strip tubes from Step 10, quickly place in the 62 °C thermal cycler for 5 min. Open lids, pipette-mix, close lids, brief-spin, then transfer to the 58 °C thermal cycler for 5 min. Remove, brief-spin, place on the magnetic stand, aspirate all supernatant, and add 50 μL of pre-warmed EEW. Resuspend beads immediately.

**11b. [Option 2: single thermal cycler]** Brief-spin the strip tubes, place in the 58 °C thermal cycler for 5 min. Open lids, pipette-mix, close lids, brief-spin, return to 58 °C for 5 min. Remove, brief-spin, place on the magnetic stand, aspirate all supernatant, and add 50 μL of pre-warmed EEW. Resuspend beads immediately.

12. Transfer the entire hybridization mixture from Step 11a/11b to a new strip tube using a multichannel pipette.

**13a. [Option 1]** Brief-spin the new strip tubes, place in the 62 °C thermal cycler for 5 min, then pipette-mix. Brief-spin and transfer to the 58 °C thermal cycler for 5 min.

**13b. [Option 2]** Brief-spin the new strip tubes, place in the 58 °C thermal cycler for 5 min, then pipette-mix. Brief-spin and return to 58 °C for 5 min.

14. In a 1.5 mL nuclease-free centrifuge tube, prepare the elution buffer per hybridization reaction. Mix thoroughly and brief-spin:

| Component | Volume |
| --- | --- |
| EE1 | 28.5 × N μL |
| HP3 | 1.5 × N μL |

15. Remove the strip tubes from Step 13a/13b, brief-spin, and place on the magnetic stand. After complete bead separation, aspirate all supernatant. Turn off all heating pads. With the tubes still on the magnetic stand, use a 20 μL tip to remove any residual supernatant.

**Note:** EEW is not ethanol. Do not air-dry the beads, as this may reduce elution efficiency.

16. Remove the tubes from the magnetic stand. Add 23 μL elution buffer to each well, mix thoroughly, and let stand at room temperature for 5 min. Place on the magnetic stand and allow complete bead separation.

17. In a new strip tube, aliquot 4 μL ET2 per sample. Transfer 21 μL of eluate from Step 16, mix thoroughly, and brief-spin.

18. Add 20 μL EPM and 5 μL PPC to each well. Mix thoroughly, brief-spin, and run: (Heat Lid: 105°C, Volume: 50 μL)

| Temperature | Time | Cycles |
| --- | --- | --- |
| 98 °C | 30 s | 1 |
| 98 °C | 10 s | 18 |
| 60 °C | 30 s | |
| 72 °C | 30 s | |
| 72 °C | 3 min | 1 |
| 10 °C | Hold | — |

19. Equilibrate AMPure XP Beads to room temperature. Use a separate bottle from those used previously.

20. Brief-spin the PCR tubes/strips from Step 18, place on a tube rack, and add 60 μL AMPure XP Beads per sample. Mix thoroughly, brief-spin, and incubate at room temperature for 5 min.

**Note:** A 1.2× bead ratio is recommended for the same reasons stated in Step 29.

21–26. Perform bead separation, two 80% ethanol washes, residual ethanol removal, and air-drying as described in Steps 30–35.

27. Remove the tubes from the magnetic stand, add 15 μL RSB, resuspend thoroughly, and run: (Heat Lid: 70°C, Volume: 50 μL)

| Temperature | Time | Cycles |
| --- | --- | --- |
| 65 °C | 10 min | 1 |
| 4 °C | Hold | — |

28. Brief-spin, place on the magnetic stand, and after complete bead separation, transfer all supernatant to new tubes. The resulting solution is the final post-hybridization library, ready for quality control and sequencing.

29. Take 1 μL of the post-hybridization library and quantify using the Qubit HS DNA Assay. A concentration ≥ 4 ng/μL is generally sufficient for sequencing. Confirm by qPCR or capillary electrophoresis. If < 4 ng/μL, perform additional amplification (6–8 cycles) as described in Part III, Steps 39–42. Failure to achieve ≥ 4 ng/μL after re-amplification indicates a likely experimental failure.

**[Safe Stopping Point: The final library may be stored at 4 °C for 1 week or at −20 °C for 1 month.]**

**[Checkpoint 4: Electrophoresis & qPCR]**

**1. Analyze the library fragment distribution using an Agilent Bioanalyzer or agarose gel electrophoresis. The major VSP library fragments are expected at 200–400 bp. In cases where target fragment abundance is too low for effective hybridization, adapter dimers (120–180 bp) may be amplified due to residual Universal Blocker. If both dimers and library are present, sequencing may proceed. If only dimers are observed, the experiment has failed.**

**2. Take 1 μL of library solution, dilute 1,000-fold with nuclease-free water, and quantify norovirus GII by qPCR. A detectable norovirus GII signal with a Ct value < 18 confirms successful hybridization enrichment of the target viral sequences.**
